# Genome Sequencing and Functional Validation Resolve Detection and Interpretation Gaps in Undiagnosed Ectodermal Dysplasia

**DOI:** 10.64898/2026.12.10.26370074

**Authors:** Chloe Munderloh, Moez Dawood, Raymond Belanger Deloge, Christopher M. Grochowski, Ming Zhu, Adam English, Shaghayegh T. Beheshti, Nikhita Gogate, Sravya V. Bhamidipati, Ryan J. German, Haowei Du, Minal Jamsandekar, Yidan Li, Jawid Fatih, Xiuping Liu, Divya Kalra, Heer Mehta, Yifan Wu, Marie-Claude Gingras, Mihoko Leon, Riccardo Sangermano, Yilei Fu, Shalini N. Jhangiani, Shannon Dugan-Perez, Kinga M. Bujakowska, Eric Venner, Fritz J. Sedlazeck, Donna M. Muzny, Daniel G. Calame, James R. Lupski, Richard A. Gibbs, Richard A. Lewis, Jennifer E. Posey

## Abstract

Ectodermal dysplasias (EDs) are monogenic congenital disorders characterized by abnormal development of at least two ectodermal derivatives, including hair, teeth, nails, and certain glands. We evaluated the diagnostic yield of comprehensive sequencing paired with functional validation in a broadly ascertained, undiagnosed ED cohort. We recruited 48 families (70 affected individuals) with ED phenotypes extending beyond the classical hypohidrotic ectodermal dysplasia (HED) triad. DNA from families underwent exome sequencing, short- and/or long-read genome sequencing, and structured phenotyping. Candidate splice-altering variants were tested with a minigene splicing assay, and all variants were evaluated with ACMG/AMP and ClinGen standards. Twenty-nine of 48 families (60%) received a definitive diagnosis (Solved); three additional Probably Solved families increased yield to 67% (32/48). *WNT10A* (34%) and *TSPEAR* (22%) were the most frequently implicated genes; *EDA* accounted for only 6% of diagnoses versus the 58-88% reported in classically ascertained HED cohorts, reflecting recruitment of families unresolved by standard testing. Sixteen percent (5/32) of diagnoses would likely have been missed by standard testing: three involved variants not reliably detected by exome-based methods (deep intronic, pseudogene-homologous, or small structural variants), and two were detectable but required functional evidence to be classified as diagnostic, including an *EDA* variant with a subthreshold SpliceAI score. Findings included a *TSPEAR* multi-exon deletion and a postzygotic mosaic *DLX3* variant. Genomic sequencing paired with functional validation extends diagnostic yield in ED beyond standard testing, particularly for underrepresented variant classes and genes. These findings support a phenotype-guided, tiered testing strategy and expanded panel content.

## Introduction

Ectodermal dysplasias (EDs) are a clinically and genetically heterogeneous group of congenital disorders characterized by abnormal development of two or more ectoderm-derived structures, including hair, teeth, nails and certain glands. The molecular bases have now been clarified for 49 distinct EDs, classified by their underlying gene, affected molecular pathway, and phenotypic features^1–3^. The most common form of ED is hypohidrotic ectodermal dysplasia (HED), characterized by the classic triad of hypohidrosis, hypodontia, and hypotrichosis^4^; however, other EDs are phenotypically broader than this triad, with individual subtypes affecting additional ectodermal and non-ectodermal organ systems to varying degrees^3,5^. Following a more stringent molecular classification of ED, a 2024 Danish nationwide cohort study estimated the prevalence at birth of all EDs combined at 14.5 per 100,000, roughly one-fifth the prevalence of earlier, frequently cited estimates that predated this rigorous definition, with X-linked HED, the most common single subtype, at 2.8 per 100,000^6^. A subsequent, US-based study with multicenter electronic health records reported a similar prevalence of 2.99 per 100,000 for HED in general, supporting the generalizability of these estimates beyond the Danish population^7^.

The genetic landscape of ED is heterogeneous. HED itself arises primarily from variants disrupting ectodysplasin-A/Nf-kB signaling, principally through *EDA* [MIM: 300451], *EDAR* [MIM: 604095], and *EDARADD* [MIM: 606603]. Together with *WNT10A* [MIM: 606268], these four genes account for 63-90% of individuals with HED, with diagnostic yield varying by population^4,8–10^. *TSPEAR* [MIM: 612920] has emerged more recently as an additional, substantive contributor to ED and tooth agenesis phenotypes, with or without hypohidrosis, and is now recognized as one of the more common causes of autosomal recessive ED^11^. Many of these genes act within the same signaling pathway and produce overlapping phenotypes^3^, including tooth agenesis and sparse hair, such that variants in different genes are clinically indistinguishable without molecular testing. Inheritance patterns further complicate this picture, spanning X-linked, autosomal dominant, and autosomal recessive modes, at times for different variants within the same gene, as for *EDAR*^12^ and *EDARADD*^13,14^. Beyond these core genes, the list of genes implicated in ED continues to expand. A 2022 update to the molecular classification of ED added 15 newly recognized disease entities^3^, and genes such as *KDF1* [MIM: 616758] have emerged as increasingly recognized contributors to ED phenotypes^15,16^.

Reported diagnostic yields for cohorts ascertained specifically for classical HED and tested against a small presumed set of genes are consistently high: 92% in a French cohort^4^, 70.8% in a Spanish cohort^8^, and 70.1% in a Russian cohort^9^ (all *EDA*, *EDAR*, *EDARADD*, *WNT10A*), 81.5% in a German cohort (*EDA*, *EDAR*, *EDARADD*, *TRAF6* [MIM: 602355], *EDA2R* [MIM: 300276])^17^, and 60-63% in Egyptian^18^, Mexican^19^, and Turkish^10^ cohorts (restricted to *EDA*, *EDAR*, and *EDARADD* alone). However, even these high yields may not fully reflect true detection performance within the four core genes. Most of these cohorts relied on Sanger sequencing or exon-focused panels, with limited or no capacity to detect deep intronic or non-canonical splice variants, raising the concern that some individuals classified as unsolved even in classically ascertained HED cohorts reflect variant classes escaping detection within known ED genes, rather than genetic heterogeneity beyond them. Compounding this uncertainty, essentially all available diagnostic yield data pertain specifically to HED; diagnostic yield for other, less common ED subtypes and syndromic presentations affecting multiple organ systems remains far less characterized. Even with a more refined classification of ED and technological advances such as genome sequencing, the true extent of this molecular diagnostic gap remains poorly defined, both for the core, well-characterized genes (*EDA*, *EDAR*, *EDARADD*, *WNT10A*) and, even more so, for the rarer ED subtypes and syndromic presentations that remain far less characterized in the literature.

Comprehensive genome sequencing, paired with functional validation, is well positioned to address this gap. Short-read genome sequencing offers deep intronic coverage well beyond the capture window of exome sequencing or targeted panels, enabling detection of non-canonical splice variants that would otherwise go unidentified^20^, while long-read sequencing improves detection of structural variants and mapping accuracy in repetitive or structurally complex genomic regions^21^. Detection alone, however, does not establish a diagnosis. Many of the variants that these approaches uncover, particularly non-canonical splice variants, remain of uncertain functional consequence without additional evidence, and systematic functional validation plays a critical role in resolving variants that do not fit neatly into existing computational prediction or classification frameworks.

To address this diagnostic gap, we recruited a cohort of families in collaboration with the National Foundation for Ectodermal Dysplasias (NFED), applying phenotypic inclusion criteria broader than classical HED, and performed integrated exome sequencing, short-read genome sequencing, and/or long-read genome sequencing, followed by targeted functional splicing assays for intronic variant candidates across our cohort of previously undiagnosed families. This study had three aims: (1) to characterize the phenotypic spectrum of a large, broadly ascertained ED cohort with Human Phenotype Ontology (HPO)-based phenotyping; (2) to determine diagnostic yield by multi-modal sequencing and to establish the proportion of diagnoses attributable to variant classes not captured by standard clinical testing; and (3) to apply functional assays to resolve variants of uncertain significance. We found that the diagnostic gap in ED arises from three separable sources: variants that standard assays fail to detect, variants that are detected but cannot be interpreted as diagnostic without additional evidence, and genes absent from commercial ED panels at the time of testing.

## Subjects and Methods

### Research participants

This study was conducted with approval from the Baylor College of Medicine (BCM) Institutional Review Board. Written informed consent was obtained from all participants or their parents or guardians, with assent from minors where appropriate, under BCM protocol H-29697. The sample identifiers used in this manuscript are internal research identifiers assigned by the study team. They are not clinical identifiers, are not known to participants or anyone outside the research group and cannot be used to identify study subjects. Families were identified for inclusion from the membership of the National Foundation for Ectodermal Dysplasias (NFED). Eligible families included at least one affected individual with congenital abnormalities in two or more ectodermal derivatives (hair, nails, teeth, or glands) and no molecular diagnosis at the time of enrollment, either because prior genetic testing was non-diagnostic or because no prior testing had been performed. Additional eligibility requirements included, where possible, availability of the proband’s parent(s) for enrollment and sampling (parental samples were unavailable for an adopted proband, Family 3), accessible medical record data, and willingness to provide at least a three-generation family history. Sequencing modality was determined primarily by funding availability and access to sequencing technology at the time of enrollment, rather than a fixed protocol; families enrolled earlier predominantly underwent exome sequencing, while short-read and long-read genome sequencing became available for later-enrolled families. Additional modalities were applied to families as funding allowed, irrespective of prior results.

Pedigrees from participating families are shown in Figure S1. Phenotypic data were collected with a standardized template (Figure S2). Features were ascertained via a phenotype survey in which participants or caregivers confirmed all applicable items; items that were not endorsed were recorded as not endorsed rather than as confirmed absent. An experienced genetic counselor manually extracted Human Phenotype Ontology (HPO) terms from the surveys.

### Exome and Genome Sequencing

All genomic DNA was extracted from whole blood samples with the QIAmp DNA blood kit (QIAGEN, 51104) and the manufacturer’s protocol. Sample sex and identity were confirmed prior to sequencing with a 96-SNP genotyping assay (Fluidigm SNPtrace). Biological relationships in families with *de novo* variants were confirmed using Somalier v0.3.5^22^, which estimates pairwise relatedness from genotypes at a curated set of ∼17,000 common, polymorphic sites extracted from sequence alignments. The Human Genome Sequencing Center (HGSC) at Baylor College of Medicine performed exome sequencing (Illumina NovaSeqX platform) under a custom HGSC-ClinExD 35.9-Mb capture design (Twist Biosciences, South San Francisco, CA, USA). Exomes achieved a mean target coverage of 94x (range 53-127x), with 99.3% (range 98.2-99.7%) of target bases covered at ≥20x. Reads were aligned to the GRCh38 reference with the mercury pipeline^23^, and variants were called with xAtlas^24^ and annotated as described previously^25^.

The HGSC also performed short- and long-read genome sequencing. For short-read sequencing, PCR-free libraries were prepared (KAPA Hyper Prep, Roche) and sequenced on the Illumina NovaSeq X platform to generate 150-bp paired-end reads. Reads were mapped to the GRCh38 reference by BWA-MEM^26^, and variants were called with xAtlas^24^ as part of the HGSC’s HgV analysis pipeline. Short-read genomes achieved a mean coverage of 36x (range 30-66x), with a mean of 98.8% (range 98.3-99.4%) and 95.6% (range 89.5-98.4%) of genome bases covered at ≥10x and ≥20x, respectively, and a mean insert size of 388 bp (range 283-454 bp).

Long-read sequencing was performed on the Pacific Biosciences platform for 14 families, and 5 of these families were additionally sequenced on the Oxford Nanopore Technologies (ONT) platform. For PacBio HiFi sequencing, DNA quality was assessed with the Qubit dsDNA quantification broad range assay (Thermo Fisher Scientific) and Agilent Femto Pulse. One library per sample was constructed starting with 7.5 μg of genomic DNA. Covaris g-tubes (Covaris 520079) was used for shearing DNA. Following bead purification with 1xSMRTbell cleanup beads, the size of the sheared DNA was determined on the Femto Pulse. Small fragments were eliminated using size selection on the PippinHT instrument (Sage Science) using either the 6-10 kb or 15-20 kb High-Pass definition where the minimum size selection varied based on the average size of the sheared sample. Loading and elution of samples from the PippinHT cassette were performed following the manufacturer’s instructions. Size selected samples were cleaned up using 1x PacBio SMRTbell Cleanup Beads and eluted in 47 μL of PacBio Elution Buffer. This was used as input into the PacBio SMRTbell® prep kit 3.0 (PN: 102-182-700) and final libraries were constructed following the manufacturer’s instructions. Libraries were barcoded with the SMRTbell barcoded adapter index plate 96A (PN: 102-009-200). Final libraries were quantified with the Qubit dsDNA HS (High Sensitivity) Assay Kit, and their size was determined by the Agilent Femto Pulse. One SMRT Cell was loaded per library on the PacBio Revio instrument, targeting 30x coverage per sample. PacBio sequencing yielded a mean of 89 Gb of HiFi reads per sample (range 57-109 Gb), with a mean read-length N50 of 16.2 kb (range 11.4-19.3 kb) and a mean coverage of 30x (range 19-37x); a mean of 97.7% and 85.2% of the genome was covered at ≥10x and ≥20x, respectively.

For ONT sequencing, DNA quality was assessed with the Qubit dsDNA quantification broad range assay (Thermo Fisher Scientific) and the Agilent Femto Pulse. One library per sample was constructed starting with 4 μg of genomic DNA. Covaris g-tubes (Covaris 520079) were used for shearing DNA. Following bead purification with AMPure XP beads (Beckman Coulter), the sheared DNA was size-selected on the PippinHT instrument (Sage Science) using the 6-10 kb High-Pass definition with a minimum size-selection threshold of 10 kb. For DNA of inferior starting quality, this threshold was reduced to 8 or 6 kb. Loading and elution of samples from the PippinHT cassette were performed following manufacturer instructions. The eluted samples were then bead purified with AMPure XP beads (Beckman Coulter) and resuspended in 50 μL nuclease free water. The average insert size was determined by analyzing the eluate (1 μL) on the Agilent 2100 Bioanalyzer with the ONT SQK-LSK114 library preparation kit following the manufacturer’s instructions. Using the Oxford Nanopore Technologies PromethION instrument, each library was sequenced on one R10.4.1 flowcell at 400 bases/s with 5 kHz sampling under MinKNOW v24.06.14. Base calling, base modification detection, and methylation calling was performed with Dorado version 7.4.13+54ebb08e0^27^ using the super-accuracy (SUP) model. ONT sequencing yielded a mean of 108 Gb per sample (range 91-126 Gb), with a mean read-length N50 of 19.0 kb (range 15.3-21.2 kb), a mean read quality of Q19.1 (range Q18.6-Q19.8), and a mean coverage of 35x (range 30-42x); a mean of 98.3% of the genome was covered at ≥10x.

### Data Processing and Analysis

Long-read data were processed by PRINCESS^28^ v2.0, a workflow used for long read sequence analysis, and reads were aligned to GRCh38 and phased variant calls were generated for structural variants (SVs) and single-nucleotide variants (SNVs). Briefly, PRINCESS will start by aligning reads using the appropriate parameters based on the type of sequencing technology with Minimap2^29^ v2.24, followed by calling SVs with Sniffles^30^ v2.0.5, and will identify SNVs and InDels with Clair3^31^ v0.1.11. For PacBio, the unaligned HiFi reads bam is first demultiplexed with PacBio’s lima v2.12.0 and then aligned to GRCh38 with PacBio’s pbmm2 v1.16.0, which contains Minimap2 v2.26. PacBio HiFi data was processed with the read-option set to CCS (--ReadType ccs). For SVs from both sequencing platforms, variants were filtered based on read support to require a maximum of ∼25k SVs per sample. Across all sequencing platforms, estimated sample contamination was ≤0.25% and concordance with SNPtrace genotypes was ≥98.4% for every sample.

Exome and genome data were analyzed for rare, putatively damaging single nucleotide variants (SNVs), insertions and deletions (InDels), and copy number variants (CNVs) under both autosomal and X-linked inheritance models. Variants with minor allele frequency <0.1% in the Genome Aggregation Database (gnomAD)^32^ and our internal database were prioritized. Variant pathogenicity was assessed with *in silico* prediction tools relevant to variant type, including Combined Annotation Dependent Depletion (CADD)^33^, AlphaMissense^34^, SpliceAI^35^, and REVEL^36^. For PP3/BP4, a single predictor was pre-specified for each variant type and applied at ClinGen-calibrated thresholds: AlphaMissense for missense variants^37^ and SpliceAI for splice-altering variants, with PP3 applied at a SpliceAI score of at least 0.2^38^. Pangolin^39^, PromoterAI^40^, GeneHancer^41^, NCER^42^, LINSIGHT^43^, PhyloP^44^ (hg38; phyloP100way), REVEL, and CADD scores are reported for reference only (Table S1). Given the known contribution of common hypomorphic *WNT10A* alleles to ectodermal dysplasia phenotypes^45^, we separately screened all cohort samples for two recurrent, previously reported *WNT10A* variants, NM_025216.3:c.321C>A p.(Cys107Ter) and c.682T>A p.(Phe228Ile). Both exceed the 0.1% frequency threshold in gnomAD v4.1 (total frequency: 0.141% and 2.08%, respectively) and would therefore be excluded by our standard filtering pipeline. The screen was performed as a cohort-wide genotype query at these two positions in the Codified platform (Codified Genomics), without additional filtering or annotation, and can be reproduced with any variant query tool applied to cohort VCFs. CNV analysis in short-read genome data was performed with VizCNV^46^. Structural variants identified from long-read genome data were annotated by AnnotSV^47^ and filtered to retain calls overlapping known OMIM disease genes, with priority given to variants in genes previously associated with ectodermal dysplasia. Candidate SVs were visualized in Integrative Genomics Viewer (IGV)^48^ to manually inspect breakpoints. For each candidate, population allele frequency, AnnotSV pathogenicity ranking, and ACMG class were recorded to support variant interpretation^49^. Target regions of prioritized variants were PCR-amplified and Sanger sequenced for confirmation (primers and conditions as Table S2).

### Variant Classification and Status Definitions

Variants were classified according to the American College of Medical Genetics and Genomics (ACMG) and the Association for Molecular Pathology (AMP) guidelines^50^ and ClinGen’s Criteria-Specific Recommendations^51^ for interpretation of sequence variants. Pathogenic, Likely Pathogenic, and Variant of Uncertain Significance (VUS) were assigned based on available evidence including population frequency, computational predictions, functional data, and segregation where available. Evidence was converted to points under the Bayesian framework^52^, with thresholds of 10 or more points for Pathogenic, 6 to 9 for Likely Pathogenic, and 0 to 5 for VUS. PM3 followed ClinGen SVI recommendations with a *trans* observation contributing points only when the partner variant reached P/LP without PM3 derived from the same family. PS2 was applied only when both biological parents were tested and relationships were confirmed, otherwise, PM6 was applied. For an apparent postzygotic variant with reduced allele fraction confirmed by ddPCR (Family 31), *de novo* origin was inferred from the allele fraction and scored as PM6. Minigene evidence of aberrant splicing was applied as PS3_Moderate.

Families were classified ‘Solved’ if a Pathogenic or Likely Pathogenic (P/LP) variant was identified in a gene with established disease association, and the associated phenotype was a clear match to the proband’s primary clinical features. Families were classified ‘Probably Solved’ if they met Solve criteria except for one imperfect element, such as a biallelic genotype in which one variant was classified P/LP and the second was a VUS in *trans* rather than both variants reaching P/LP classification. Point scores for each variant are given in Table S1. Families were classified as ‘Partially Solved’ if a single P/LP variant was identified in a gene associated with recessive or X-linked inheritance, specifically a heterozygous female carrier of an X-linked variant, or a heterozygous carrier of a variant in a gene associated with autosomal recessive inheritance, with a phenotype more severe than typical for carriers and no second candidate variant identified, despite genome sequencing. This designation reflects a plausible partial explanation without a full resolution, potentially attributable to unassessed modifiers such as X-inactivation skewing (for X-linked candidate genes) or incomplete penetrance/dosage effects of monoallelic variation (recessive genes). Families with a candidate variant that had insufficient evidence to support pathogenicity and/or insufficient gene-disease validity were classified as ‘Unsolved with a Candidate.’ Families in which no candidate variant was identified were classified as ‘Unsolved.’

Variants were considered “previously reported” if they had been described in a peer-reviewed publication indexed in PubMed, submitted to ClinVar, and/or present in the Genomenon-curated NFED variant database, as of July 24, 2026; variants meeting none of these criteria were classified as not previously reported.

### Statistical Analysis

Diagnostic yield was compared between families with and without prior genetic testing. Families were considered previously tested if any family member had undergone clinical genetic testing (single-gene, gene panel, exome sequencing, chromosome analysis, and/or microarray) before enrollment (Table S1). Two outcomes were assessed at the family level: Solved, and Solved or Probably Solved, each compared against all remaining families (Partially Solved, Unsolved with a Candidate, Unsolved). Proportions were compared with two-sided Fisher’s exact tests, and conditional maximum likelihood odds ratios with exact 95% confidence intervals were calculated. Statistical significance was set at p<0.05. Analyses were performed in Python (v3.13.13) using SciPy (v.1.18.1).

### Minigene Splicing Assay

All rare intronic variants in genes consistent with the proband’s phenotype that segregated with disease and had any predicted splicing effect (SpliceAI delta score >0) were evaluated, regardless of whether they met conventional prediction thresholds. The predicted splice-altering variants were evaluated with a split-GFP minigene splicing assay, in which the N- and C-terminal portions of *GFP* are separated by *SMN1* introns 7 and 8 (NM_000344)^53^. Reference and variant gene fragments containing 500-1,000 bp of test sequence flanked by 30-bp vector homology arms were synthesized (Twist Bioscience) and cloned into the construct with Gibson Assembly Master Mix (New England Biolabs). Sanger-verified constructs were transfected into HEK293 cells (Lipofectamine 3000, Thermo Fisher Scientific), and total RNA was extracted 48 hours post-transfection (RNeasy Mini Kit, Qiagen). cDNA was synthesized with random hexamer primers (SuperScript IV, Thermo Fisher Scientific), and minigene transcripts were amplified with split-GFP-specific primers (F: 5’-CACACTGGTGACAACATTTACATAC-3’, R: 5’-GAAATCGTGCTGTTTCATGTGATC-3’) and resolved on a 2% agarose gel. No-reverse-transcriptase reactions were included to exclude amplification from residual plasmid DNA. PCR products were column-purified (DNA Clean & Concentrator-5, Zymo Research), and Sanger sequenced. When multiple bands were present, each was gel-extracted and sequenced independently.

### Droplet digital PCR quantification

We quantified the mosaic level of *DLX3* (NM_005220.3):c.545C>T p.(Ser182Phe) (chr17:49,991,836 G>A, GRCh38) with a competitive TaqMan hydrolysis-probe assay on the QX200 Droplet Digital PCR (ddPCR) System (Bio-Rad), as previously described^54–57^. We used a custom ddPCR Mutation Detection Assay (Bio-Rad; Unique Assay ID dHsaMDS977965569), in which a FAM-labeled probe detects the variant allele and a HEX-labeled probe detects the reference allele. Reactions were assembled according to the manufacturer’s protocol for ddPCR Mutation Detection Assays and the Rare Mutation Detection Best Practices Guide. Each 20 µl reaction contained 10 µl of 2x ddPCR Supermix for Probes (No dUTP) (Bio-Rad), 1 µl of the 20x primer/probe mix (final concentrations 900 nM of each primer and 250 nM of each probe), 50 ng of genomic DNA, and nuclease-free water. Droplets were generated with the QX200 Droplet Generator and amplified on a C1000 Touch thermal cycler (Bio-Rad) at a ramp rate of 2 °C/s: 95 °C for 10 min; 40 cycles of 94 °C for 30 s and 59 °C for 1 min; then 98 °C for 10 min and a hold at 12 °C. DNA (BCM17831-1/BAB14735) was run in triplicate, two unrelated normal control samples were each run in duplicate, and a no-template control (NTC) was included.

Droplets were read on the QX200 Droplet Reader and analyzed in QuantaSoft (v1.7.4; Bio-Rad). Droplet amplitudes were also exported and re-analyzed with custom Python scripts. Only droplets passing QuantaSoft quality filters were analyzed. Fractional abundance was calculated as mutant copies ÷ (mutant + wild-type copies)^54^.

## Results

### Cohort Description

Our cohort includes 70 affected individuals from 48 families: 30 male and 40 female. Mean ages were 7.6 years for children and 38.3 years for adults. Of the 70 individuals represented in Table S1, 63 self-identified as White, 4 as another race or ethnicity or more than one, and 3 did not report. Approximately half the families (22/48) had prior genetic testing in at least one family member, including single-gene, gene panel testing, exome sequencing, chromosome analysis, and/or microarray; the remaining families had no prior genetic testing (Table S1). Considering each family’s most comprehensive sequencing modality performed as part of this study: 7 families underwent exome sequencing, 27 underwent short-read genome sequencing, and 14 underwent long-read genome sequencing (Table S1). Many families received more than one modality over the course of the study. Family structures included 33 simplex families, 9 multi-generational families with more than one affected individual, and 6 sibships (families with multiple affected siblings with unaffected parents) (Figure S1).

### Phenotypic Characterization

We collected phenotype data for each family using a phenotype survey (Figure S2). Of the 70 affected individuals, 65 reported phenotype information, with an average of 21.8 HPO terms per individual. For the probands who met Solved or Probably Solved criteria, 30 reported phenotype information. Dental anomalies were the most consistently reported finding (28/30 probands), predominantly conical teeth with hypodontia (23/30) and microdontia (17/30). All but one individual with variants in *WNT10A* reported microdontia. Hair abnormalities were reported in 25/30 probands, most often sparse (15/30), fine (14/30), or brittle (13/30) hair; sparse eyelashes/eyebrows were noted by 14/30. Most probands reported hypohidrosis with heat intolerance (14/30), four reported hypohidrosis alone, two reported heat intolerance alone, and one individual reported hyperhidrosis. Nail findings were reported in 21/30 probands, most often thin (12/30) or concave (8/30) nails. Atopic features were reported in 15/30 probands, most commonly eczema (9/30), allergic rhinitis (5/30), and asthma (4/30). Many probands reported at least one phenotype outside of the classic hair, glands, teeth, and nail defects of ED. Phenotypic data for probands with a molecular diagnosis are summarized as Table 1; phenotype information for all affected individuals, including additional non-classical features, is provided as Table S1.

### Diagnostic Yield

Applying the GREGoR Consortium solve status criteria^58^, 29 of 48 families (60%) were classified as Solved. Three additional families were classified as Probably Solved, raising the combined Solved/Probably Solved yield to 67% (32/48). Each Probably Solved family involved a P/LP variant *in trans* with a VUS. Diagnostic yield did not differ significantly between families with and without prior genetic testing: 12/22 (55%) previously tested families were Solved and 14/22 (64%) were Solved or Probably Solved, compared with 17/26 (65%) and 18/26 (69%) of families without prior testing (Solved: OR 0.64, 95% CI 0.17-2.37, p = 0.56; Solved or Probably Solved: OR 0.78, 95% CI 0.20-3.07, p = 0.76; two-sided Fisher’s exact test), although the comparison was underpowered to detect modest differences. One family (Family 5) was classified as untested at enrollment; clinical panel testing obtained independently after enrollment identified the same homozygous *WNT10A* p.(Cys107Ter) genotype, concordant with the research finding. *WNT10A* and *TSPEAR* were the most frequently implicated genes, accounting for 34% (11/32) and 22% (7/32) of resolved families, respectively; *EDAR* accounted for 16% (5/32), and *EDA* and *TP63* each accounted for 6% (2/32) (Table 1, Figure 1). The remaining resolved families each involved a distinct gene: *GJB6* [MIM: 604418], *MAP3K20* [MIM: 609479], *KDF1*, *DLX3* [MIM: 600525], and *IKBKG* [MIM: 300248]. Two families were classified as Partially Solved, and 14 remained Unsolved with a Candidate (3 families) or Unsolved (11 families) (Table S1).

**Figure 1.**
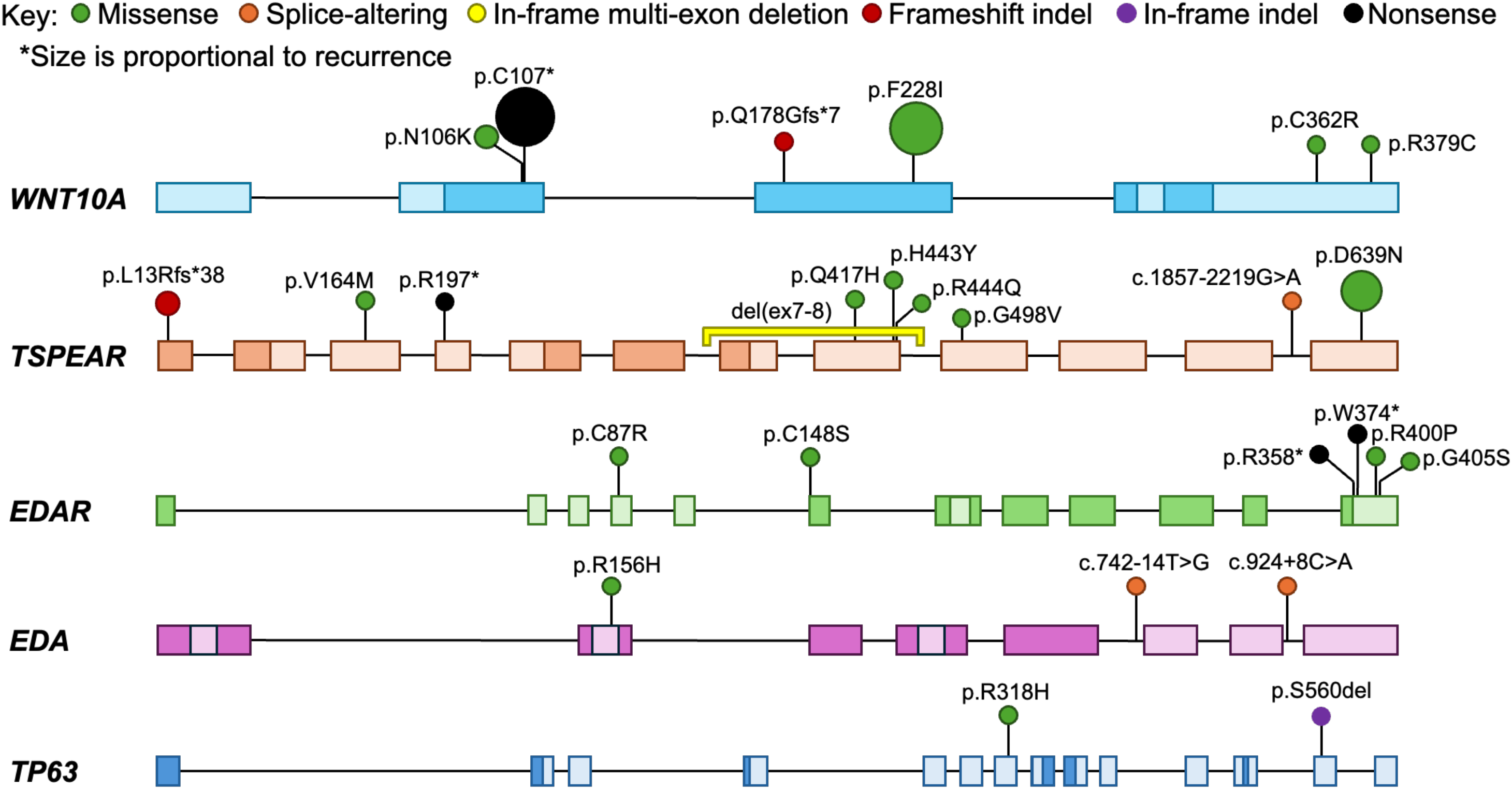
Distribution of variants identified across genes recurrently implicated in this cohort. Gene structure and variant location are shown for the five genes with putatively damaging variants identified in more than one family: *WNT10A*, *TSPEAR*, *EDAR*, *EDA*, and *TP63.* Boxes represent exons (exon 1 leftmost); lighter shading denotes annotated protein domains (*WNT10A*: signal peptide, linker, and C-terminal domains; *TSPEAR*: laminin G-like and EAR repeat domains; *EDAR*: ligand-binding, transmembrane, and death domains; *EDA*: transmembrane, furin cleavage, collagen-like, and TNF homology domains; *TP63*: transactivation, DNA-binding, oligomerization, and sterile alpha motif domains). Genes are not shown to scale relative to one another. Lollipop color indicates variant type (missense, splice-altering, in-frame multi-exon deletion, frameshift indel, in-frame indel, or nonsense), and lollipop size is proportional to the number of families in which each variant was identified. Protein changes are shown in one-letter amino acid code and represent predicted consequences; * denotes a stop codon. Variants from the Partially Solved families (*EDA* p.R156H, Family 33; *WNT10A* p.F228I, Family 34) are included. Most variants in *WNT10A*, *EDAR*, and *EDA*, were previously reported, whereas half of the *TSPEAR* variants (4/10) were not previously described. Created in BioRender. Posey, J. (2026) https://BioRender.com/xpdnkg6.

Across the three canonical HED genes, we identified 3 *EDA* variants (all previously reported), 6 *EDAR* variants (5 reported, 1 not previously reported), and 6 *WNT10A* variants (all previously reported), with recurrent diagnostic alleles *WNT10A* NM_025216.3:c.321C>A p.(Cys107Ter) and c.682T>A p.(Phe228Ile) identified independently in multiple unrelated families (Figure 1). Both alleles exceed the 0.1% population frequency threshold used for variant prioritization, and 10 of the 11 *WNT10A* diagnoses involved at least one such allele, including seven families in which both causal alleles would have been excluded. These diagnoses were identified only through the targeted screen of these two variants (see Methods). *TP63* [MIM: 603273], although not a canonical HED gene, contributed 2 variants (1 reported, 1 not previously reported) across two families (Figure 1). We identified 10 distinct variants in *TSPEAR* across 7 families (6 reported, 4 not previously reported), including the recurrent NM_144991.3:c.1915G>A p.(Asp639Asn) variant, a known non-Finnish European founder allele^11^, which contributed to diagnoses in 4 of 7 families with *TSPEAR*-associated ED, and a 2.4 kb deletion spanning exons 7-8 (Family 17), to our knowledge the first multi-exon deletion allele reported in *TSPEAR*-associated ED (detailed further below; Figure 1).

### Notable Diagnoses

The remaining resolved families had variants in non-HED ectodermal dysplasia genes: *GJB6*, *MAP3K20*, *KDF1*, *DLX3*, and *IKBKG* (Table 1). The *GJB6* variant NM_001110219.3:c.31G>A p.(Gly11Arg) (Family 28), associated with Clouston Syndrome [MIM: 129500], was consistent with prior reports^59,60^. The heterozygous *de novo MAP3K20* variant NM_016653.3:c.850_851+1del p.(Arg284del) (Family 29) was identified independently in this cohort. The same individual was concurrently enrolled in a separate research study, and has since been reported as P1 in the initial description of heterozygous *MAP3K20* variants in ectodermal dysplasia with craniosynostosis^61^.

We identified a *KDF1* variant, NM_152365.3:c.795C>A p.(Asp265Glu), associated with ectodermal dysplasia 12, hypohidrotic hair/tooth/nail type (ECTD12, [MIM: 617337]), in Family 30 (clinical features in Table 1; Table S1). This *de novo* variant is absent from gnomAD v4.1.0 and is predicted to be damaging by AlphaMissense (0.965) and CADD v1.7 (22.5). It falls within a 75 bp region of the *KDF1* central domain in which missense variants are associated with ectodermal dysplasia phenotypes^15,16^, consistent with the ED-spectrum presentation observed in this participant.

In Family 31, we found a *DLX3* variant, NM_005220.3:c.545C>T p.(Ser182Phe), previously reported in tricho-dento-osseous syndrome (TDO, [MIM: 190320])^62^. Unlike the previously reported family, in which affected individuals had sparse, colorless lanugo-type hair uniformly present from birth, our proband was born with hair and later developed a mosaic pattern of fine, lighter, affected hair admixed with coarser, darker, unaffected hair; with similar patchy involvement in facial hair and vitiligo-like skin changes. He did not report the increased craniofacial bone density described in the original family (extended phenotype in Table 1; Table S1). The mosaic pattern, together with a variant allele fraction of 26% (8/31 reads) in whole blood genome data, suggested somatic mosaicism. Droplet digital PCR confirmed a reduced variant allele fraction of 30.3% (pooled across triplicate reactions; range 29.2-31.1%), consistent with sequencing and Sanger estimates and well below the ∼50% expected for a constitutional heterozygous variant (Figure 2). The variant was absent in the mother and both siblings (Figure S1, Family 31), and the mosaic allele fraction indicates post-zygotic origin. Somatic mosaicism has not, to our knowledge, been described previously for this condition.

**Figure 2.**
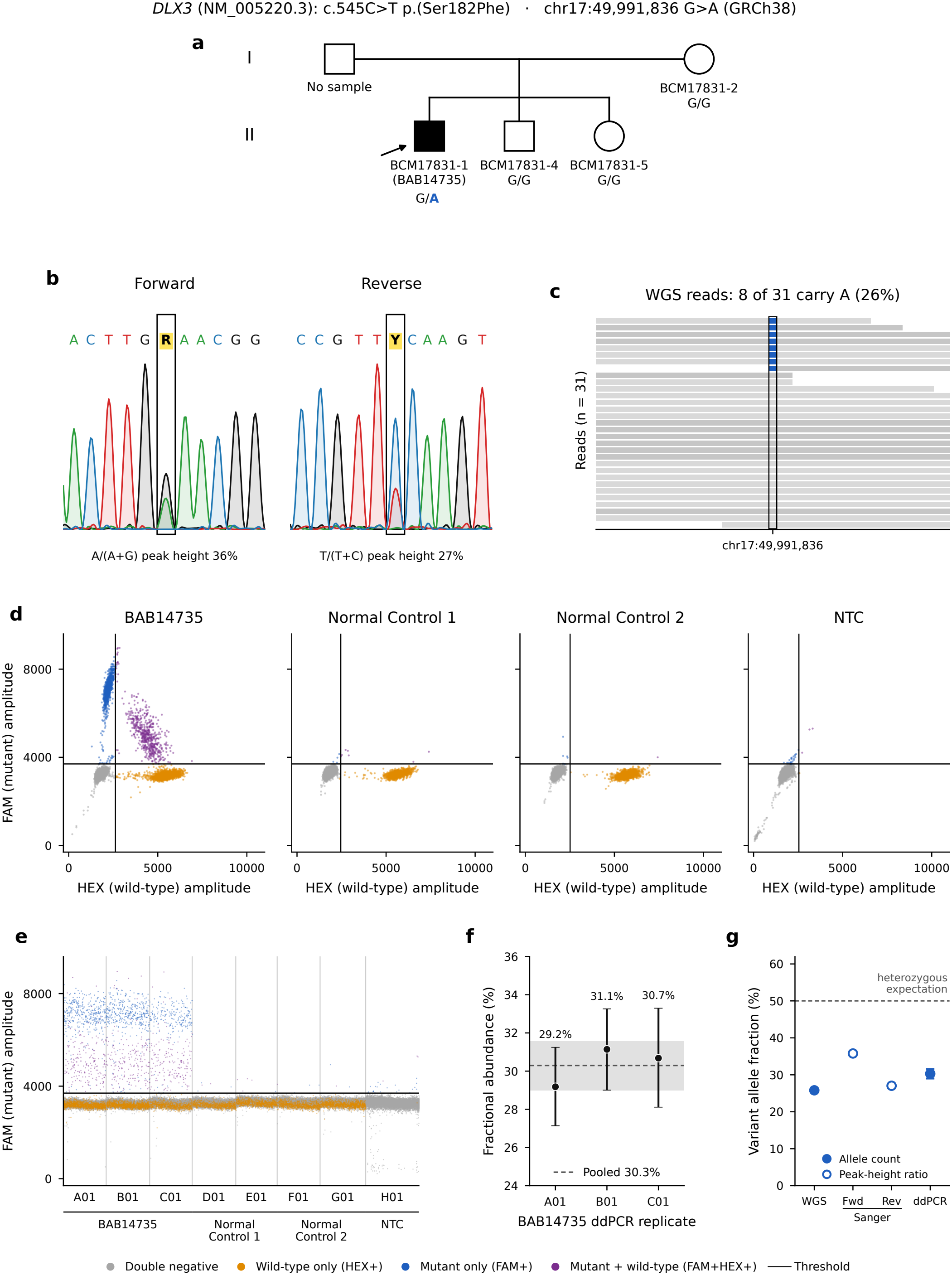
Evidence of mosaicism for *DLX3* c.545C>T in Family 31. (a) Pedigree. BCM17831-1 (BAB14735) is the affected proband and carries G/A at chr17:49991836 (GRCh38), which corresponds to *DLX3* c.545C>T on the minus strand. The mother (BCM17831-2) and both siblings (BCM17831-4, BCM17831-5) are G/G. No sample was available from the father. **(b)** Sanger sequencing of BCM17831-1 across the variant (boxed). The forward read shows an A peak under G, called R (IUPAC code for A or G). The reverse read shows a T peak under C, called Y (IUPAC code for C or T). The alternate peak heights are estimated at ∼36% (forward) and ∼27% (reverse) of the combined peak height at the site. **(c)** Whole-genome sequencing reads (Illumina NovaSeq X) covering the variant in BCM17831-1, one row per unique DNA fragment. Blue marks the A allele; gray is the reference. Eight of 31 fragments carry the variant, a fraction of 25.8%. **(d)** Two-dimensional droplet digital PCR (QX200) amplitude plots, with replicate wells pooled for BCM17831-1 (A01–C01), two unrelated normal controls (Normal Control 1, D01/E01; Normal Control 2, F01/G01) and a no-template control (NTC, H01). Each point is one droplet, plotted by its HEX (wild-type probe) and FAM (mutant probe) fluorescence. The FAM threshold (3,700) and the HEX threshold divide the droplets into four populations. Double-negative droplets (gray, lower left) contain no amplifiable target. Wild-type-only droplets (orange, lower right) contain only the reference allele. Mutant-only droplets (blue, upper left) contain only the c.545C>T allele. Double-positive droplets (purple, upper right) contain both a mutant and a wild-type template; their FAM and HEX signals are lower than in single-positive droplets, consistent with the two probes competing within one droplet. Distinct mutant-only and double-positive clusters appear only in BCM17831-1. **(e)** One-dimensional FAM (mutant probe) amplitudes of every accepted droplet, shown in acquisition order and grouped by well and sample; the horizontal line marks the FAM threshold. Mutant-positive droplets form a distinct high-amplitude band in all three BCM17831-1 replicate wells (A01–C01). This band contains both the mutant-only droplets. No such band is present in either normal control (D01–G01) or the NTC (H01). In those wells all droplets sit in the negative band below the threshold. **(f)** ddPCR mutant fractional abundance in each BCM17831-1 replicate well, calculated as mutant ÷ (mutant + wild-type) Poisson-corrected copies. The dashed line and gray band show the pooled estimate, 30.3%. **(g)** Variant allele fraction by method. Filled points are estimates from allele counts: WGS fragments, and ddPCR droplets. Open points are uncalibrated Sanger peak-height ratios. The WGS interval is given in (c). The dashed line marks the 50% expected for a heterozygous variant.

**Figure 3.**
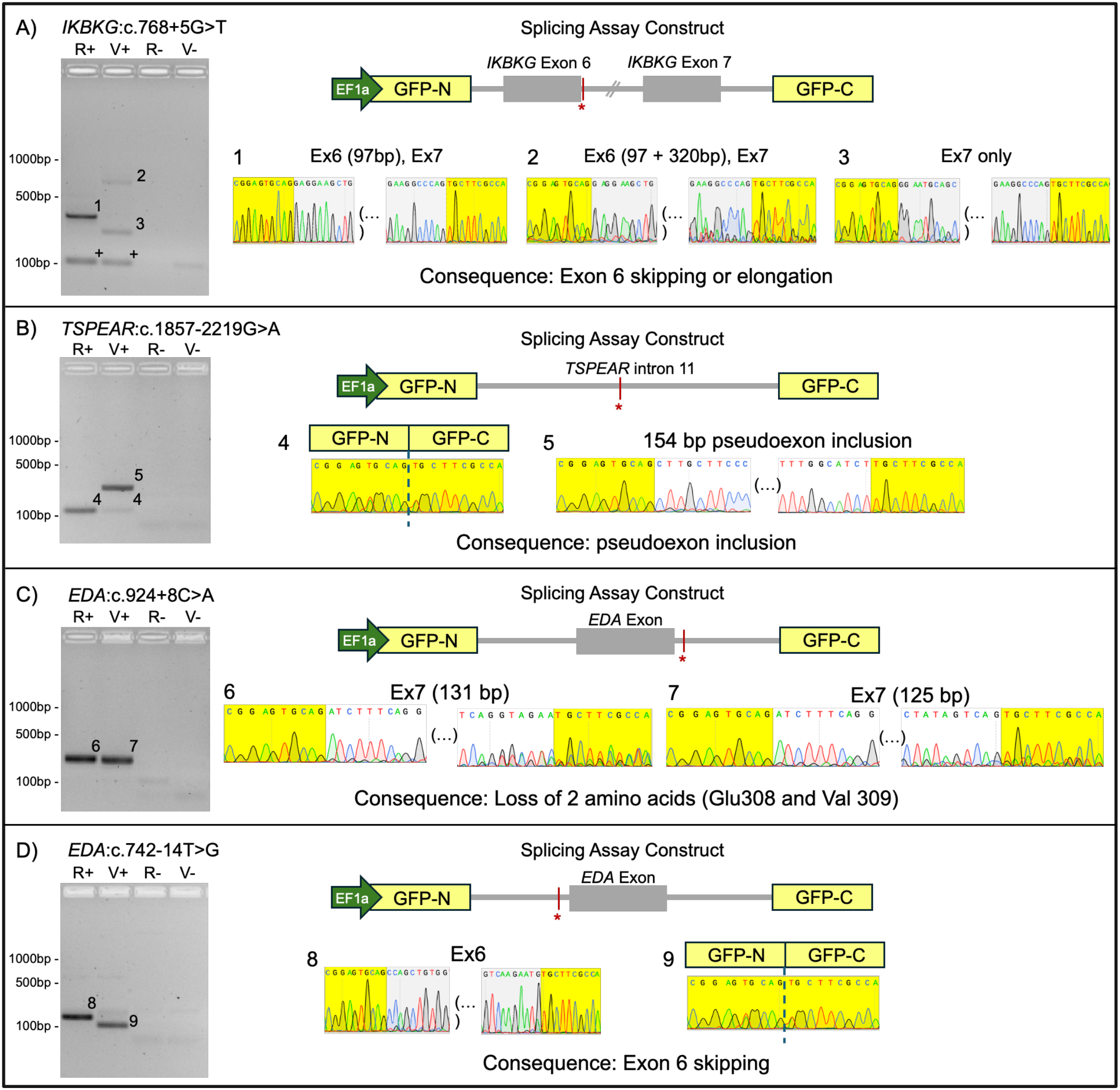
Minigene splicing assays confirm aberrant splicing for four intronic variants. For each variant, a schematic of the minigene splicing construct is shown (top), with the EF1a promoter driving a split-GFP reporter (GFP-N, GFP-C) flanking the variant-containing exon(s) and/or intron; the red asterisk marks the variant position. Gel electrophoresis of RT-PCR products (left) compares reference (R) and variant (V) constructs, with no-reverse-transcriptase controls (R-, V-) confirming amplification from RNA rather than residual plasmid DNA. Numbered bands were gel-extracted and Sanger sequenced (chromatograms shown), with known amplified GFP sequence (yellow) spanning the aberrant splice junction. Created in BioRender. Posey, J. (2026) https://BioRender.com/gbytzmv. (A) *IKBKG*:c.768+5G>T produces two aberrant transcripts: a transcript with a 320-bp intronic elongation of exon 6 (band 2) and a transcript skipping exon 6 (band 3), with no normally spliced product (band 1) detected in the variant lane; both aberrant products introduce a premature stop codon predicted to trigger nonsense-mediated decay (NMD). A minor product lacking both *IKBKG* exons (+), corresponding to the GFP-N-GFP-C junction shown in panel B (band 4), is present at similar intensity in reference and variant lanes and reflects background splicing of the construct. The construct spanned exons 6-7 only and cannot capture multi-exon skipping events reported for the same-position substitution c.768+5G>A. (B) *TSPEAR*:c.1857-2219G>A activates a cryptic splice donor, resulting in inclusion of a 154 bp pseudoexon (band 5) containing a premature stop codon predicted to trigger NMD, compared to normal splicing in the reference construct (band 4). (C) *EDA*:c.924+8C>A results in use of an alternative donor splice site 6 bp upstream of the canonical site, producing an exon 7 transcript shortened by 6 bp (band 7) relative to the reference (band 6), resulting in in-frame loss of two amino acids (Glu308, Val 309). (D) *EDA*:c.742-14T>G disrupts the canonical intron 5 acceptor site, resulting in skipping of exon 6 (band 9) compared to normal splicing in the reference construct (band 8), causing a frameshift and premature stop codon predicted to trigger NMD.

Finally, we identified a non-canonical splice site variant in *IKBKG* (NM_001099857.5:c.768+5G>T) in Family 32, a multiplex family consisting of an affected mother and her monozygotic twin daughters (Table 1; Table S1). All three heterozygous female carriers reported conical teeth with hypodontia and breast/nipple hypoplasia; fine scalp hair was reported by the mother and hypohidrosis with heat intolerance by the proband. Two also had retinal findings, one of whom had complex migraines with an associated vascular abnormality on brain MRI. Retinal vascular and central nervous system abnormalities are well described in Incontinentia Pigmenti (IP [MIM: 308300]) more broadly. However, this constellation has not been reported among three previously described kindreds, where carriers of a variant at this same nucleotide position (NM_001099857.5:c.768+5G>A) reported phenotypes ranging from isolated dental anomalies to IP and inflammatory skin disease, without ophthalmic or central nervous system involvement^63–65^. Whether this reflects a genuine association with this specific allele or simply the limited number of previously reported carriers is unclear. The maternal grandfather was reported to have phenotypes consistent with ectodermal dysplasia, though he was unavailable for molecular testing. If he carried the variant, his survival to adulthood as a hemizygous male would suggest a hypomorphic allele, in contrast to the typically severe presentation of hemizygous males with X-linked anhidrotic ectodermal dysplasia with immunodeficiency 1 (EDAID1 [MIM: 300291]). None of the three carriers reported the staged skin findings characteristic of IP, although one reported mild localized pigmented patches. This variant lies in a region of high homology with *IKBKG* pseudogene *IKBKGP1*, notoriously difficult to map by short-read sequencing^66,67^, and was prioritized through long-read sequencing. Variant confirmation used a nested PCR design: an outer forward-reverse primer pair, positioned outside the region of homology with *IKBKGP1*, was used to amplify *IKBKG* specifically. A nested, variant-specific primer pair was then used to Sanger sequence the variant within the *IKBKG*-specific amplicon (Table S2). Functional characterization supporting its pathogenicity is discussed below.

### Partially Solved Families

Two families were classified as “Partially Solved” under GREGoR Consortium criteria. One involved a female proband (Family 33) harboring the known Pathogenic *EDA* variant NM_001399.5:c.467G>A p.(Arg156His) (phenotype in Table 1; Table S1). A similarly severe phenotype, including dental agenesis and hair and nail abnormalities, has been reported in another female heterozygous carrier of this variant^68^. X-chromosome inactivation (XCI) studies were not pursued in this proband, as multiple cohorts have found no correlation between XCI skewing in blood and phenotypic severity in female *EDA* carriers, an association likely limited by negligible *EDA* expression in blood^8,9,69^. We lacked access to a more biologically relevant tissue (e.g., skin or hair follicle). No second candidate was found despite short-read genome sequencing.

The second family involved a male proband (Family 34) with oligodontia (10 missing permanent teeth) harboring a single *WNT10A* variant, NM_025216.3:c.682T>A p.(Phe228Ile). This phenotype is more severe than typically reported for heterozygous carriers of this variant, among whom tooth agenesis, when occurring, is usually limited to one to six missing teeth^70^, with mean missing tooth counts of 6.8 reported across heterozygous *WNT10A* carriers more broadly^71^. The number of missing teeth in our proband more closely resembles that reported for individuals with biallelic *WNT10A* variants (mean 11.1)^71^. Again, no second candidate variant was identified despite short-read genome sequencing.

### Diagnostic Contribution of Splice-Altering and Structural Variants

Five diagnoses in this cohort depended on variants that standard testing would likely have missed or left unresolved, through two distinct mechanisms. Three were detection-limited: the variant lay far outside exome capture (*TSPEAR* NM_144991.3:c.1857-2219G>A), was a 2.4 kb intragenic deletion below the resolution of most exome- and panel-based CNV calling (*TSPEAR* exon 7-8 deletion) or lay in a region of pseudogene homology poorly resolved by short reads (*IKBKG* NM_001099857.5:c.768+5G>T). Two were interpretation-limited: *EDA* NM_001399.5:c.924+8C>A and c.742-14T>G lie within or at the edge of standard capture and flanking analysis windows but would not have been classified as diagnostic without functional evidence. Five candidate splice-altering variants were evaluated by minigene assay; four produced aberrant splicing (Figure 3) and one (Family 39) showed no detectable effect.

#### IKBKG

In Family 32 (clinical features described above), we identified a heterozygous *IKBKG* NM_001099857.5:c.768+5G>T variant. The same nucleotide position has been reported previously as Pathogenic with a different substitution, NM_001099857.5:c.768+5G>A, in three independent kindreds in which hemizygous males presented with EDAID1^63–65^. *In silico* splice prediction tools returned nearly identical scores for both substitutions (c.768+5G>A: SpliceAI donor loss 0.98, Pangolin splice loss 0.85; c.768+5G>T: SpliceAI donor loss 0.98; Pangolin splice loss 0.86). A minigene splicing assay of c.768+5G>T confirmed a splicing defect, producing two aberrant transcripts, one with exon 6 skipping and one with a 320-bp intronic elongation, both introducing premature stop codons predicted to trigger NMD (Figure 3A). Because our construct spanned only exons 6-7, it cannot capture the multi-exon skipping reported c.768+5G>A in fibroblast RNA from an affected individual^65^ (see Discussion); the minigene result was therefore reported as supporting data but not scored. The variant was classified as Likely Pathogenic based on segregation, absence from population databases, *in silico* prediction, and the established pathogenicity of c.768+5G>A at the same position (Table S1).

#### TSPEAR

In Family 12, we identified a deep intronic *TSPEAR* variant, NM_144991.3:c.1857-2219G>A, in intron 11. SpliceAI and Pangolin predicted activation of a cryptic splice donor (SpliceAI 0.27, Pangolin 0.17), and minigene splicing assay confirmed inclusion of a 154 bp pseudoexon containing a premature stop codon predicted to trigger NMD (Figure 3B). Lying nearly 2.2 kb from the nearest canonical splice site, this variant falls well outside the region captured by exome sequencing. RNA-based evidence from the minigene assay, combined with parental testing confirming NM_144991.3:c.38del was paternally inherited and c.1857-2219G>A was maternally inherited, establishing the variants *in trans* (Figure S1, Family 12), resulted in variant classification as Likely Pathogenic, rendering this family Solved.

#### EDA (isoform-specific)

In Family 24, we identified *a de* novo hemizygous *EDA* variant, NM_001399.5:c.924+8C>A, in intron 7. SpliceAI and Pangolin both predicted use of an alternative donor splice site, though below conventional thresholds (SpliceAI 0.17, Pangolin 0.17), and a minigene splicing assay confirmed use of a donor site 6 bp upstream of the canonical splice site, producing an in-frame deletion of two codons, p.(Glu308_Val309del) (Figure 3C). Glu308 and Val309 are the two residues that distinguish EDA-A1 from the alternatively spliced isoform EDA-A2 and determine receptor specificity: EDA-A1 binds EDAR, whereas EDA-A2 binds XEDAR^72^. Because residues 307-309 form a Val-Glu-Val motif, the variant transcript encodes a protein identical in sequence to EDA-A2. The variant is therefore predicted to shift *EDA* splicing from the EDA-A1 to the EDA-A2 isoform, eliminating the EDAR ligand, consistent with the proband’s X-linked HED phenotype.

#### EDA (non-canonical splice site)

In Family 25, we identified an *EDA* variant, NM_001399.5:c.742-14T>G, in intron 5. SpliceAI and Pangolin predicted disruption of the canonical acceptor site (SpliceAI 0.44, Pangolin 0.52), and minigene splicing assay confirmed skipping of exon 6 (Figure 3D). Loss of this 52 bp exon results in a frameshift and premature stop codon, and the resulting transcript is predicted to undergo NMD. This variant is reported in ClinVar by an independent submitter as *de novo* in a male with HED, consistent with the phenotype expected from a loss-of-function allele.

#### TSPEAR structural variant

A 2.4 kb deletion spanning exons 7-8 of *TSPEAR* (Family 17; NM_144991.3:c.923-220_1336+274del; chr21:44525379-44527738, GRCh38) was also diagnostic in this cohort. Long-read sequencing resolved both breakpoints within introns 6 and 8, which were confirmed by Sanger sequencing, leaving the flanking exon 6 donor and exon 9 acceptor splice sites intact. Splicing of exon 6 to exon 9 is therefore predicted to result in a net loss of 138 of 669 residues (20.6%), including part of the highly conserved EAR repeat domain^73^. Under the ACMG/ClinGen Copy Number Variant (CNV) framework, intragenic deletions (Category 2E) are scored according to the ClinGen SVI PVS1 decision tree^74^, in which an in-frame deletion qualifies for PVS1_Strong only if it disrupts a region critical to protein function or removes more than 10% of the protein. Both deleted exons are included in the MANE Select transcript, pLoF variants within them are rare in gnomAD v4.1 with no homozygotes observed, and multiple truncating variants within these exons are classified as Pathogenic or Likely Pathogenic in ClinVar. Because the deletion removes more than 10% of the protein, it meets criteria for PVS1_Strong (+0.45 points).

Under the ACMG/AMP and ClinGen technical standards for constitutional CNVs^49^, this yields a variant-level classification of VUS (Class 3), which reflects the deletion in isolation and does not incorporate family-level evidence. Parental testing confirmed that the deletion was paternally inherited and NM_144991.3:c.1915G>A p.(Asp639Asn) was maternally inherited, establishing the variant *in trans* (Figure S1, Family 17). This family-level evidence is captured more appropriately by the GREGoR solve status framework, which classified the family as Probably Solved. The discrepancy arises because the CNV framework’s family-level evidence categories are structured around *de novo* occurrence or inheritance under a dominant model, in which inheritance from an unaffected carrier parent is scored as evidence against pathogenicity. This logic does not account for the heterozygous carrier status expected under a recessive model, and the deletion accordingly received a net score of 0 for this section despite segregating *in trans* with a Likely Pathogenic variant in two affected siblings.

Together, these five variants accounted for 16% (5/32) of diagnoses in the cohort that would likely have gone undetected or left unresolved by standard exome-based testing, either because of detection limitations (3/32) or interpretation limitations (2/32). The *IKBKG* and two *EDA* variants resolved their respective families outright, while the two *TSPEAR* variants contributed to diagnoses through *trans* configuration with a P/LP partner variant.

## Discussion

### Diagnostic Yield in Context

Diagnostic gaps in ED arise at two levels, through incomplete representation of relevant disease genes in clinical testing and through limited detection or interpretation of certain variant types within known genes. Families can therefore remain undiagnosed because the causal gene was never tested, because a variant in a tested gene was not detected, or because a detected variant could not be classified as diagnostic. By combining exome, short-read, and long-read genome sequencing with functional validation in undiagnosed families, our study captures both levels and allows each to be examined separately.

In this cohort of 48 families, this approach achieved a diagnostic yield of 60% (29/48 Solved), rising to 67% (32/48) with the inclusion of Probably Solved families, with an additional 10% receiving partial or candidate-level resolution. Five of 32 Solved or Probably Solved families (16%) were resolved through variants that standard testing would likely have missed or left unresolved, and these fell into two distinct categories of the variant-level gap. Three represented detection gaps, including a deep intronic variant outside exome capture, a two-exon deletion below the resolution of most exome-based CNV calling, and a variant in a pseudogene-homologous region poorly resolved by short reads. The remaining two represented interpretation gaps, in which *EDA* variants lying within or near standard capture windows could be classified as diagnostic only with functional evidence. This was most striking for *EDA*:c.924+8C>A, whose SpliceAI score of 0.17 fell below the 0.2 threshold recommended by ClinGen SVI for splicing-based PP3 application^38^. Because we tested all segregating candidates with any predicted splicing effect rather than only those exceeding conventional thresholds, we identified a pathogenic variant that score-based filtering alone would have excluded. The two categories call for different remedies. Detection gaps are addressed by genome and long-read sequencing, whereas interpretation gaps require functional or segregation-based evidence regardless of sequencing platform. The *TSPEAR* deletion shows that the two can overlap, since it was detected by genome sequencing yet remains a VUS at the variant level, with family-level resolution driven by segregation. Together, these findings show that extending variant detection into regions incompletely covered by standard clinical approaches is necessary but not sufficient for diagnosis, because many newly detected variants require functional or segregation-based evidence before they can be classified as diagnostic.

Diagnostic yield in this cohort should be interpreted alongside how it was ascertained. Phenotypic inclusion criteria extended beyond classical HED to capture a broader range of ectodermal and syndromic presentations, and enrollment was restricted to families without a molecular diagnosis. Cohorts restricted to the classical HED phenotypic triad are enriched for small, well-annotated causal gene sets and should be expected to report higher yields on that basis alone. In a 2024 Korean ED cohort, exome sequencing with virtual panel analysis of eight well-characterized ED genes yielded a diagnosis of 57% (13/23) of individuals, rising to 74% (17/23) with broader analysis of approximately 5,000 OMIM genes, a 17-percentage-point gain attributable to expanded exome analysis^75^. In our study, exome and genome sequencing identified a definitive (Solved) molecular diagnosis in 60% of families (29/48). Restricting to variants detectable by exome sequencing, yield would have been 56% (27/48); this rose to 58% with the addition of a family solved by a deep intronic variant detectable only by genome sequencing (Family 12), and to the final 60% with the inclusion of a family solved by long-read sequencing (Family 32). Our exome-equivalent and overall yields are somewhat lower than those reported in the Korean cohort. Although approximately half our families (22/48) had prior genetic testing, Solved rates did not differ significantly between families with and without prior testing (55% and 65%), suggesting that the gap in yield more likely reflects how the cohorts were recruited rather than enrichment for previously tested families. The Korean cohort ascertained through clinical diagnostic referral, where sequencing served as the initial diagnostic test, whereas ours was restricted to families without a molecular diagnosis. Beyond yield, the genes identified in our cohort also reflect this broader ascertainment strategy. Similar to prior ED cohort reports that used exome sequencing rather than panel-based testing^75,76^, we identified variants in genes associated with rarer ED subtypes, including *GJB6*, *MAP3K20*, *KDF1*, *DLX3*, and *IKBKG*.

Therefore, ascertainment strategy shapes not only overall diagnostic yield but also the apparent gene-level architecture of ED. Because most prior cohorts have been enriched for classical HED, rarer ED subtypes have seldom been specifically recruited for or studied as a group, and their true prevalence remains unknown. One finding illustrates this ascertainment effect directly: *EDA* accounted for only 6% (2/32) of resolved families in our cohort, markedly lower than the 58-88% reported across prior HED-focused cohorts (French 58%^4^, Italian 69%^77^, Spanish 73%^8^, Egyptian 85%^18^, Russian 85%^9^, and German 88%^17^). We attribute this disparity to our recruitment criteria: because *EDA* is the most common, best-characterized, and most routinely first-tested ED gene, families with *EDA*-attributable HED are disproportionately likely to receive a clinical diagnosis before ever reaching a research cohort restricted, as was ours, to previously undiagnosed families. Consistent with this, neither *EDA* diagnosis in our cohort occurred in a family previously tested for *EDA*. This selection effect likely also depletes our *EDAR* and *WNT10A* representation to a lesser degree since they are often included on the same panels. Conversely, this same ascertainment strategy may also drive the high representation of *TSPEAR* in our cohort, which accounted for 7/32 (22%) of resolved families. Because *TSPEAR* was not consistently included on standard clinical ED panels when this cohort was recruited, families with *TSPEAR*-attributable disease are less likely to receive a diagnosis through routine clinical testing and therefore more likely to remain in the undiagnosed pool from which research cohorts like ours are recruited. Accordingly, *TSPEAR* accounted for 5 of 14 diagnoses among families with prior genetic testing. These ascertainment effects should be considered when comparing gene-level yields across cohorts with different recruitment strategies.

### Clinical Testing Gaps and Implications for Testing Strategy

The diagnostic gaps identified in this cohort arose at three levels: genes absent from panels at the time of testing, variants sequenced but excluded or left uninterpreted during analysis, and variants not reliably detected by standard assays. Several diagnoses involved genes outside the scope of commercial ED panels, with direct implications for clinical practice. *MAP3K20* was absent from all commercial ED panels we reviewed, and *DLX3* and *IKBKG* were absent from at least one major commercial panel (Table S3). Depending on the panel ordered, the three families solved through variants in these genes may not have had the causal gene sequenced at all. *TSPEAR*, one of the more common causes of autosomal recessive ED^11^, was absent from the commercial ED panels completed by several families in this cohort before enrollment (Table S1), and it remains absent from at least one current commercial ED panel (Table S3). Because panel content and gene-disease knowledge evolve on different timelines than reanalysis practices, some *TSPEAR* diagnoses reported here as research findings would likely be identifiable on updated panels today, a caution against treating panel design as a static reference point when interpreting historical panel-negative results. Notably, 4/7 (57%) of families with *TSPEAR*-attributable ED in our cohort presented with a hypohidrotic phenotype overlapping the classical HED triad (Table 1), supporting the incorporation of *TSPEAR* into HED-focused panels.

Even when a disease gene is included on a panel, a variant may be sequenced but excluded during analysis. Intronic analysis in panel and exome testing is typically restricted to a fixed flanking window around each exon, commonly 10-20 bp depending on the vendor (Table S3). The *EDA*:c.742-14T>G variant identified here falls within this gray zone, inside some laboratories’ analysis windows but outside others. It was captured by exome sequencing in our cohort, but whether it would be reported, and classified as diagnostic, depends on where a given laboratory draws its analysis boundary and whether functional evidence is available. As genome sequencing increasingly replaces panel- and exome-based approaches, and as functional and family-level evidence accumulates for variants in historically unanalyzed intronic regions, diagnostic pipelines should extend variant analysis into this zone. Population frequency filtering can exclude variants in a similar way. Because the recurrent hypomorphic *WNT10A* alleles p.(Cys107Ter) and p.(Phe228Ile)^45^ exceed commonly used population frequency thresholds, the latter even the 1% cutoff often applied to recessive disease^78^, 10 of our 11 *WNT10A* diagnoses depended on a targeted screen of these alleles. Variant prioritization pipelines that rely on uniform frequency filters should treat established pathogenic variants as explicit exceptions^78,79^.

Small structural variants pose a different problem, one of detection rather than analysis. Validated detection of single- or few-exon copy number changes, such as the two-exon *TSPEAR* deletion identified here, ranges from single exons to three or more exons across the commercial panels we reviewed (Table S3), and small CNVs remain challenging to detect from exome data^80^. Taken together, these gaps in panel content, variant interpretation, and variant detection support a phenotype-guided, tiered testing strategy, consistent with prior calls for phenotype-informed test selection in ED^8,75^. Individuals presenting with the classical HED triad, for whom a small, well-characterized gene set accounts for most diagnoses, are reasonable candidates for panel- or exome-first testing, with escalation to genome sequencing after a negative result. In our cohort, 10 of the 16 families with exome data (63%) were Solved or Probably Solved by variants detectable by exome sequencing, including all seven families whose testing consisted of exome sequencing alone, indicating that exome sequencing can be sufficient as a first-tier test for a substantial portion of families. Individuals with broader or syndromic ED presentations, however, are disproportionately likely to carry diagnoses in genes not consistently represented on standard panels and may benefit from earlier consideration of genome sequencing, ideally with the capacity for downstream RNA-based functional follow-up.

### Multi-System Phenotypes Beyond the Classic ED Domains

As noted, the ascertainment of this cohort extended beyond classical HED. Consistent with that broader recruitment, most families reported at least one phenotype outside the classic hair, teeth, nail and gland domains, spanning renal/genitourinary, gastrointestinal, neurodevelopmental, and atopic triad findings (full data in Table 1; Table S1). Several of these findings merit brief comment. Renal and genitourinary phenotypes, a recently recognized but still under-characterized association in ED^81^, were reported in 12 affected individuals. These phenotypes included both congenital anomalies (ureterocele, vesicoureteral reflux, duplex kidney) and chronic medical conditions (urinary reflux, urinary incontinence, dysuria, recurrent urinary tract infections and/or kidney infections, hematuria, and pyelectasis). Because renal phenotype screening was not systematic across the cohort, true prevalence is likely underrepresented. Similarly, while not formally screened, 19 affected individuals reported gastrointestinal phenotypes, including chronic constipation and/or diarrhea, severe reflux or GERD, and colitis. In view of the lack of systematic screening, the true prevalence and clinical significance of gastrointestinal involvement in ED warrant further investigation, and clinician awareness of these potential associations may support earlier recognition and referral. Neurodevelopmental findings, including attention-deficit hyperactivity disorder (ADHD), speech and language delay, and gross motor delay were reported in 11 individuals. As in other cohort studies^77^, atopic triad manifestations were present in 62% (40/65) of affected individuals, where eczema was the most frequent (34/40), followed by allergic rhinitis (7/40), and asthma (6/40). Because this cohort was not uniformly phenotyped by a single cohesive medical team, and medical records varied by and within a family, these phenotypic findings should be interpreted as descriptive rather than conclusive. However, we consider these findings worth documenting to inform future, adequately powered characterization of the full spectrum of the ED phenotypes.

### Notable Variants

#### *IKBKG*:c.768+5G>T

The minigene assay for *IKBKG*:c.768+5G>T spanned exons 6-7 only, and a caveat is warranted when interpreting this result. The splice donor variant c.768+5G>A, at the same genomic position, has been shown by RT-PCR of fibroblast RNA from an affected individual to cause skipping of exons 4, 5, and 6 collectively^65^, rather than exon 6 alone. Because our construct did not include exons 4 and 5, it cannot capture a multi-exon skipping event even if a similar mechanism applies to our variant. The full transcript-level effect of our variant therefore remains uncertain despite a positive minigene result.

#### *EDA*:c.742-14T>G

This variant offers an informative comparison to a recently reported c.793+3A>C, described in an individual with HED and atopic dermatitis-like skin findings^82^. The two variants disrupt splicing from opposite ends of exon 6 (our variant at the 3’ acceptor site preceding the exon, the reported variant at the 5’ donor site following it) but converge on the same outcome, exon 6 skipping, in individuals with concordant phenotypes. Notably, the effect of c.793+3A>C was confirmed directly in RNA from an affected individual by long-amplicon sequencing RT-PCR sequencing (100% exon 6 skipping)^82^, whereas the effect of our variant is supported by minigene assay rather than transcript data from the family.

#### *DLX3*:c.545C>T

The proband in Family 31 carries a postzygotic mosaic *DLX3* variant, with a variant allele fraction of approximately 30% in blood confirmed by droplet digital PCR (ddPCR) (see Notable Diagnoses; Figure 2). This contrasts with the previously reported family, in which the same variant was inherited constitutionally and produced uniform disease across four generations with minimal intrafamilial variability^83^. Mosaicism provides a parsimonious explanation for our proband’s patchy hair involvement, with affected and unaffected hair intermixed, and may also account for his milder overall presentation, including the absence of craniofacial bone findings, if the variant is unevenly distributed across tissues. Because mosaicism was assessed in blood only, its extent in other tissues, including the germline, is unknown. This case also illustrates that a variant allele fraction appreciably below the ∼50% expected for a constitutional heterozygous variant warrants orthogonal quantification, particularly when read depth is modest. Here, 8 of 31 reads (26%) supported the variant in genome sequencing, an estimate too imprecise at this depth to distinguish mosaicism from sampling variation. Droplet digital PCR across more than 33,000 droplets refined the variant allele fraction to 30.3%^54–57^. Precise quantification supports a postzygotic origin, which has direct implications for recurrence-risk and family planning counseling.

## Unsolved Families

Among the 11 unsolved families in this cohort, a subset presented with ED features accompanied by additional findings outside the core ED phenotype (Families 38-48, Table S1), raising the possibilities of either an undescribed developmental disorder not yet linked to the ED phenotypic spectrum^3^ or dual molecular diagnoses. Several of these unsolved families point to specific avenues for future resolution. Family 39 has an intronic insertion (*EDA*:c.925-48_925-47insATCTCTTTC) that segregates with disease and was thought to potentially alter a branch site, but no aberrant splicing was detected in a minigene assay. The variant may have an effect not captured by the minigene assay, and RNA analysis from affected family members could help resolve its pathogenicity. Two families classified as Unsolved with Candidate harbor *EDA* regulatory variants, whose pathogenicity may be clarified by future functional analyses. Similarly, tissue-specific or mosaic disease-causing variants, as suspected in one individual with a phenotype consistent with somatic ED (Family 41), may be detectable only through affected-tissue sampling, which was not available for this study. Our long-read structural variant search strategy was also restricted to calls overlapping known OMIM disease genes. This approach may miss structural variants impacting regulatory regions or variants implicating genes not yet linked to a Mendelian phenotype and could contribute to why some of these families remain unresolved. Continued follow-up, reanalysis, expansion of the SV search beyond established disease genes, and further functional testing will likely resolve a subset of these remaining families.

## Limitations

The phenotype and demographic data presented in this report were collected primarily through self-reports rather than direct clinical examination, thus limiting precision for specific classifications throughout the cohort (*e*.*g*., reportedly absent sweating was self-reported rather than confirmed by formal thermoregulatory testing in some individuals). Similarly, because phenotypic data were collected with a fixed checklist rather than free-text or structured examination, some findings could not be resolved to the level of specificity required by current standard morphological terminology (*e*.*g*., nail abnormalities were captured as present/absent without further characterization of the specific finding). Recruitment occurred largely through a single advocacy organization, and the cohort’s self-reported race and ethnicity were not broadly representative (63/70 self-identified as White). These factors limit the generalizability of our diagnostic yield and phenotypic findings to more diverse or differently ascertained populations. Functional validation of the four splice-altering variants reported here relied on a heterologous minigene system rather than RNA from affected individuals. Minigene assays are a well-established method for assessing splicing impact but do not fully recapitulate the genomic and cellular context of the native transcript and can over- or underestimate the magnitude of a splicing defect relative to endogenous transcripts.

## Conclusion

Combining exome, short-read genome, and long-read genome sequencing with systematic functional validation meaningfully extends diagnostic yield in ectodermal dysplasia beyond standard panel- or exome-based testing, addressing both levels of the diagnostic gap. At the gene level, several diagnoses involved genes absent from at least one standard commercial ED panel, including *TSPEAR*, *DLX3*, *IKBKG*, and *MAP3K20*. At the variant level, five of 32 resolved families (16%) carried variants in known genes that conventional testing would likely have missed, either because they were not reliably detected (3/32) or because they were detected but could be classified as diagnostic only with functional evidence (2/32). These gaps are addressed respectively by updated panel content, genome and long-read sequencing, and functional validation. Because research cohorts restricted to undiagnosed families are shaped by the clinical testing that preceded them, their gene-level composition reflects gaps in prior testing as much as the underlying genetic architecture of disease, and genes enriched in such cohorts, such as *TSPEAR* here, may flag targets for updating clinical panels. Together, these findings support a phenotype-guided, tiered testing strategy, with genome sequencing and functional validation considered for individuals who remain unsolved after panel or exome testing and argue for expanded commercial panel content and detection.

## Declaration of generative AI and AI-assisted technologies in the writing process

During the preparation of this work, the authors used Claude (Anthropic) in order to improve language and readability. After using this tool, the authors reviewed and edited the content as needed and take full responsibility for the content of the published article.

## Data Availability

Variants identified in this study have been submitted to ClinVar, and accession numbers are listed in Table S1. Participants provided written informed consent for sharing of their genomic data in controlled-access databases; data have been deposited to AnVIL and/or dbGaP under accessions phs000711.v5.p1 and phs003047.v3.p2. Access may be granted to qualified researchers who meet the criteria for access to confidential human subject data, subject to approval by the appropriate Institutional Review Board and Data Access Committee at Baylor College of Medicine. All other data produced in the present work are contained in the manuscript and supplementary materials.

## Acknowledgments

We are deeply grateful to the National Foundation for Ectodermal Dysplasias and its Scientific Advisory Council for its review, approval, and financial support to initiate this research program for its membership. We thank the families for their voluntary participation in this research. We thank Matt Wood and Vaughan Woodzell for their support with the Codified platform, which enhanced a portion of these analyses. This study was completed with support from the Genomics Research to Elucidate the Genetics of Rare disease (GREGoR) Consortium under NIH/NHGRI grant U01HG011758, as well as support from the Caroline Wiess Law Award at Baylor College of Medicine and institutional support from Columbia University Irving Medical Center. Genome sequencing was facilitated by resources at the Human Genome Sequencing Center at Baylor College of Medicine. Minigene splicing assays were supported by the National Eye Institute [R01EY035717 (K.M.B.) and P30EY014104 (MEEI core support)]. C.M. was supported by The Cullen Foundation Award from Baylor College of Medicine and NIH NIDCR F31DE034597. R.A.G. is partially supported by the NIH Somatic Mosaicism across Human Tissue (SMaHT) grant 1UM1DA058229.

## Author Contributions

C.M., R.B.D., R.A.L., and J.E.P. conceived and designed the study. C.M. performed all data analyses and drafted the manuscript. J.E.P. supervised the study and provided conceptual guidance throughout. M.D., N.G., S.B., H.D., M.J., M.Z., Y.F., A.E., F.J.S., S.N.J., S.D.-P., D.M., D.G.C., and J.E.P. assisted with genome sequencing data generation, data management, and interpretation. C.M.G., S.V.B., Y.L., J.F., X.L., D.K., H.M., Y.W., and M.-C.G. contributed to variant validation. M.L., R.S., and K.B. provided functional validation of variants (minigene splicing assays). E.V. facilitated access to Codified and data transfer. R.B.D., R.J.G., and J.E.P. provided clinical support. R.A.L. consented and recruited the cohort. J.R.L., R.A.G., and J.E.P. provided funding. All authors reviewed and approved the final manuscript.

## Web Resources

Online Mendelian Inheritance in Man (OMIM), http://www.omim.org/

gnomAD, https://gnomad.broadinstitute.org/

SpliceAI Lookup, https://spliceailookup.broadinstitute.org/

Human Phenotype Ontology, https://hpo.jax.org/

ClinVar, https://www.ncbi.nlm.nih.gov/clinvar/

dbGaP, https://dbgap.ncbi.nlm.nih.gov/home/

## Data and code availability

Variants identified in this study have been submitted to ClinVar (ncbi.nlm.nih.gov/clinvar), and ClinVar accession numbers are listed in Table S1. The subjects have provided written informed consent for sharing of their genomic data in controlled-access scientific databases, and data have been deposited to AnVIL and/or dbGaP under accessions phs000711.v5.p1 and phs003047.v3.p2. Access to these data may be granted to qualified researchers who meet the criteria for access to confidential human subject data, subject to approval by the appropriate Institutional Review Board and Data Access Committee at Baylor College of Medicine. This study did not generate code; software and tools used are cited in the methods and listed in web resources.

---

| Family ID | Solve Status | Gene(s) | Genomic Change | Protein Change | Zygosity | ACMG/AMP Classification | Hair | Eyebrows/Eyelashes | Sweating | Nails | Teeth | Atopic Triad |
|---|---|---|---|---|---|---|---|---|---|---|---|---|
| 1 | Solved | *WNT10A*<br>NM_025216.3 | c.318C>G<br>c.321C>A | p.Asn106Lys<br>p.Cys107Ter | Comp het | p.Asn106Lys: LP<br>p.Cys107Ter: P | Fine | Sparse | Heat Intol | Thin, Concave | Conical, Hypodontia, Microdontia | A |
| 2 | Solved | *WNT10A*<br>NM_025216.3 | c.321C>A<br>c.682T>A | p.Cys107Ter<br>p.Phe228Ile | Comp het | p.Cys107Ter: P<br>p.Phe228Ile: P | Sparse, Coarse | Abs | Abs | Thin | Conical, Hypodontia, Microdontia | Abs |
| 3 | Solved | *WNT10A*<br>NM_025216.3 | c.318C>G<br>c.1135C>T | p.Asn106Lys<br>p.Arg379Cys | Comp het | p.Asn106Lys: LP<br>p.Arg379Cys: LP | Fine, Brittle | Sparse | Hypohidrosis | Malformed, Thin | Conical, Hypodontia, Microdontia | Abs |
| 4 | Solved | *WNT10A*<br>NM_025216.3 | c.321C>A | p.Cys107Ter | Hom | P | Sparse | Abs | Hypohidrosis, Heat Intol | Thin, Concave | Conical, Hypodontia, Microdontia | E |
| 5 | Solved | *WNT10A*<br>NM_025216.3 | c.321C>A | p.Cys107Ter | Hom | P | Sparse, Brittle, Fine | Abs | Hypohidrosis | Hyperconvex | Conical, Hypodontia, Microdontia | Abs |
| 6 | Solved | *WNT10A*<br>NM_025216.3 | c.682T>A<br>c.532_536del | p.Phe228Ile<br>p.Gln178GlyfsTer7 | Comp het | p.Phe228Ile: P<br>p.Gln178GlyfsTer7: P | Abs | Abs | Hypohidrosis, Heat Intol | Thin, Malformed fingernails, Missing toenails | Conical, Hypodontia, Microdontia | E |
| 7 | Solved | *WNT10A*<br>NM_025216.3 | c.682T>A | p.Phe228Ile | Hom | p.Phe228Ile: P | Abs | Abs | Abs | Thin, Slow-growing | Conical, Hypodontia, Microdontia | Abs |
| 8 | Solved | *WNT10A*<br>NM_025216.3 | c.321C>A<br>c.682T>A | p.Cys107Ter<br>p.Phe228Ile | Comp het | p.Cys107Ter: P<br>p.Phe228Ile: P | Slow-growing | Abs | Heat Intol | Malformed, Concave | Conical, Hypodontia, Microdontia | E, AR |
| 9 | Solved | *WNT10A*<br>NM_025216.3 | c.321C>A | p.Cys107Ter | Hom | P | Sparse, Brittle, Fine | Abs | Hypohidrosis, Heat Intol | Abs | Conical, Hypodontia, Microdontia | AR |
| 10 | Solved | *WNT10A*<br>NM_025216.3 | c.321C>A<br>c.1084T>C | p.Cys107Ter<br>p.Cys362Arg | Comp het | p.Cys107Ter: P<br>p.Cys362Arg: LP | Sparse, Fine | Sparse | Abs | Malformed, Concave, Leukonychia | Conical, Hypodontia, Enamel hypoplasia | A, AR |
| 11 | Solved | *WNT10A*<br>NM_025216.3 | c.321C>A<br>c.682T>A | p.Cys107Ter<br>p.Phe228Ile | Comp het | p.Cys107Ter: P<br>p.Phe228Ile: P | Sparse, Brittle | Sparse | Hypohidrosis, Heat Intol | Thin, Concave | Conical, Hypodontia, Microdontia | Abs |
| Family ID | Solve Status | Gene(s) | Genomic Change | Protein Change | Zygosity | ACMG/AMP Classification | Hair | Eyebrows/Eyelashes | Sweating | Nails | Teeth | Atopic Triad |
| 12 | Solved | *TSPEAR*<br>NM_144991.3 | c.38del<br>c.1857-2219G>A | p.Leu13ArgfsTer38<br>N/A | Comp het | p.Leu13ArgfsTer38: P<br>c.1857-2219G>A: LP | Fine, Brittle | Abs | Hypohidrosis, Heat Intol | Malformed toenails, Fragile, Concave | Conical, Hypodontia | Abs |
| 13 | Solved | *TSPEAR*<br>NM_144991.3 | c.1331G>A<br>c.1251G>C | p.Arg444Gln<br>p.Gln417His | Comp het | p.Arg444Gln: LP<br>p.Gln417His: LP | Abs | Sparse | Hypohidrosis, Heat Intol | Malformed | Conical, Hypodontia, Microdontia | E |
| 14 | Solved | *TSPEAR*<br>NM_144991.3 | c.1915G>A<br>c.1493G>T | p.Asp639Asn<br>p.Gly498Val | Comp het | p.Asp639Asn: LP<br>p.Gly498Val: LP | Sparse, Slow-growing | Abs | Hypohidrosis | Thin, Slow-growing | Abnormal morphology, Dental crowding | Abs |
| 15 | Solved | *TSPEAR*<br>NM_144991.3<br>*FLG*<sup>a</sup><br>NM_002016.2 | c.1915G>A<br>c.38del;<br>c.4420C>T | p.Asp639Asn<br>p.Leu13ArgfsTer38;<br>p.Arg1474Ter | Comp het;<br>Het | p.Asp639Asn: LP<br>p.Leu13ArgfsTer38: P;<br>p.Arg1474Ter: LP | Fine, Brittle | Abs | Hyperhidrosis | Fragile, Concave | Conical, Hypodontia, Microdontia | E |
| 16 | Probably Solved | *TSPEAR*<br>NM_144991.3 | c.1915G>A<br>c.1327C>T | p.Asp639Asn<br>p.His443Tyr | Comp het | p.Asp639Asn: LP<br>p.His443Tyr: VUS | Fine, Brittle | Abs | Hypohidrosis, Heat Intol | Thin | Conical, Hypodontia | Abs |
| 17 | Probably Solved | *TSPEAR*<br>NM_144991.3 | c.1915G>A<br>c.923-220_1336+274del | p.Asp639Asn<br>N/A | Comp het | p.Asp639Asn: LP<br>c.923-220_1336+274del: VUS | Sparse | Abs | Abs | Abs | Conical, Hypodontia | Abs |
| 18 | Probably Solved | *TSPEAR*<br>NM_144991.3 | c.589C>T<br>c.490G>A | p.Arg197Ter<br>p.Val164Met | Comp het | p.Arg197Ter: P<br>p.Val164Met: VUS | Sparse, Fine | Sparse | Abs | Thin | Conical, Hypodontia, Microdontia | E |
| 19 | Solved | *EDAR*<br>NM_022336.4 | c.1199G>C | p.Arg400Pro | Het | LP | - | - | - | - | - | - |
| 20 | Solved | *EDAR*<br>NM_022336.4 | c.1213G>A | p.Gly405Ser | Het | LP | Sparse, Fine | Sparse | Hypohidrosis, Heat Intol | Thin | Dental crowding, Hypodontia | Abs |
| 21 | Solved | *EDAR*<br>NM_022336.4 | c.1121G>A | p.Trp374Ter | Het | P | Fine | Sparse | Hypohidrosis, Heat Intol | Fragile, Concave | Conical, Hypodontia, Microdontia | A |
| 22 | Solved | *EDAR*<br>NM_022336.4 | c.442T>A<br>c.259T>C | p.Cys148Ser<br>p.Cys87Arg | Comp het | p.Cys148Ser: LP<br>p.Cys87Arg: LP | Sparse, Brittle, Fine | Sparse | Hypohidrosis, Heat Intol | Abs | Abnormal morphology, Hypodontia, Microdontia | Abs |
| Family ID | Solve Status | Gene(s) | Genomic Change | Protein Change | Zygosity | ACMG/AMP Classification | Hair | Eyebrows/Eyelashes | Sweating | Nails | Teeth | Atopic Triad |
| 23 | Solved | *EDAR*<br>NM_022336.4 | c.1072C>T | p.Arg358Ter | Het | P | Sparse, Brittle, Fine | Sparse | Hypohidrosis, Heat Intol | Abs | Conical, Hypodontia, Microdontia | AR |
| 24 | Solved | *EDA*<br>NM_001399.5 | c.924+8C>A | N/A | Hemi | LP | Fine, Brittle | Sparse | Hypohidrosis, Heat Intol | Abs | Conical, Hypodontia, Delayed Eruption | E |
| 25 | Solved | *EDA*<br>NM_001399.5<br>*WNT10A*<sup>b</sup><br>NM_025216.3 | c.742-14T>G;<br>c.682T>A | N/A;<br>p.Phe228Ile | Hemi;<br>Het | c.742-14T>G: LP;<br>p.Phe228Ile: P | Abs | Abs | Hypohidrosis | Abs | Abnormal morphology, Hypodontia | E |
| 26 | Solved | *TP63*<br>NM_003722.5 | c.953G>A | p.Arg318His | Het | P | Fair | Sparse | Abs | Abs | Cleft palate | Abs |
| 27 | Solved | *TP63*<br>NM_003722.5 | c.1679_1681del | p.Ser560del | Het | LP | - | - | - | - | - | - |
| 28 | Solved | *GJB6*<br>NM_001110219.3 | c.31G>A | p.Gly11Arg | Het | P | Sparse, Brittle | Sparse | Abs | Malformed, Thin | Abs | E, A, AR |
| 29 | Solved | *MAP3K20*<br>NM_016653.3 | c.850_851+1del | p.Arg284del | Het | LP | Sparse, Brittle | Sparse | Hypohidrosis, Heat Intol | Malformed | Conical, Hypodontia, Microdontia, Natal Teeth | Abs |
| 30 | Solved | *KDF1*<br>NM_152365.3 | c.795C>A | p.Asp265Glu | Het | LP | Fine, Brittle | Abs | Abs | Abs | Conical, Hypodontia, Natal Teeth | E |
| 31 | Solved | *DLX3*<br>NM_005220.3 | c.545C>T | p.Ser182Phe | Het | LP | Sparse, Fine (Mosaic) | Abs | Abs | Abs | Dental crowding, Enamel Agenesis, Carious Teeth, Taurodontism | Abs |
| 32 | Solved | *IKBKG*<br>NM_001099857.5 | c.768+5G>T | N/A | Het | LP | Abs | Abs | Hypohidrosis, Heat Intol | Malformed | Conical Hypodontia | Abs |

<sup>a</sup>The proband in family 15 also carries a heterozygous *FLG* loss-of-function variant, a known risk factor for eczema, reported as a secondary finding. The ED phenotype is attributed to the biallelic *TSPEAR* variants.
<sup>b</sup>The proband’s ED is attributed to the hemizygous *de novo* *EDA*:c.742-14T>G variant. He is also heterozygous for the paternally inherited *WNT10A* p.(Phe228Ile), reported as a carrier finding that may contribute to his dental phenotype.

**Table 1. Clinical and molecular findings in a cohort of individuals with ectodermal dysplasia.** Solve status, causal gene(s), genomic and predicted protein changes, and zygosity are shown for each of the 32 solved or probably solved families. Phenotypic features are grouped by hair, eyebrows/eyelashes, sweating, nails, teeth, and atopic triad (asthma, eczema, allergic rhinitis) findings reported for each affected individual. Abbreviations are as follows: A, Asthma; Abs, not endorsed; AR, Allergic Rhinitis; Comp het, Compound Heterozygous; E, Eczema; Heat Intol, Heat Intolerance; Hemi, Hemizygous; Het, Heterozygous; Hom, Homozygous; LP, Likely Pathogenic; N/A, Not Applicable; P, Pathogenic; VUS, Variant of Uncertain Significance; -, Not Reported. Features marked “Abs” were not endorsed on the phenotype survey. Full phenotype lists for both probands and affected family members are included in Table S1.

## Supplemental Materials

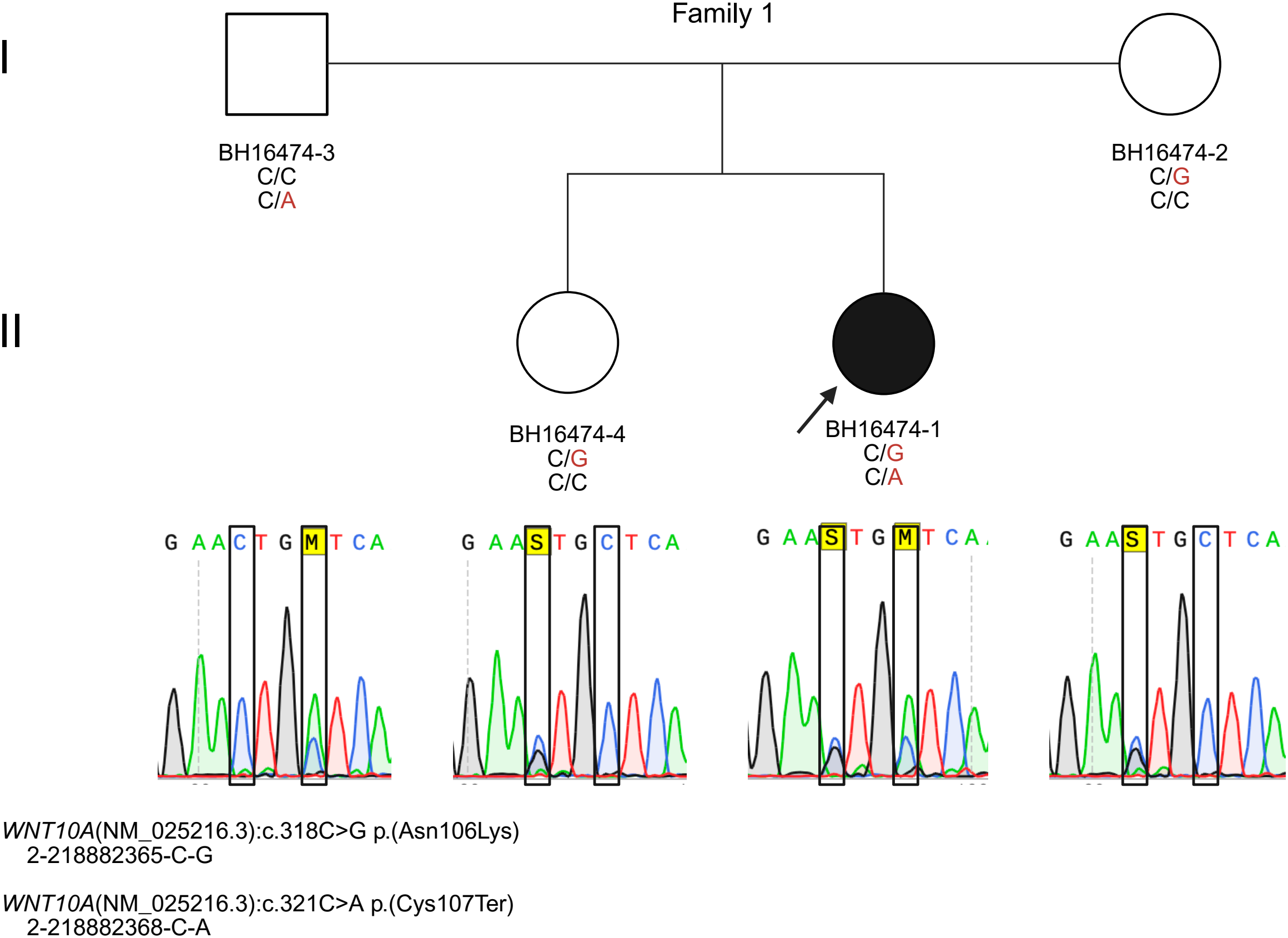

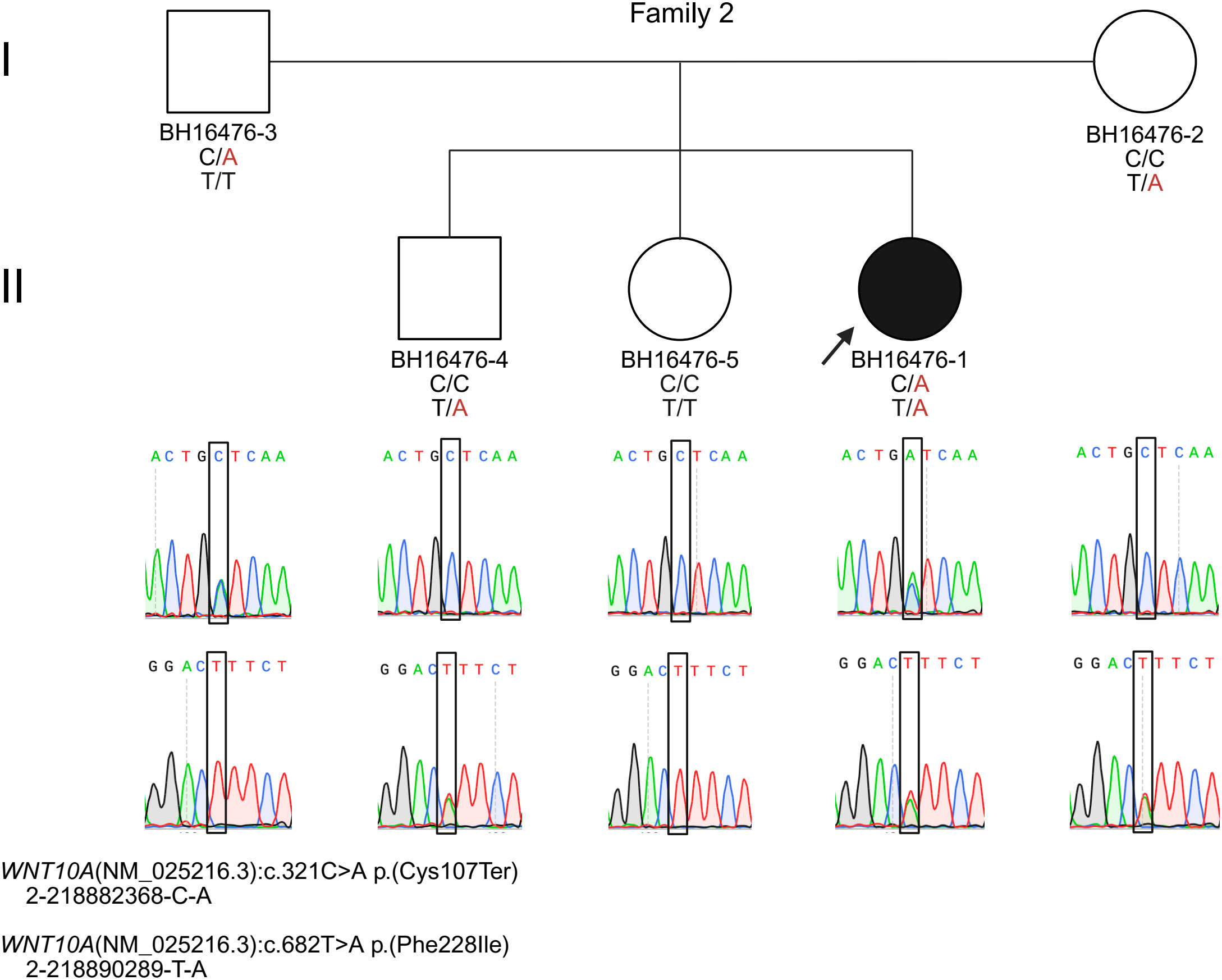

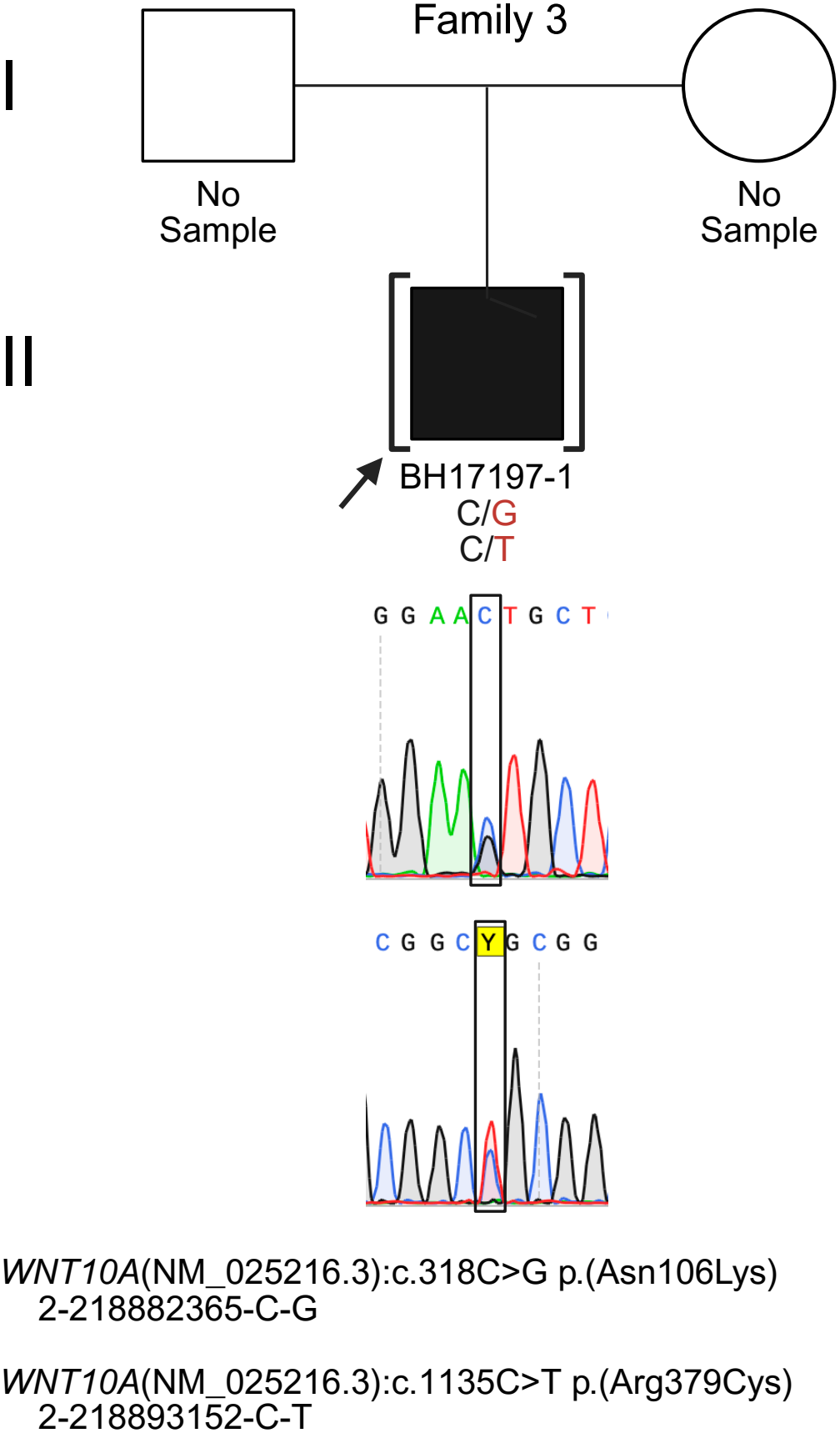

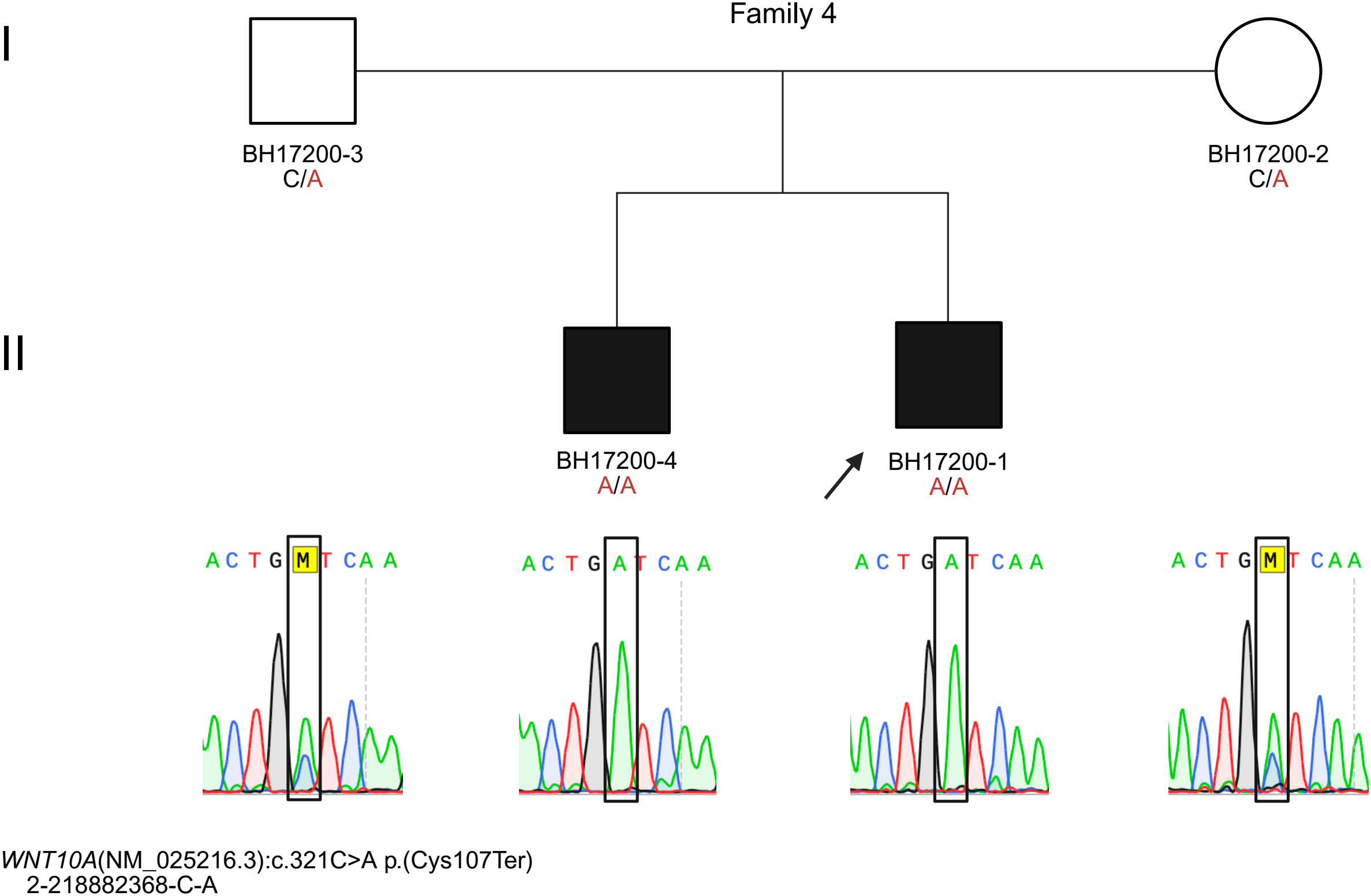

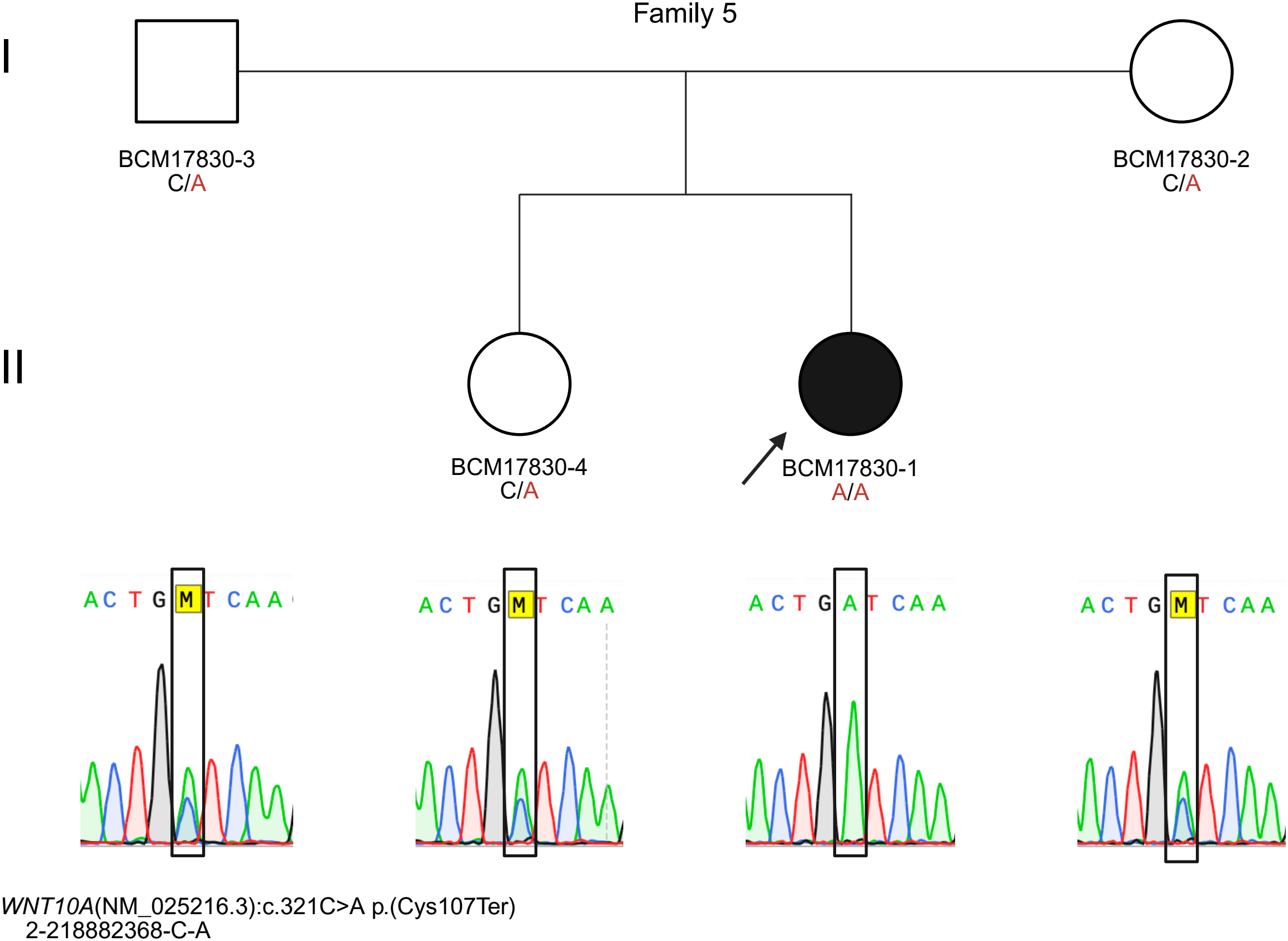

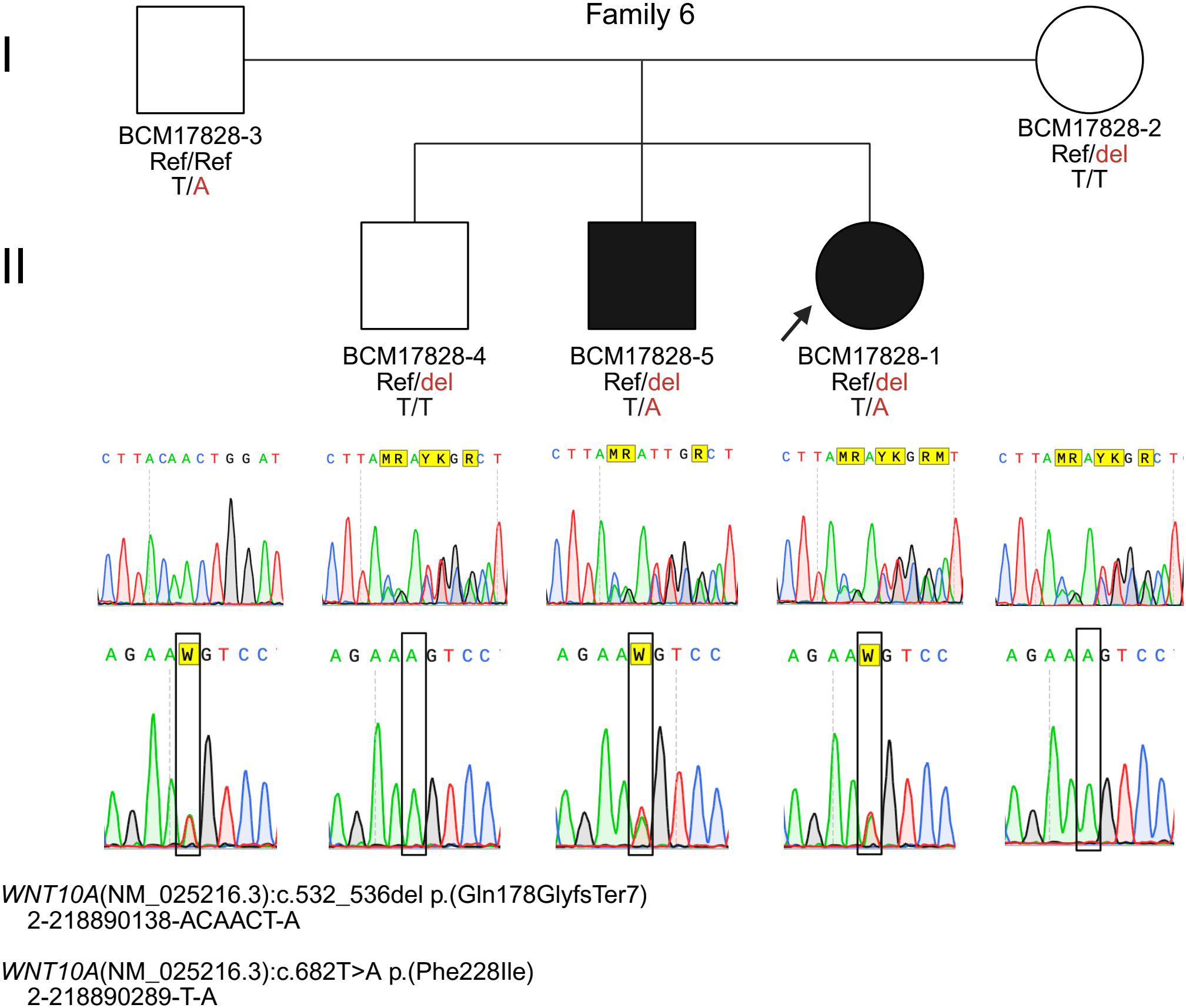

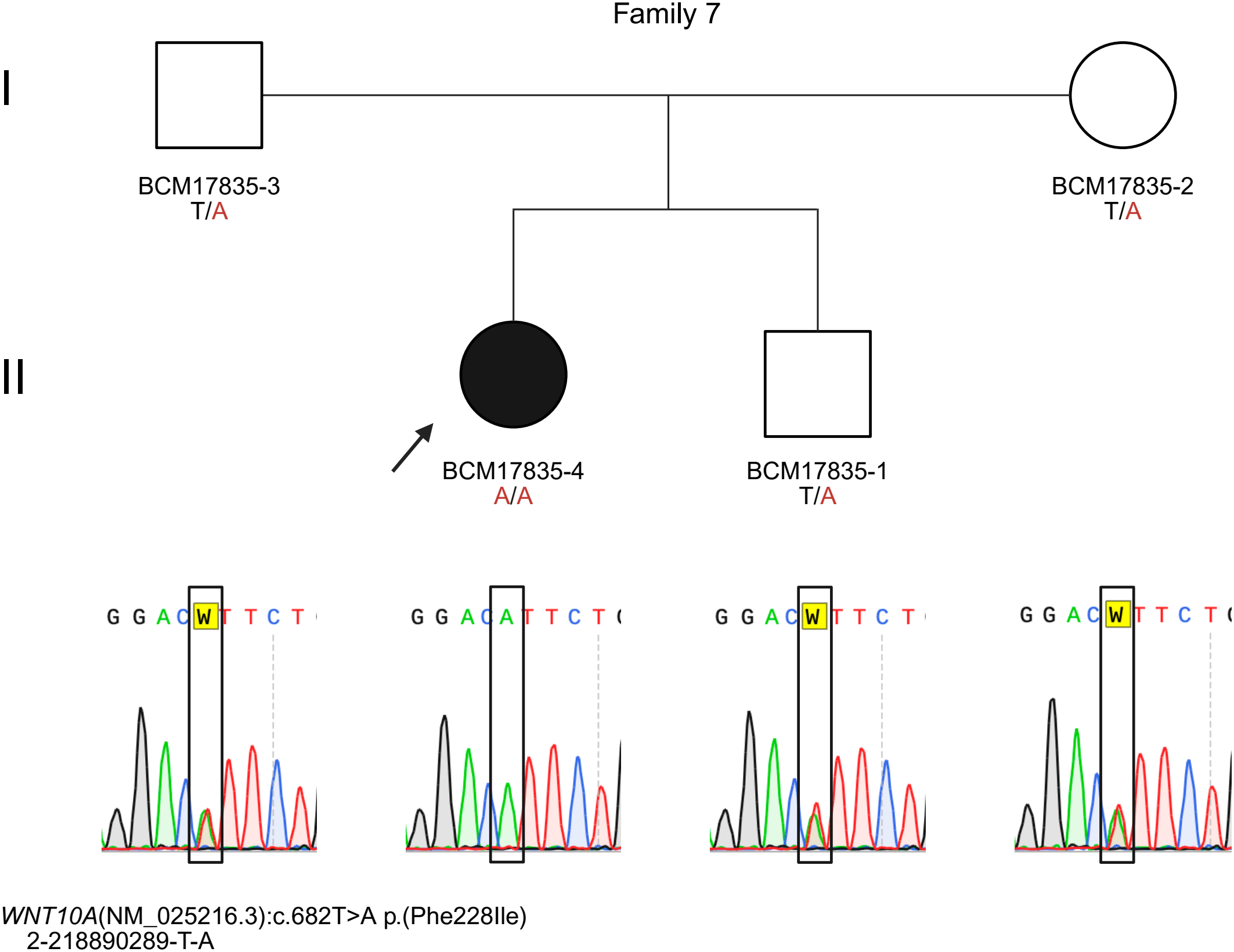

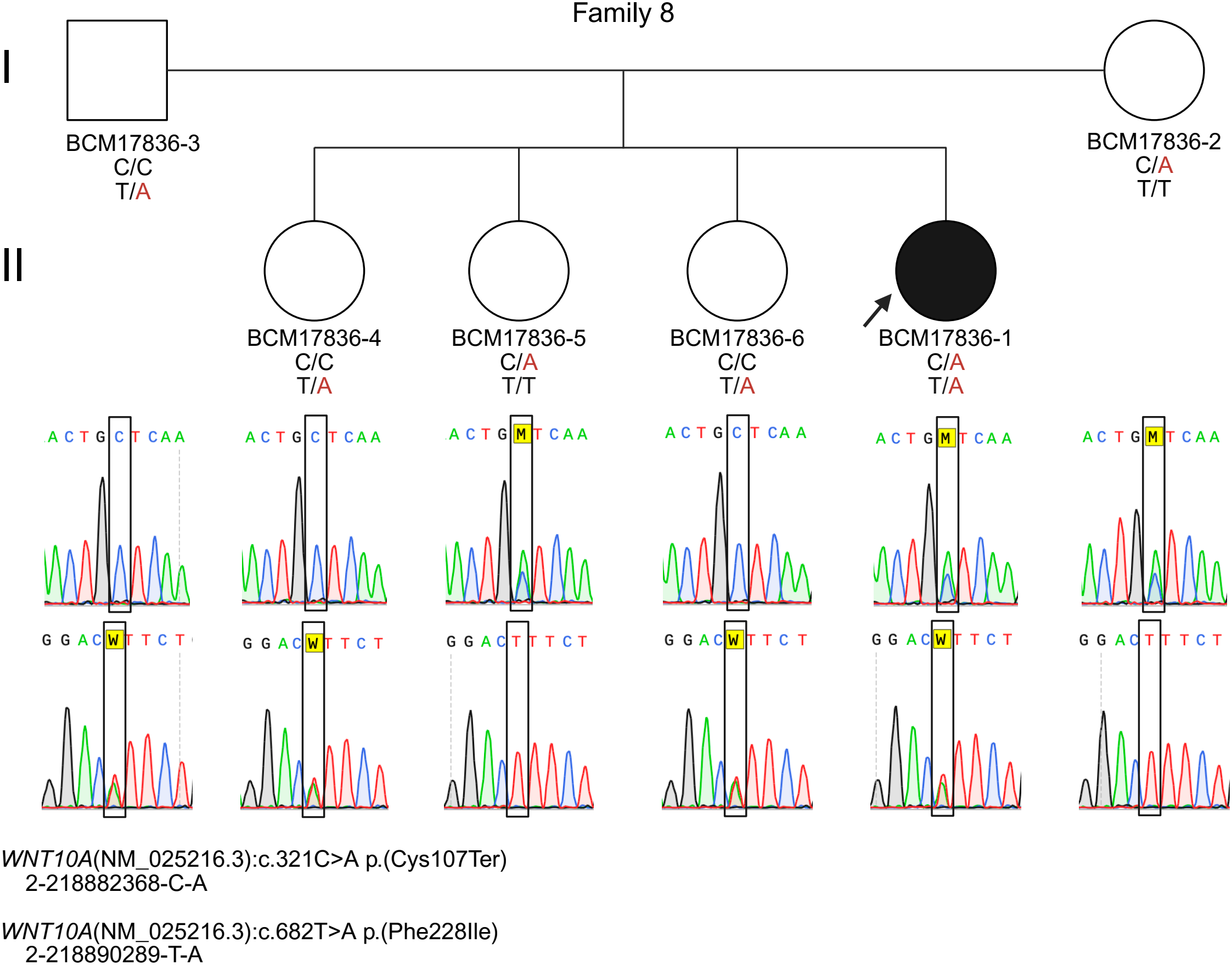

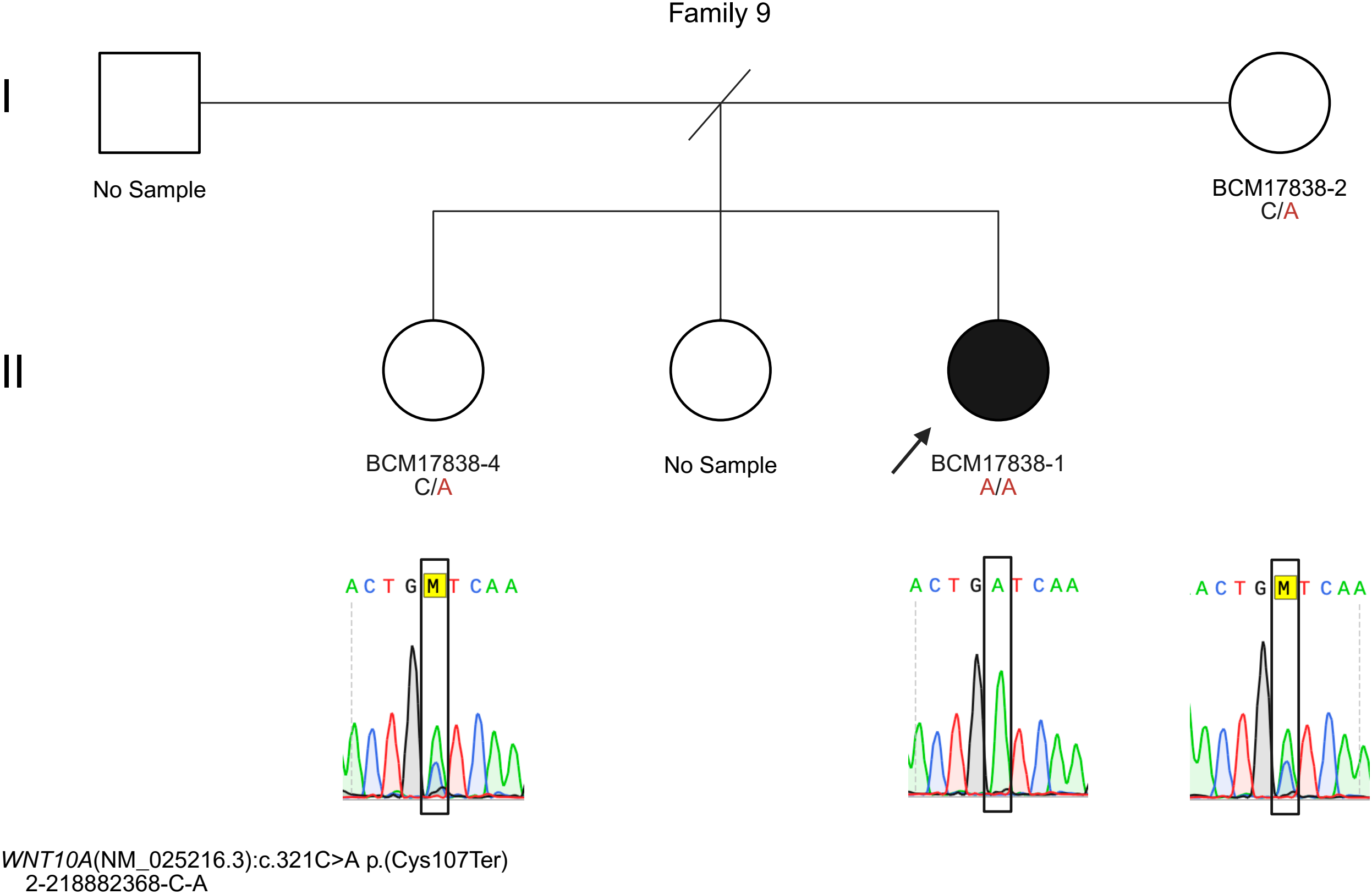

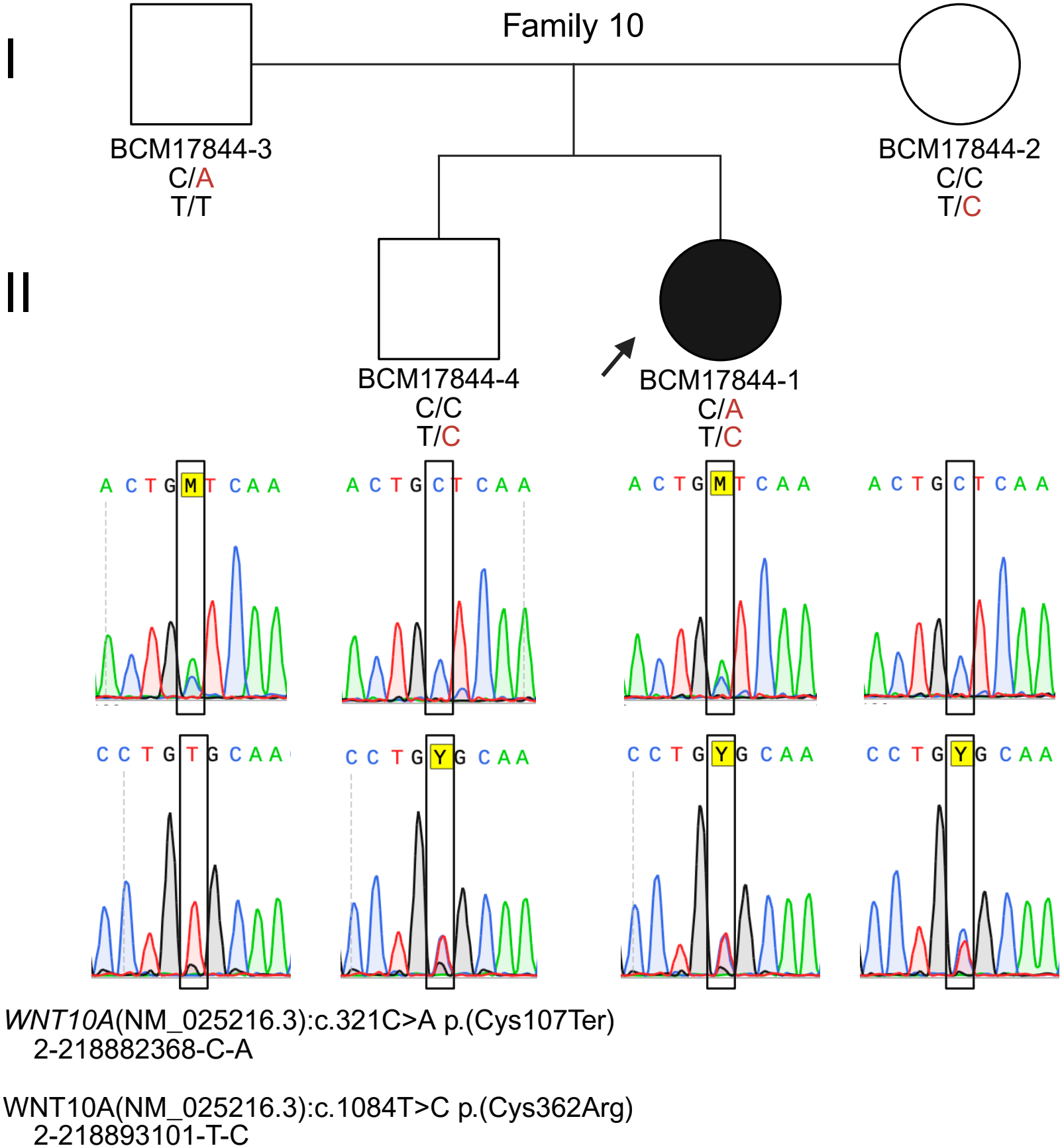

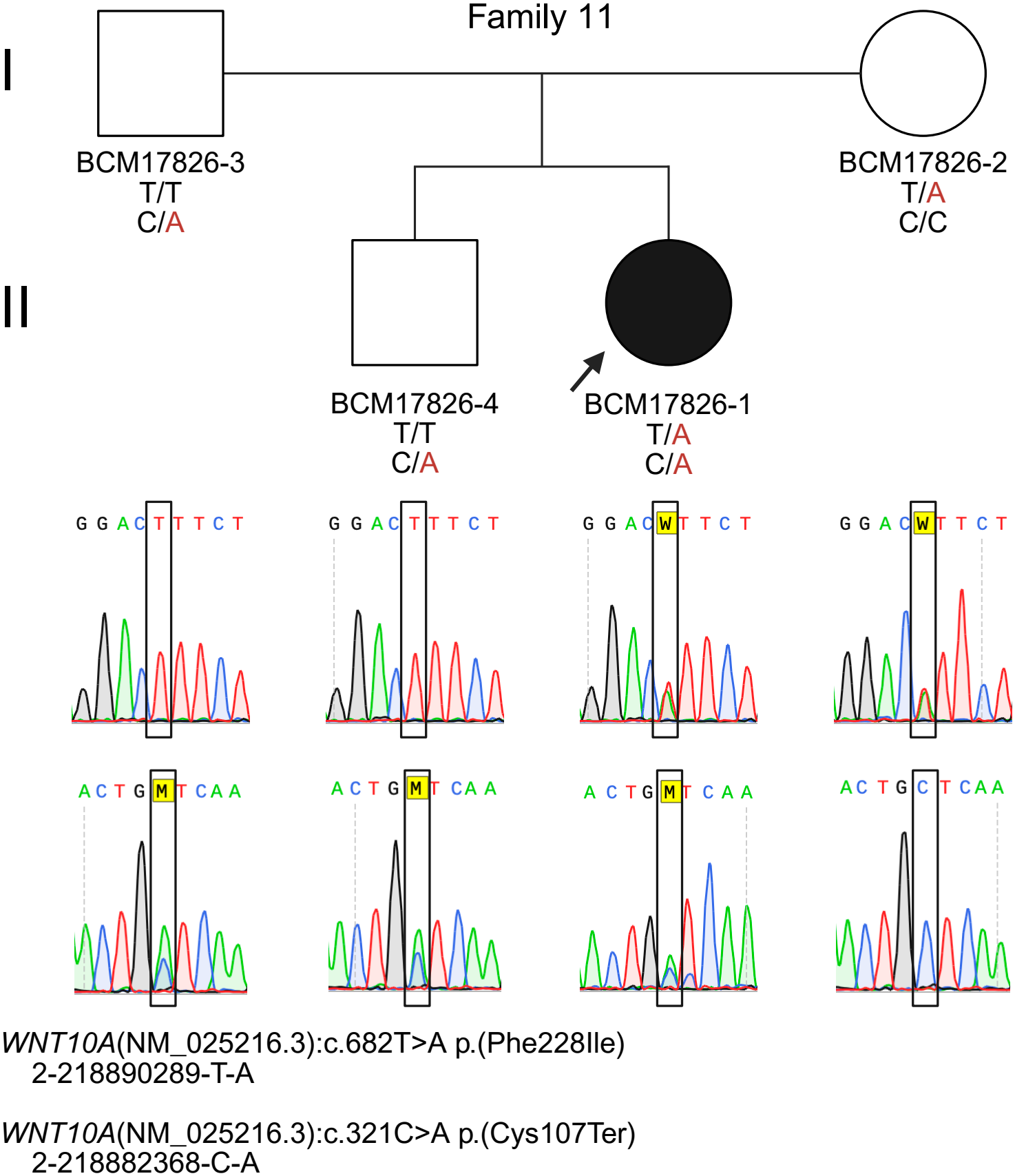

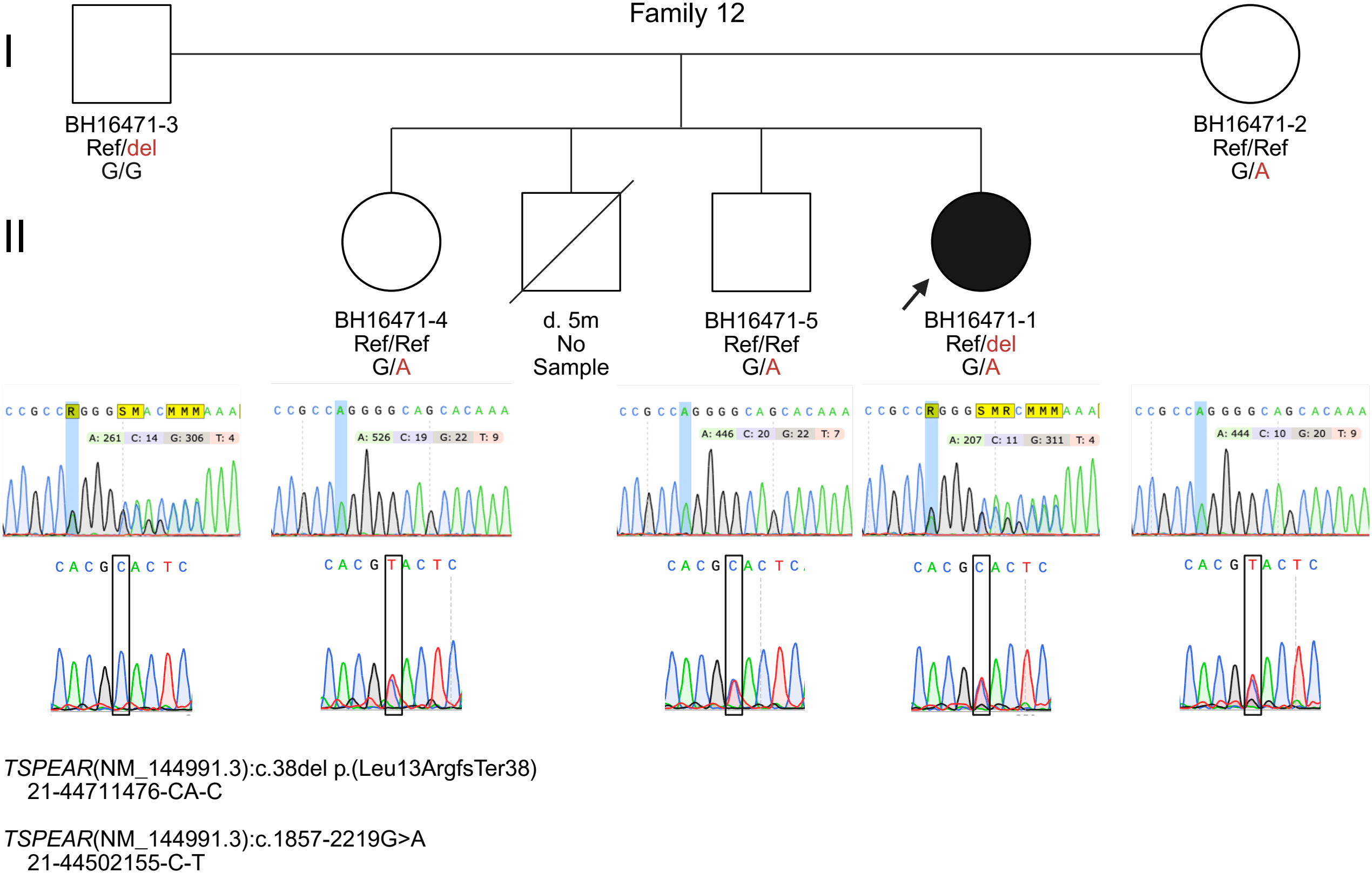

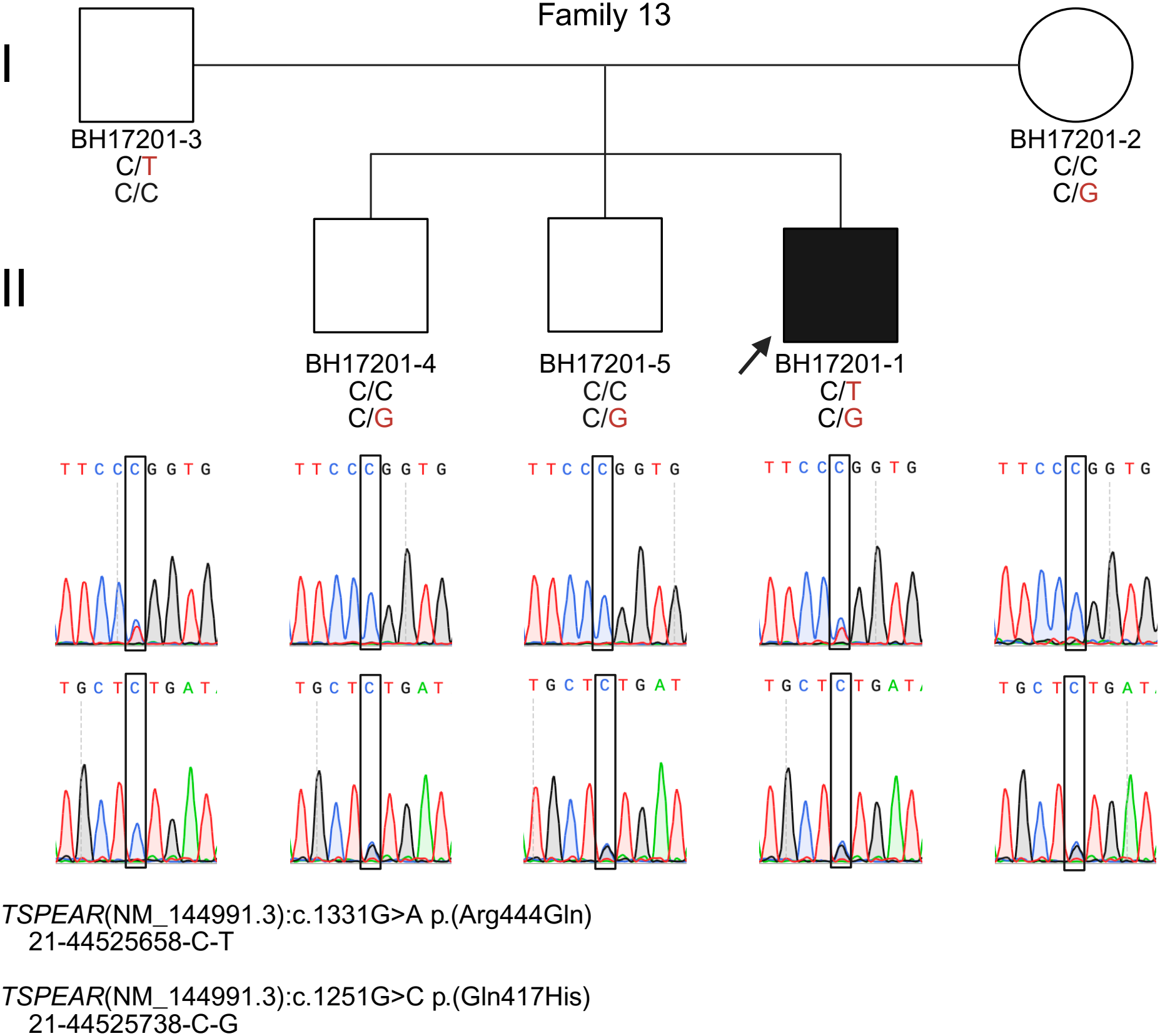

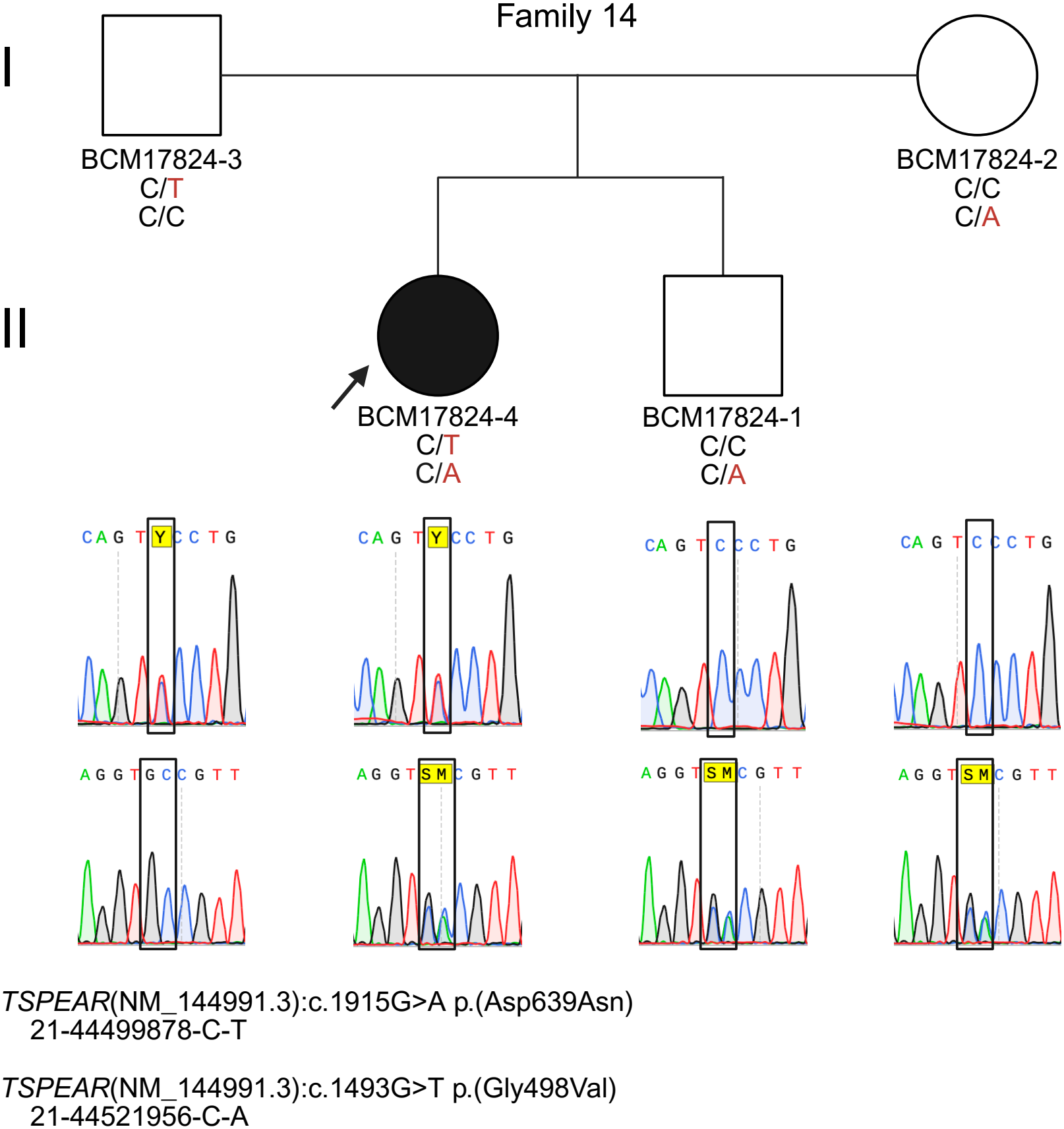

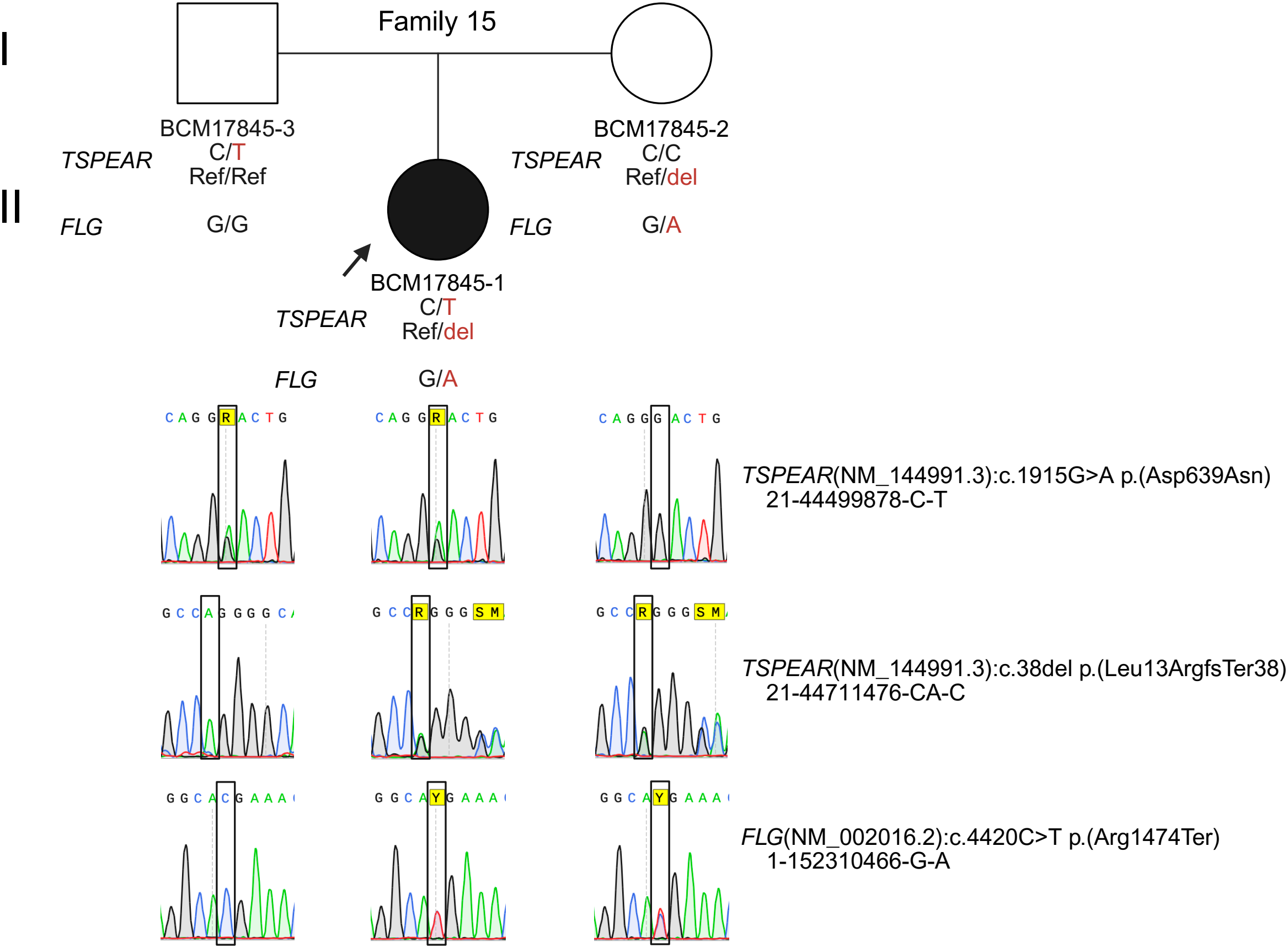

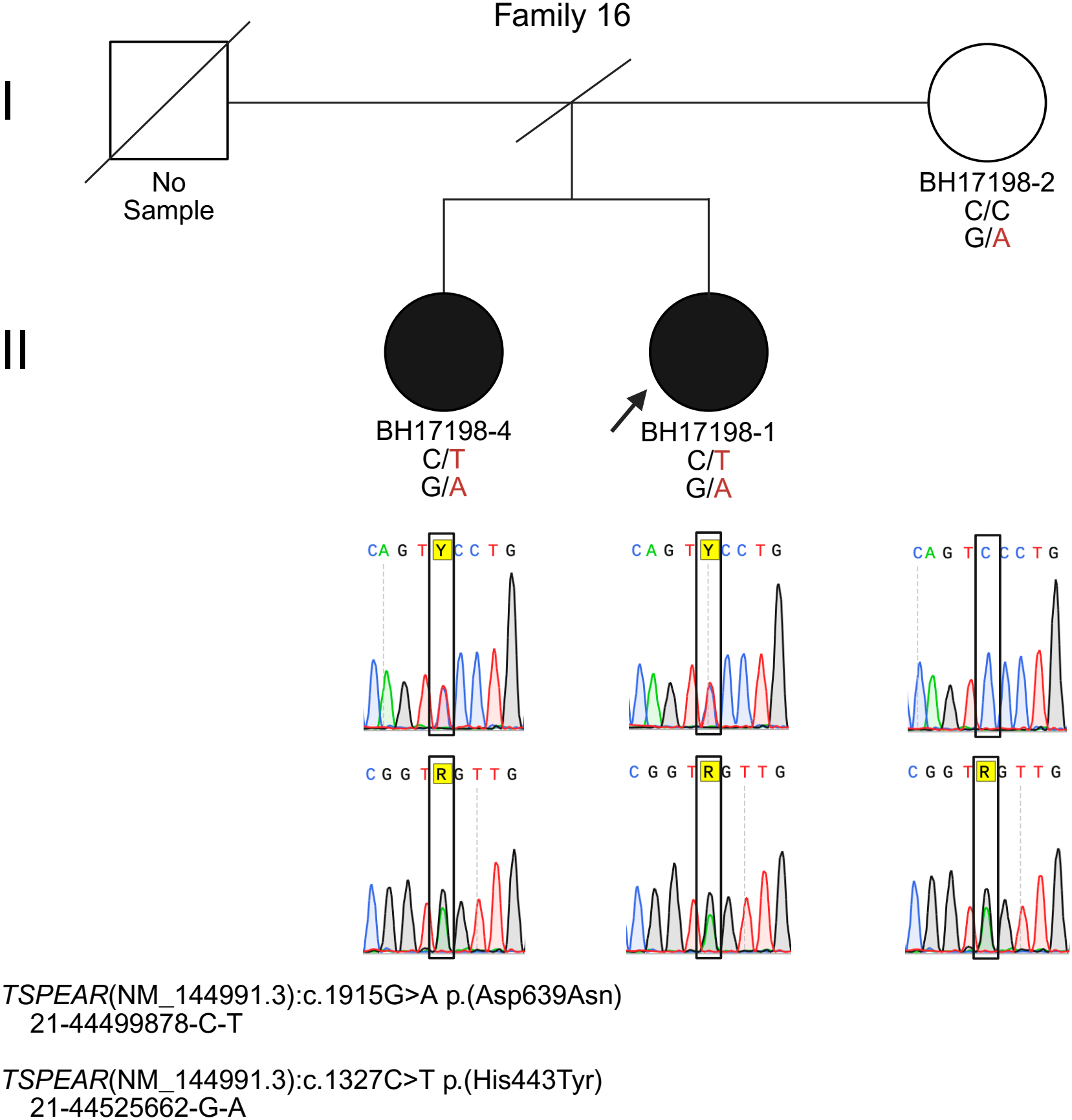

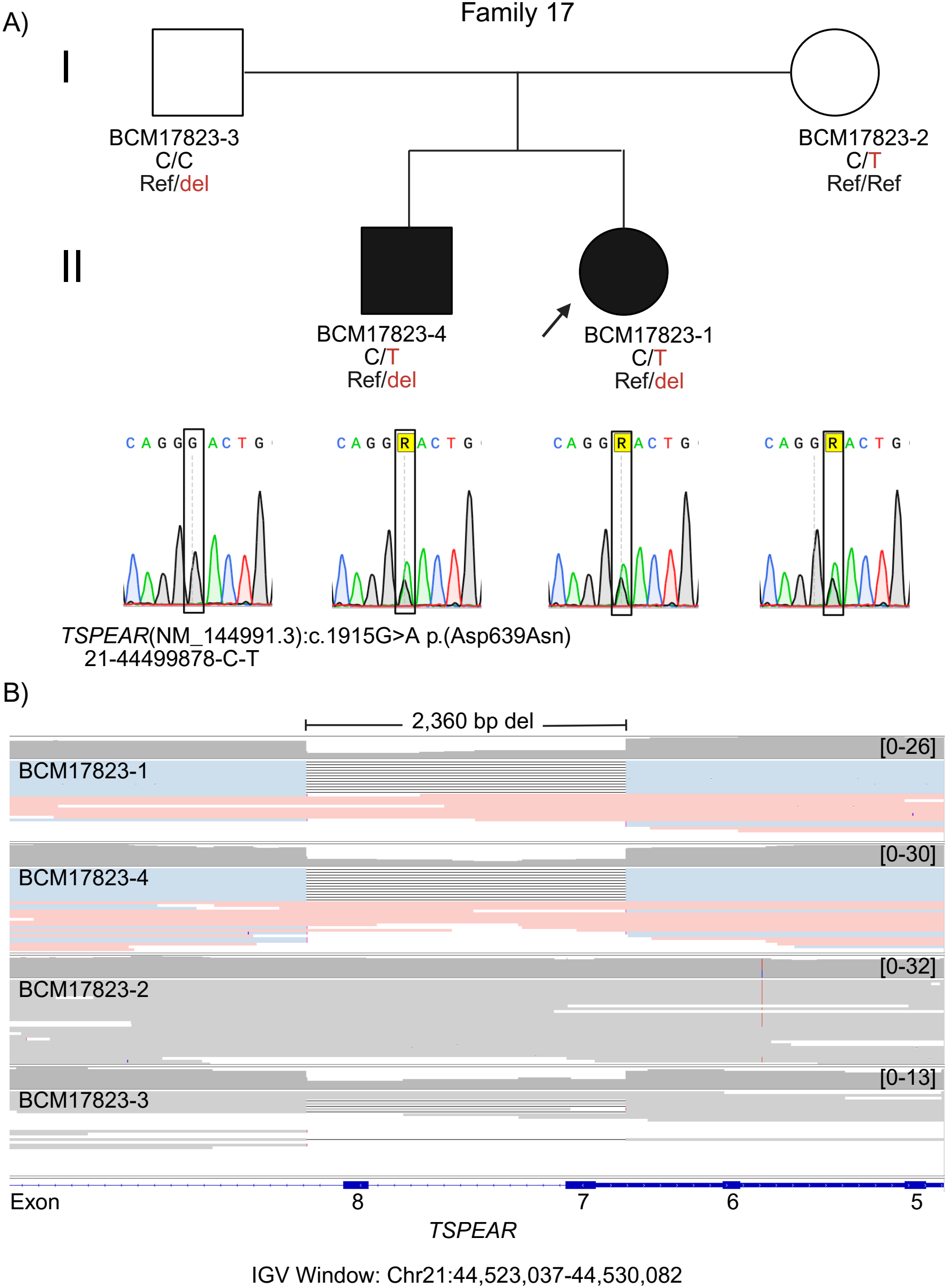

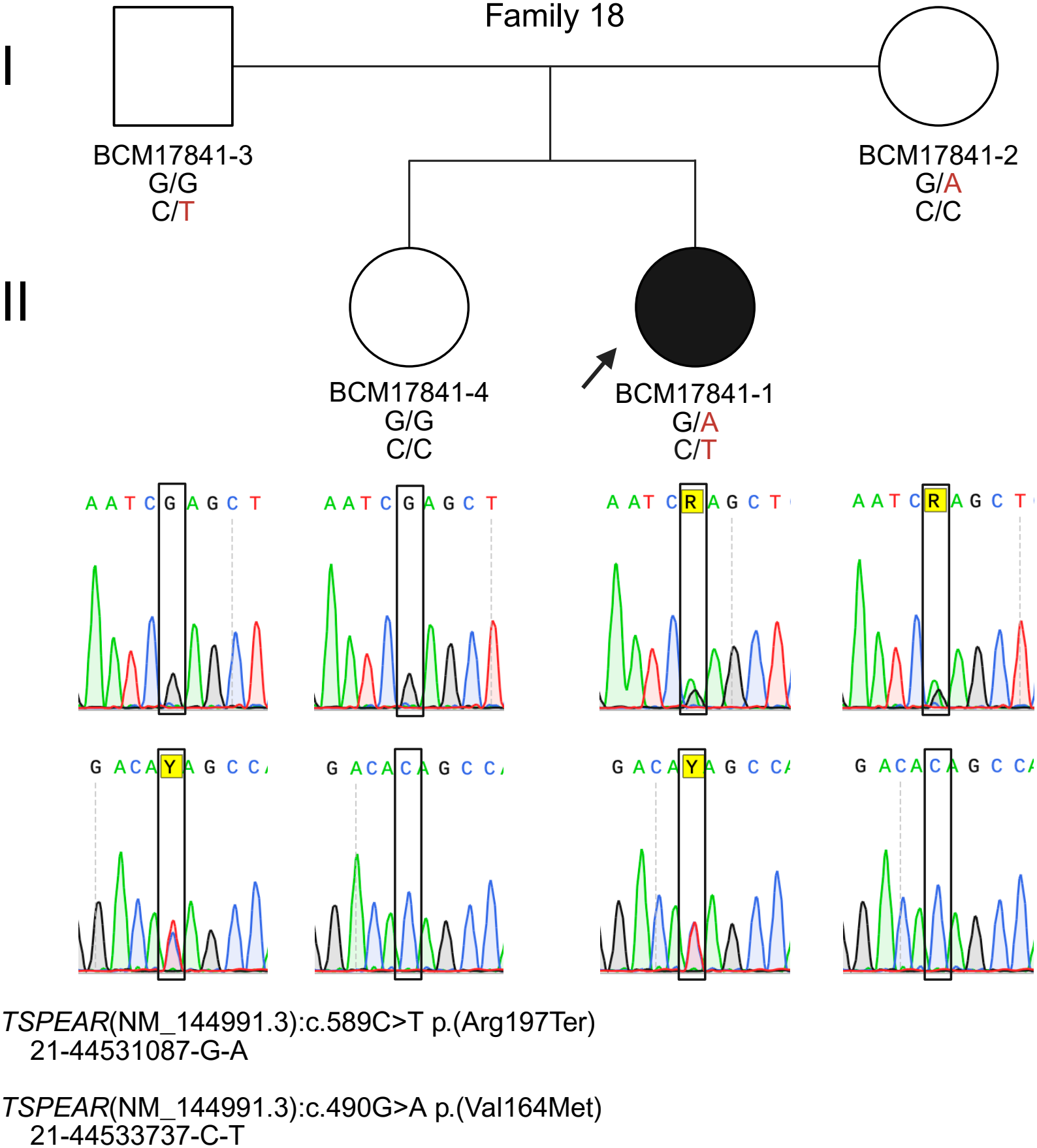

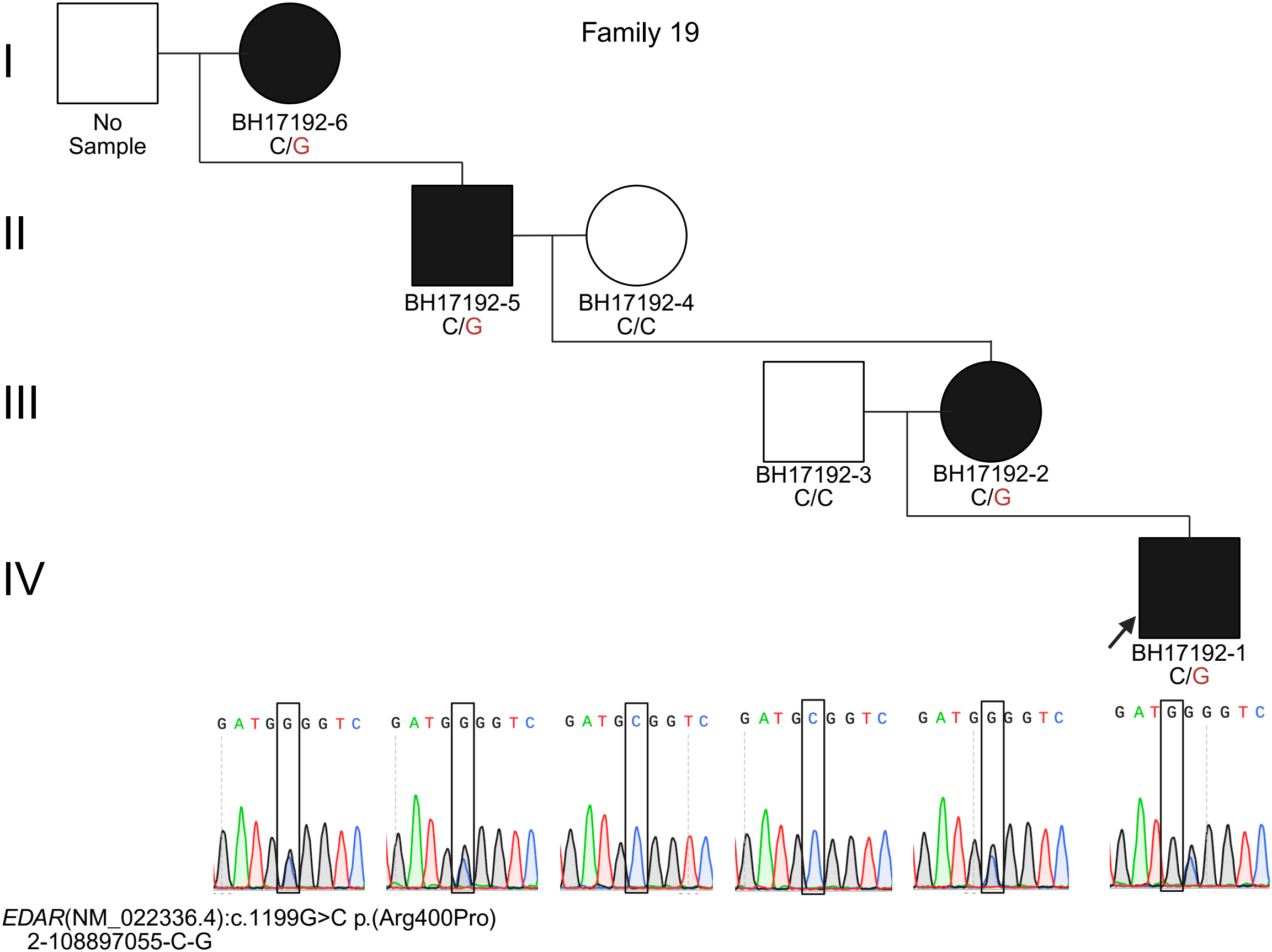

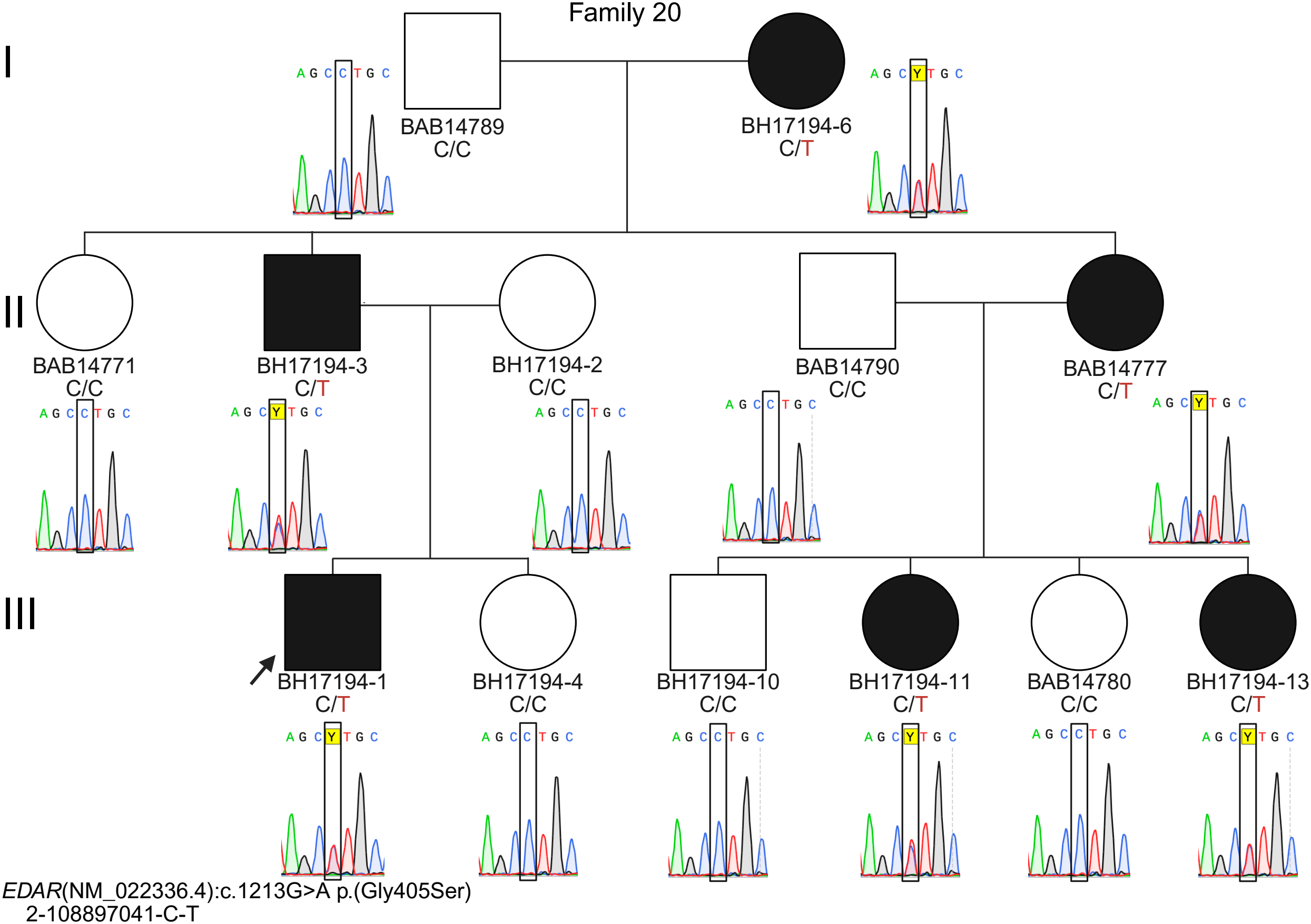

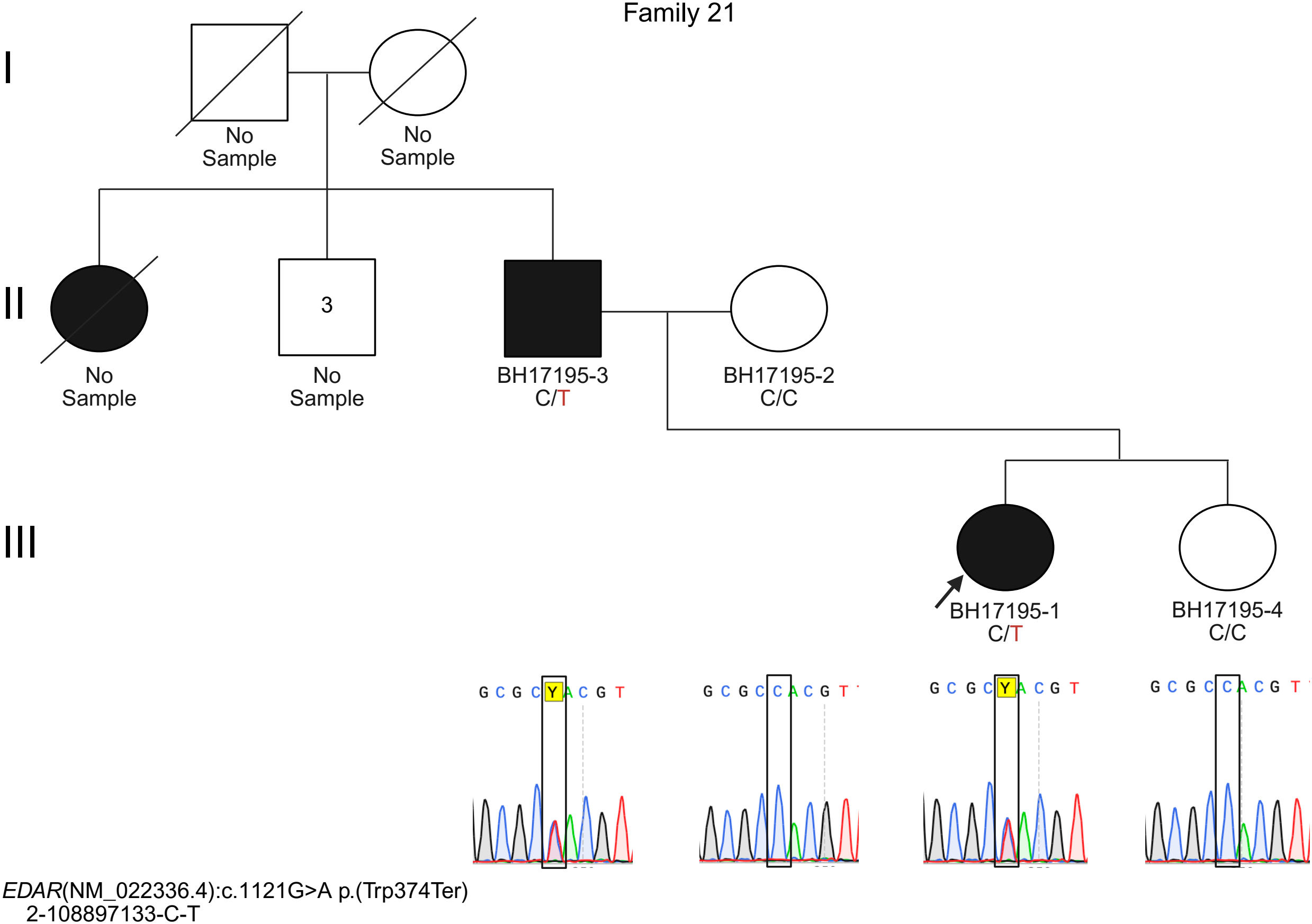

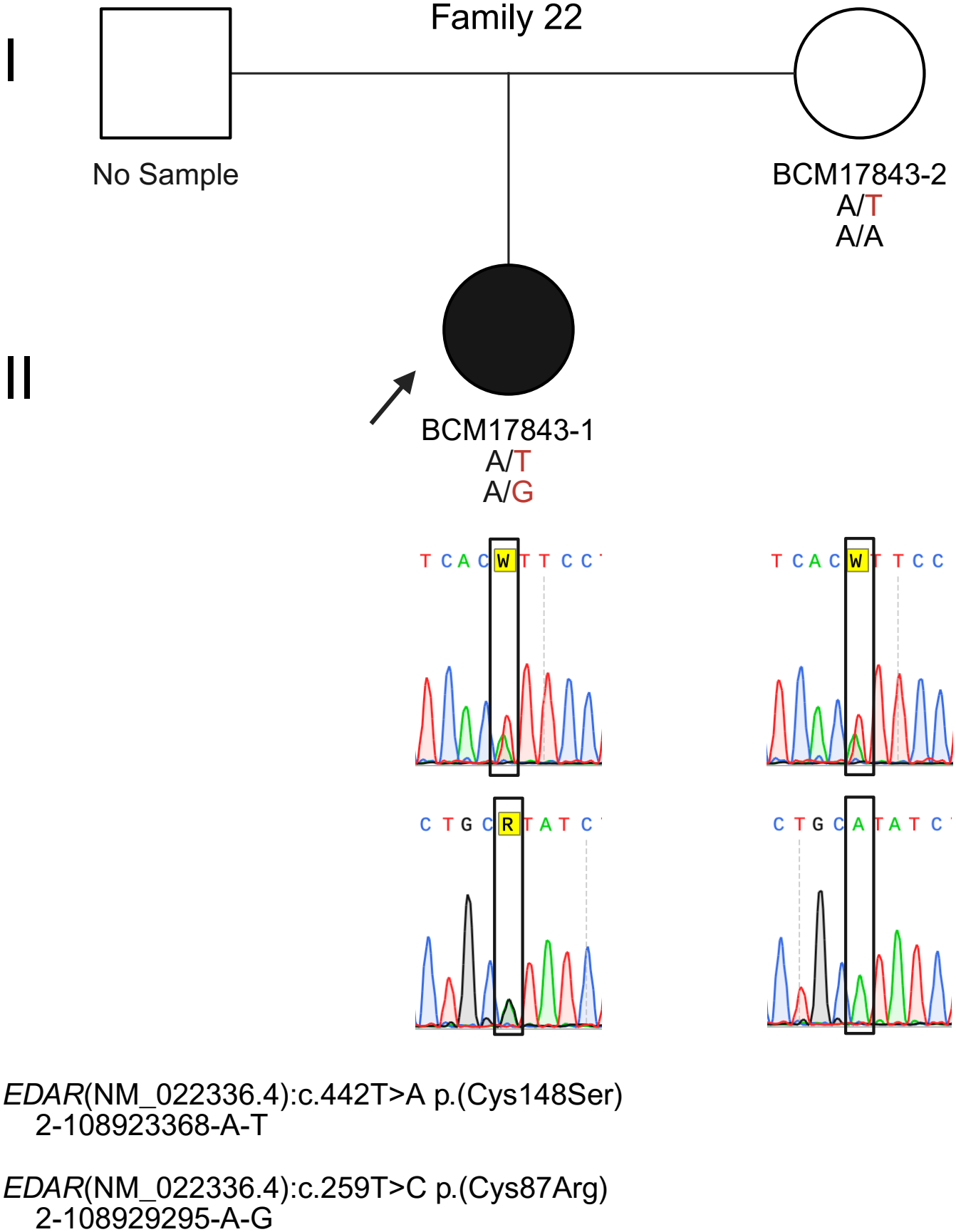

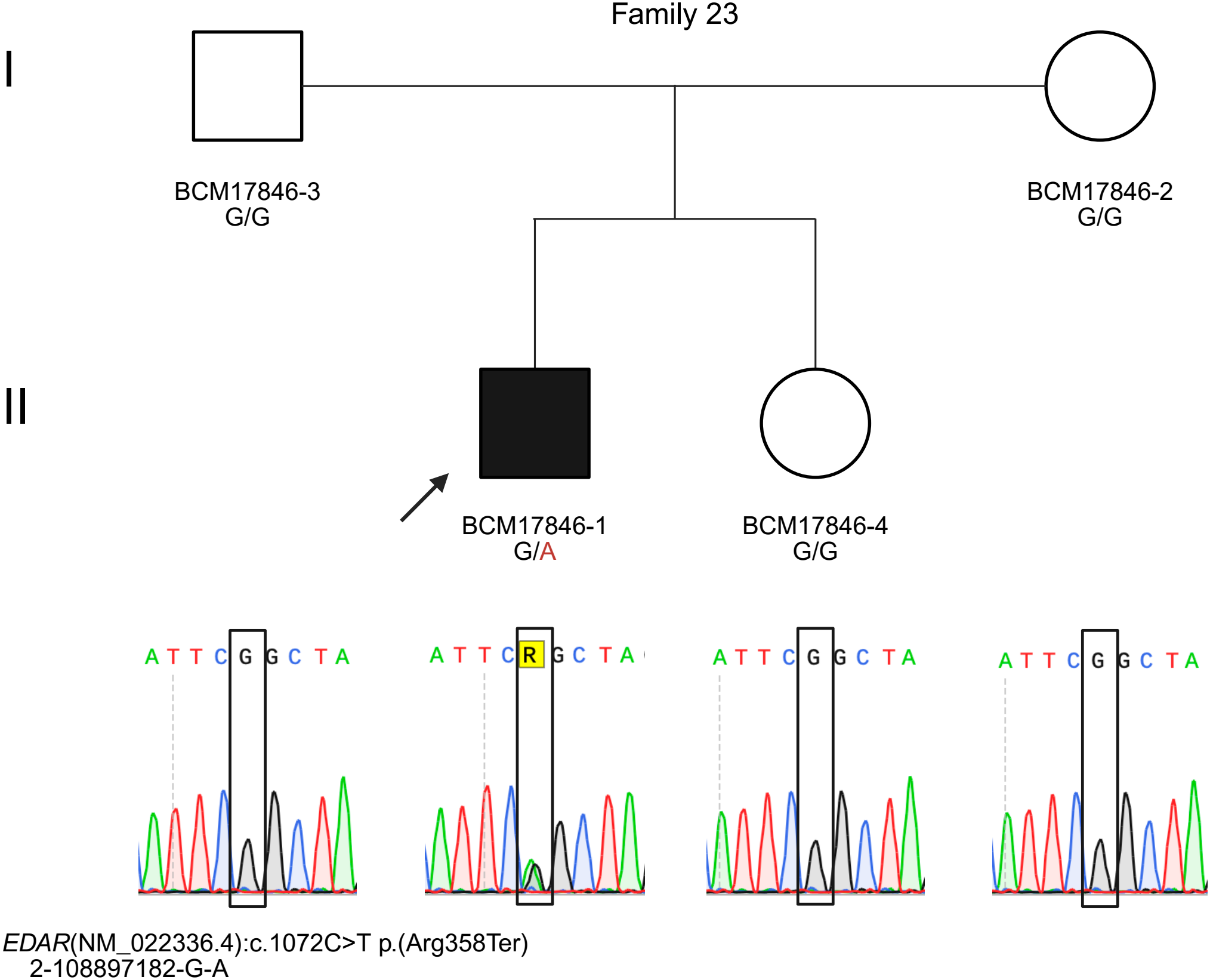

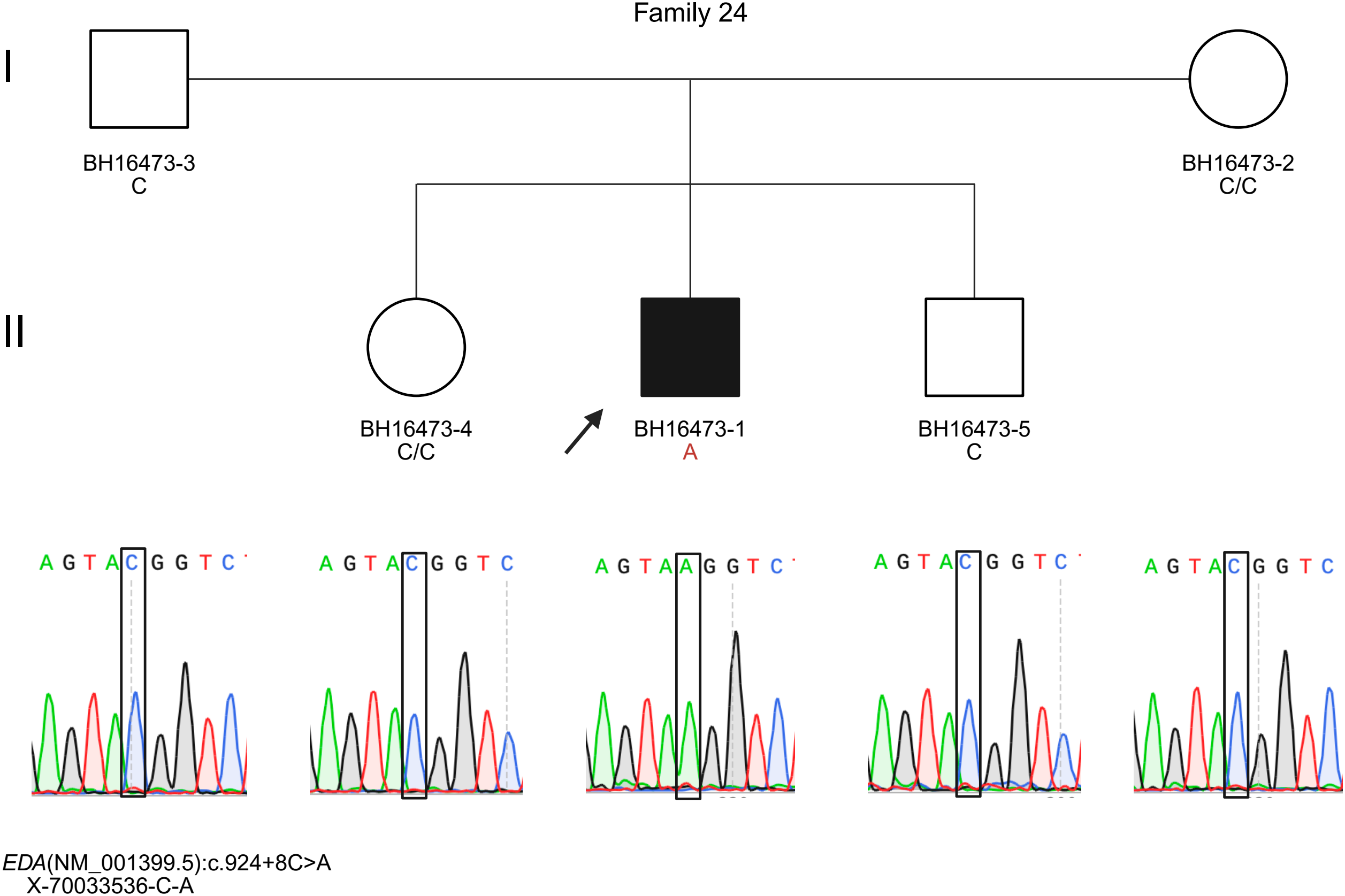

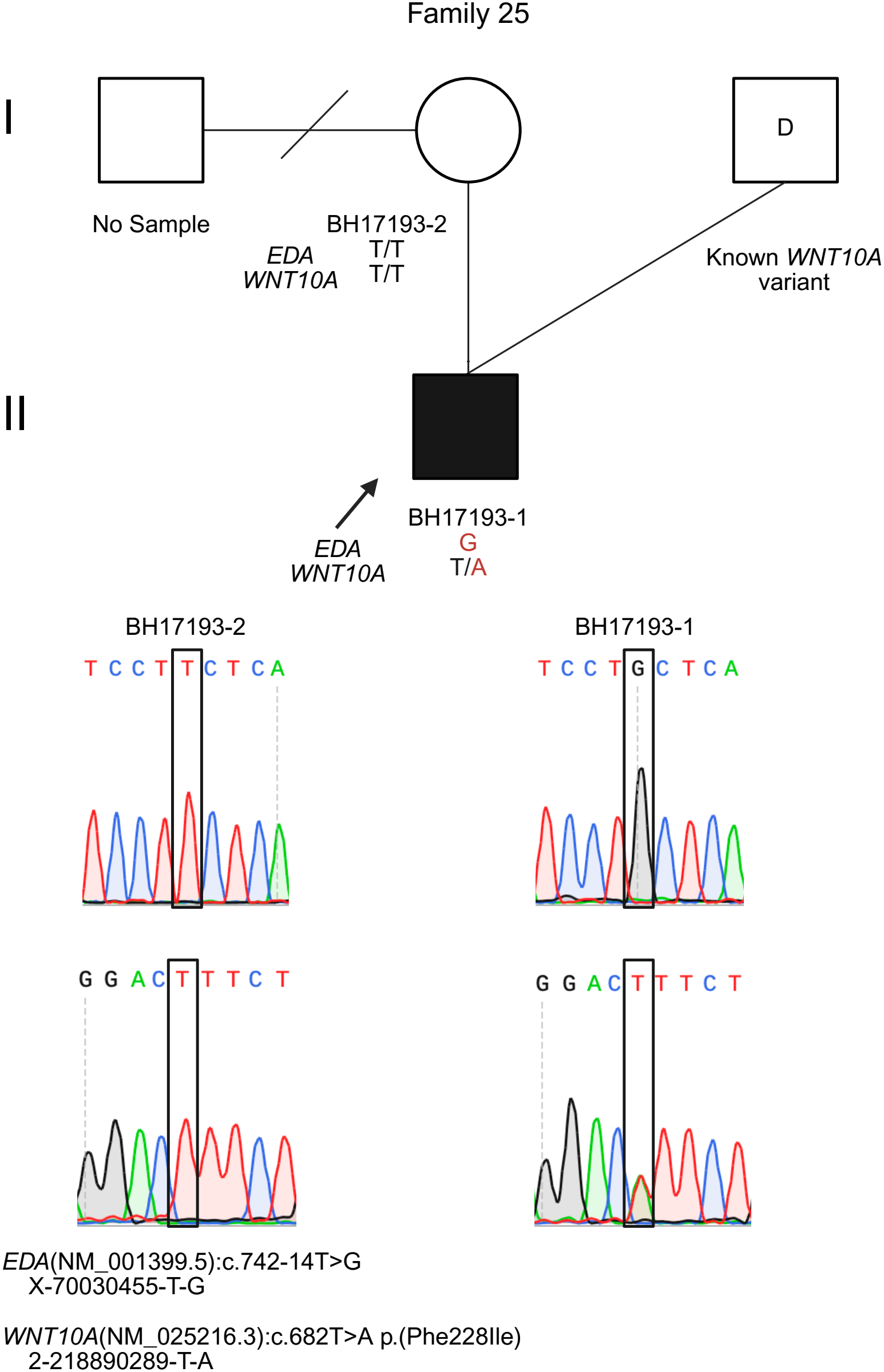

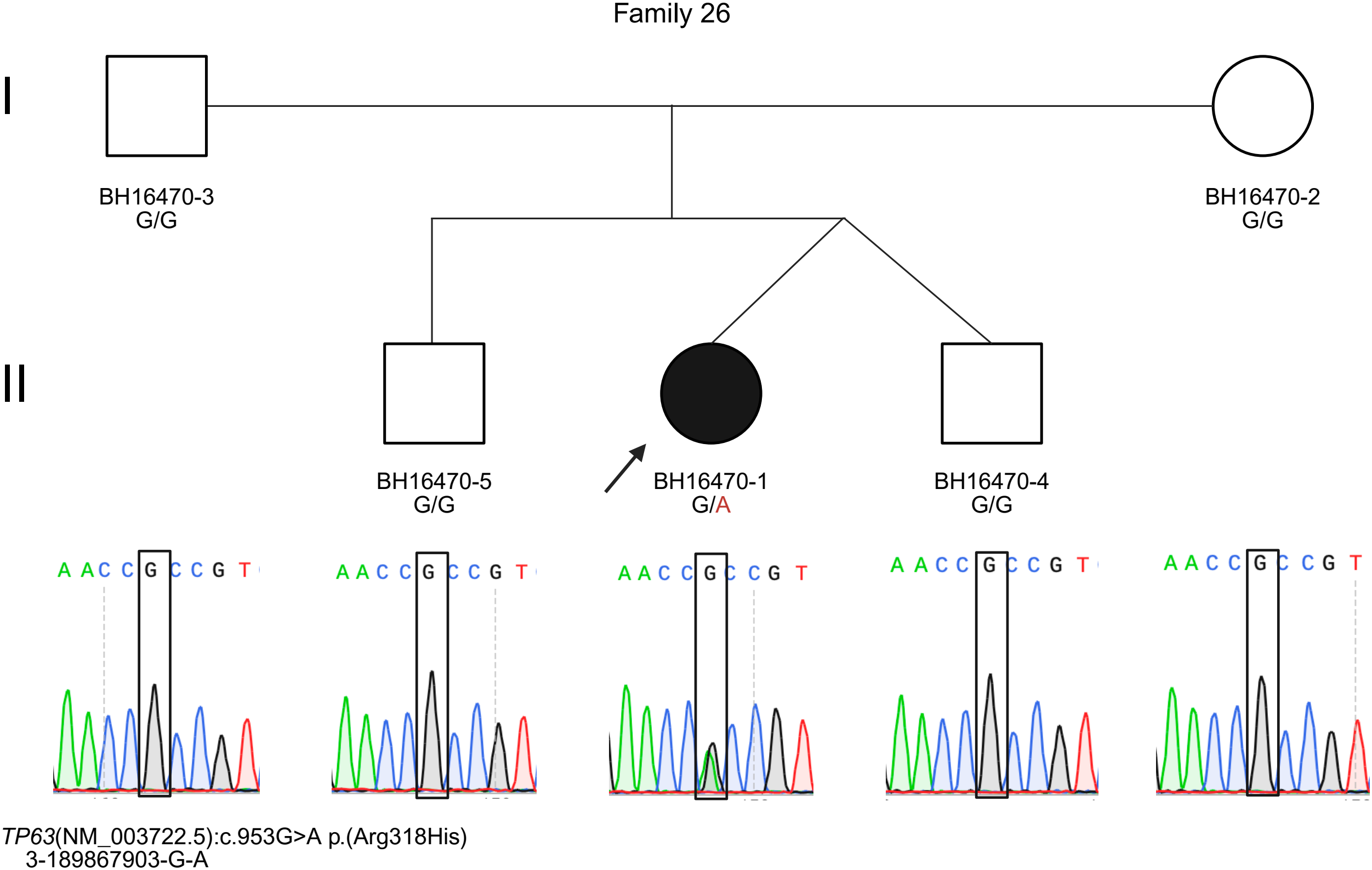

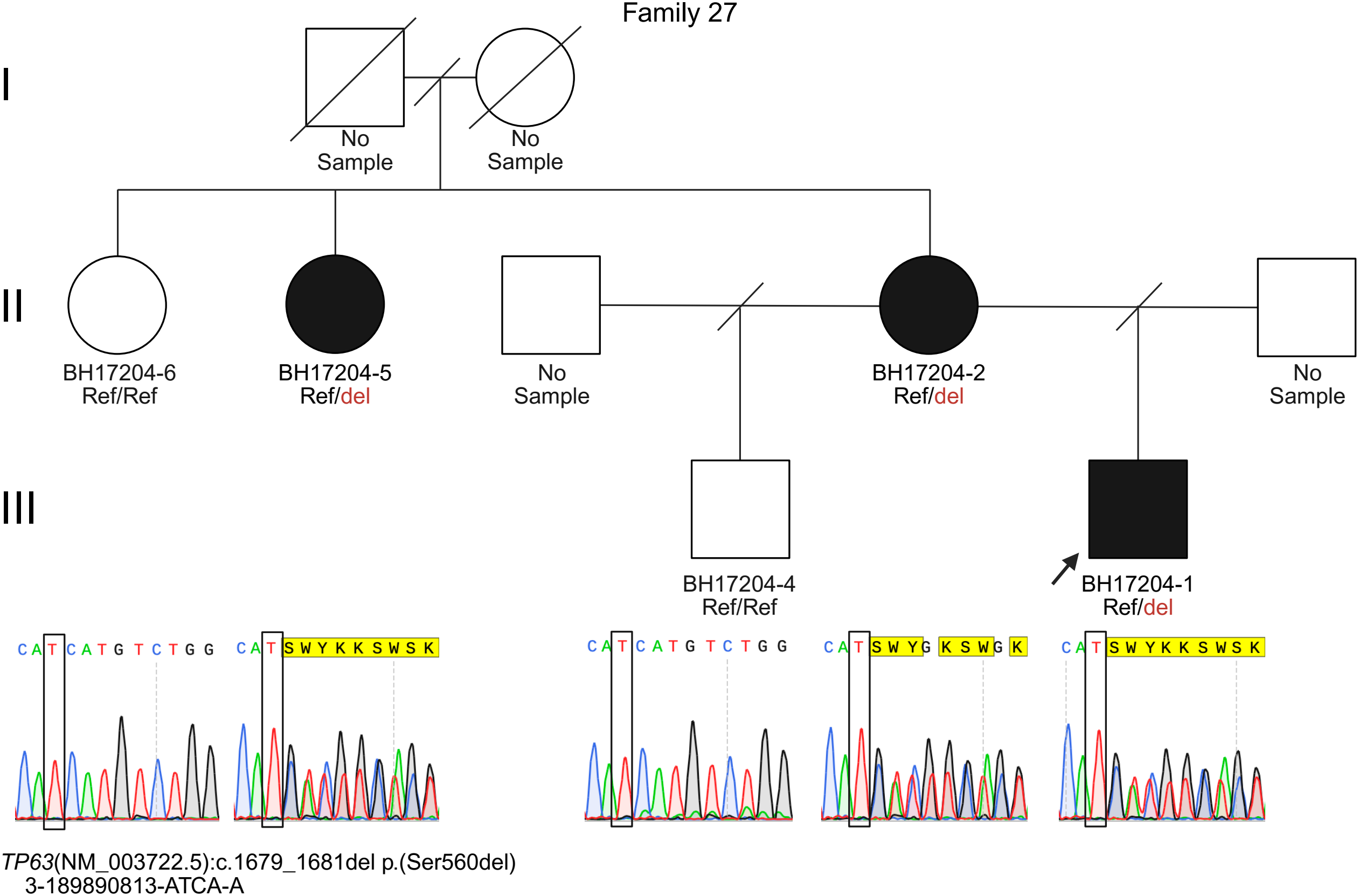

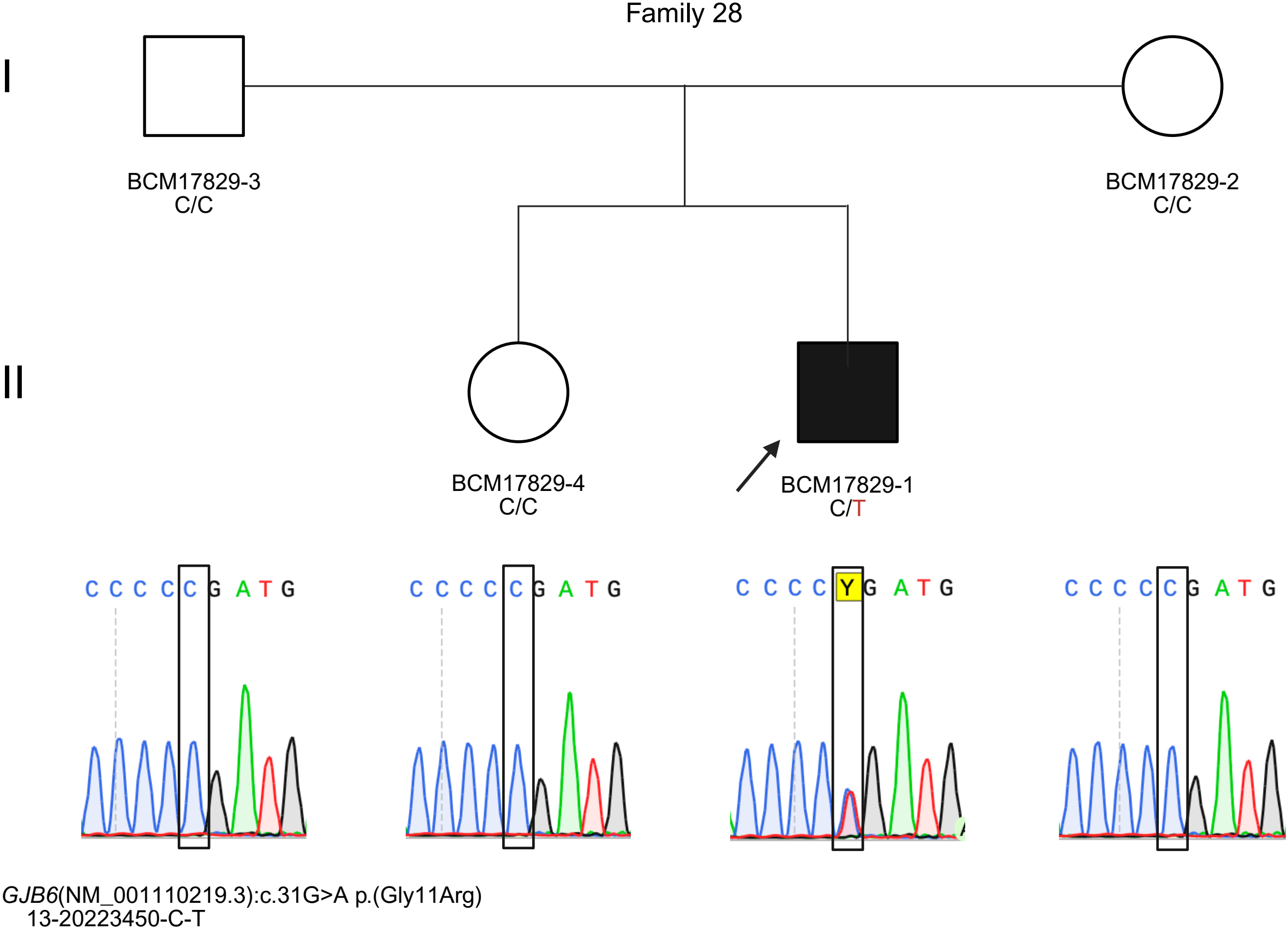

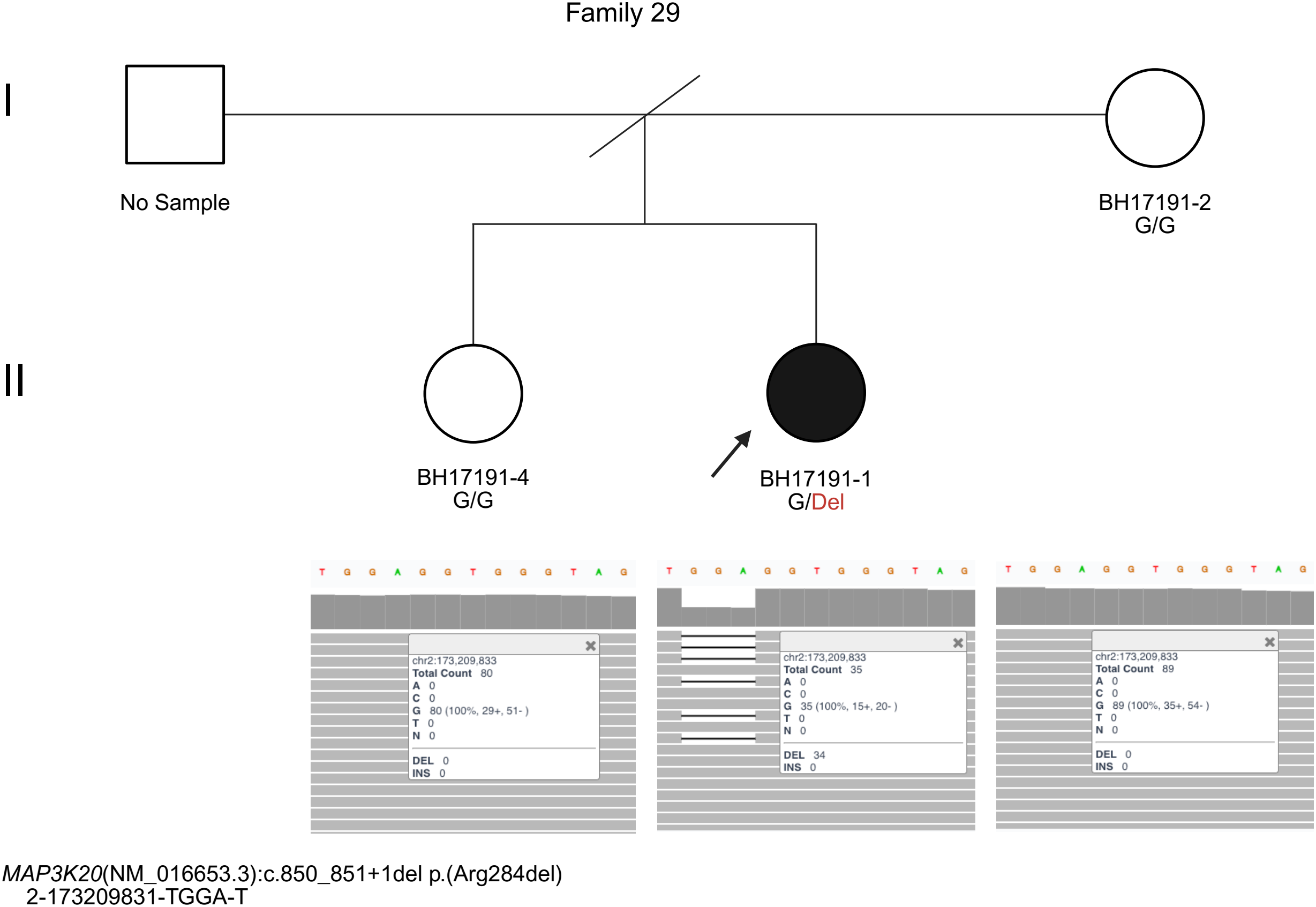

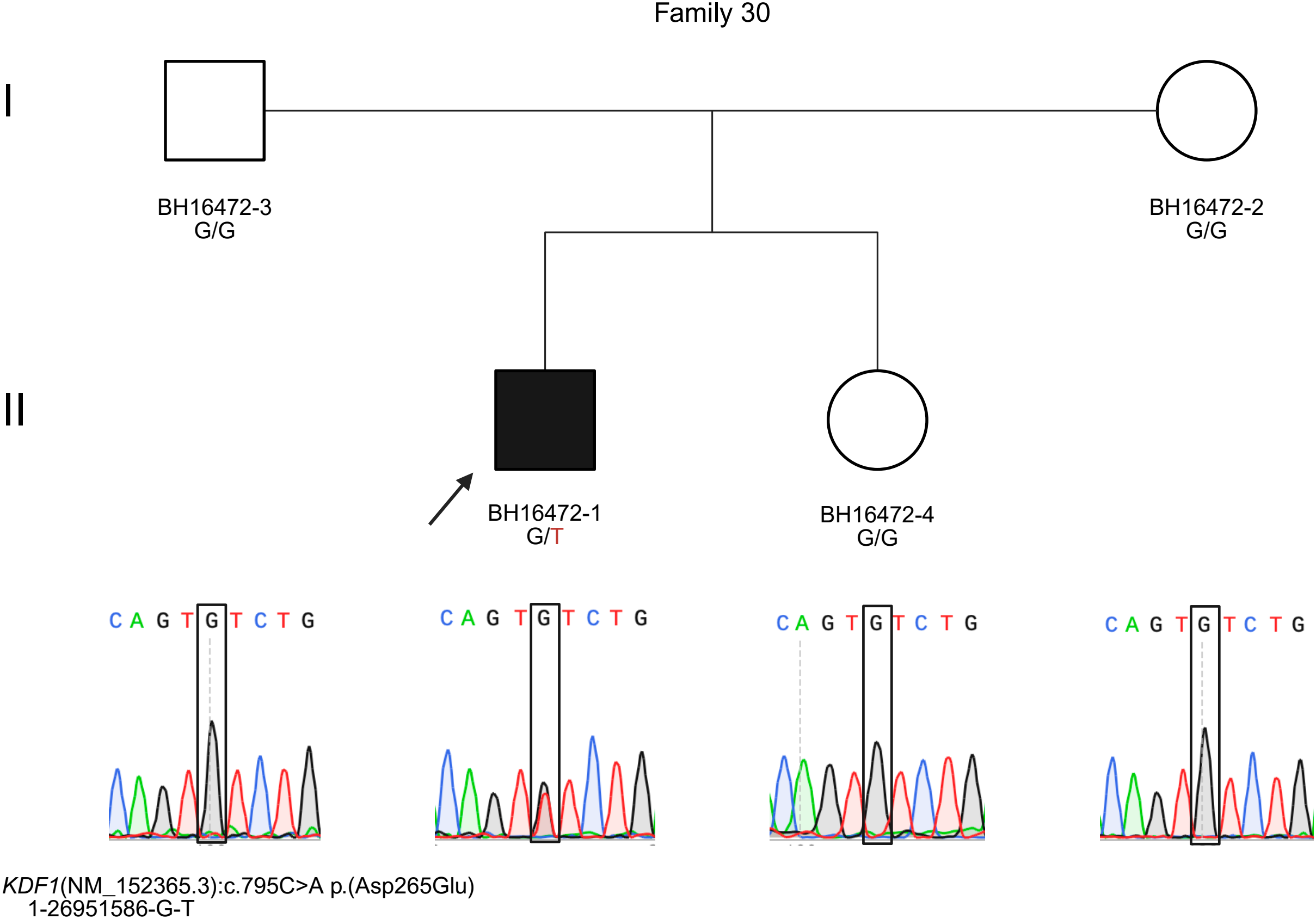

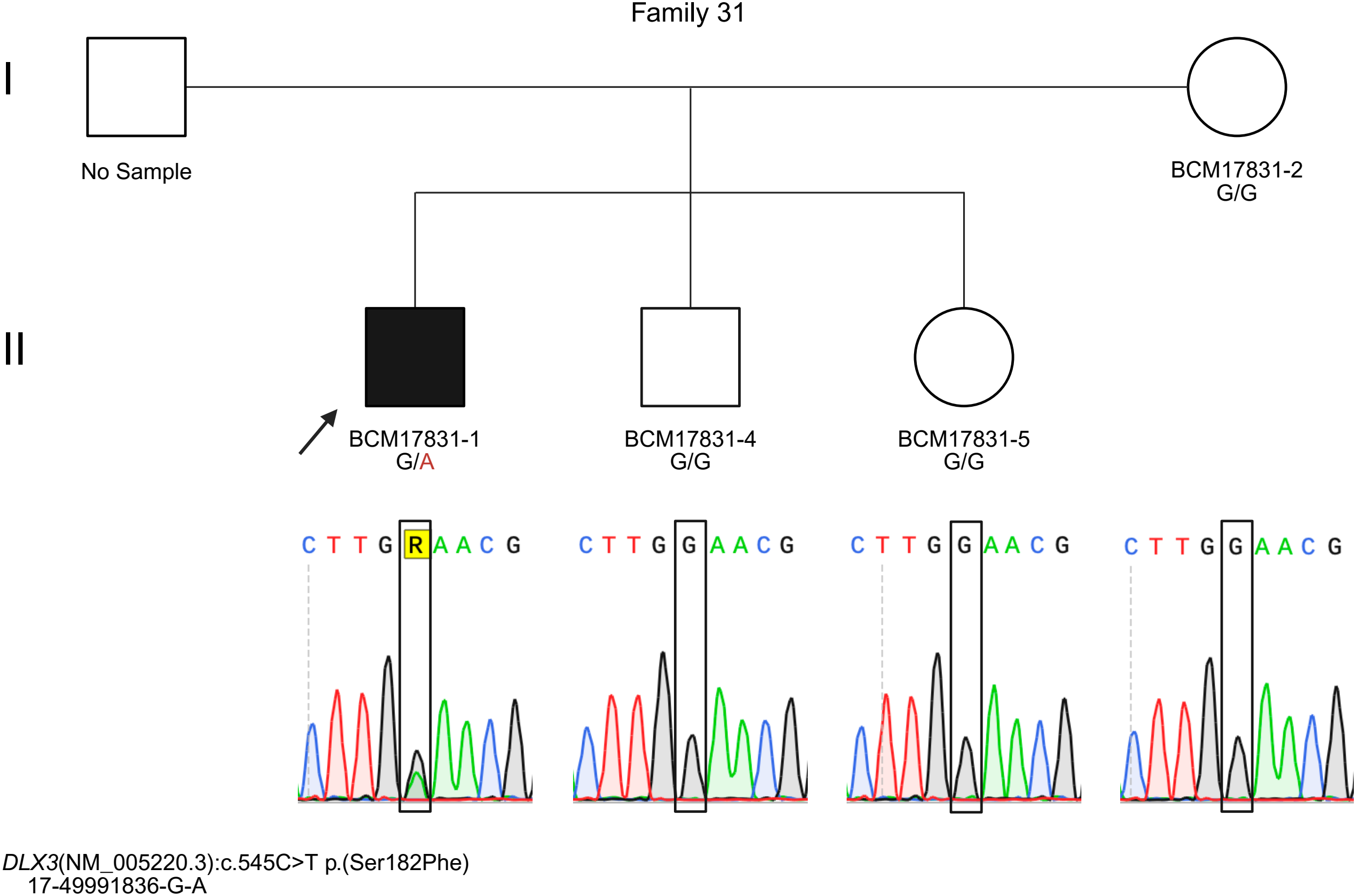

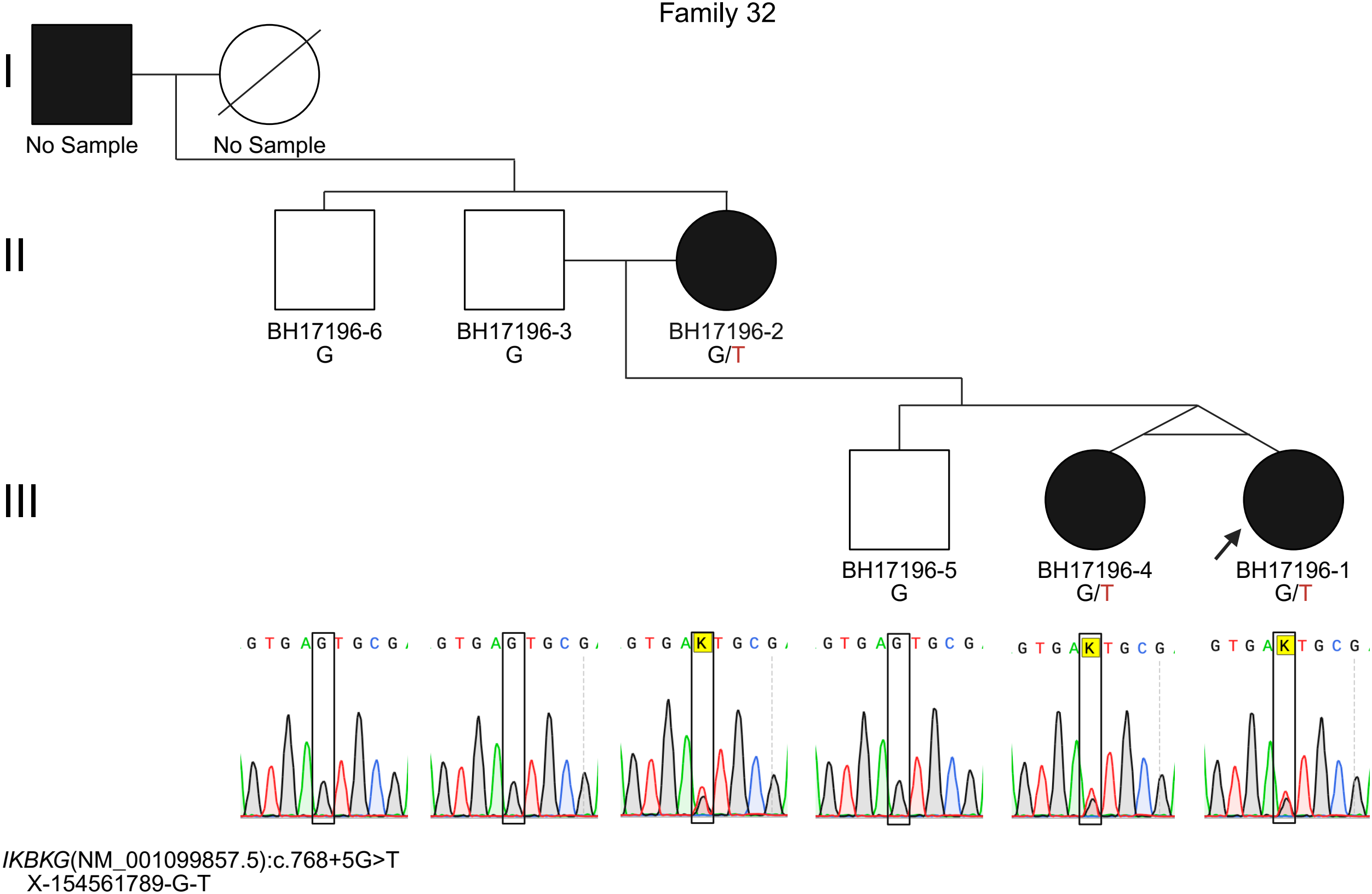

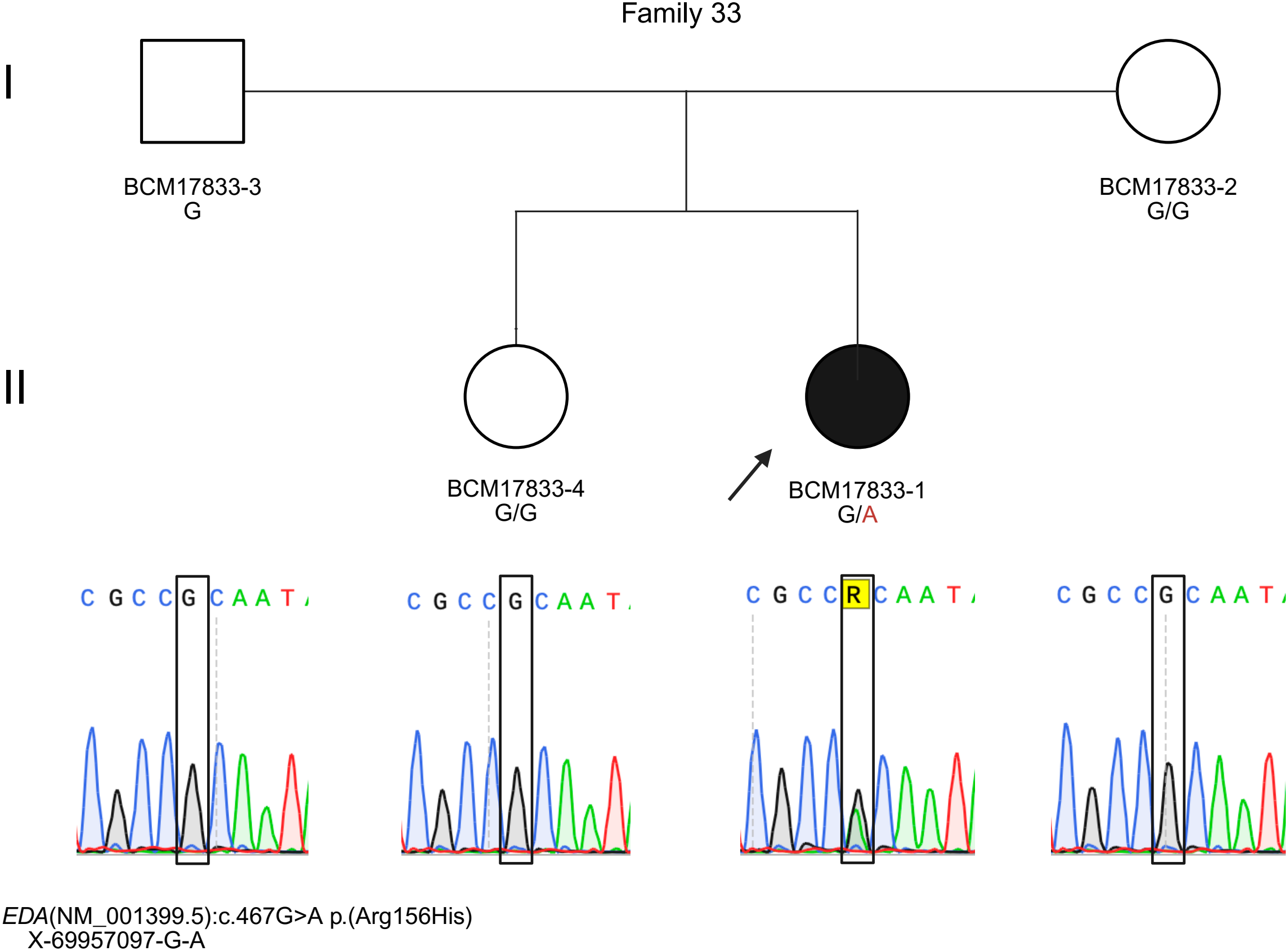

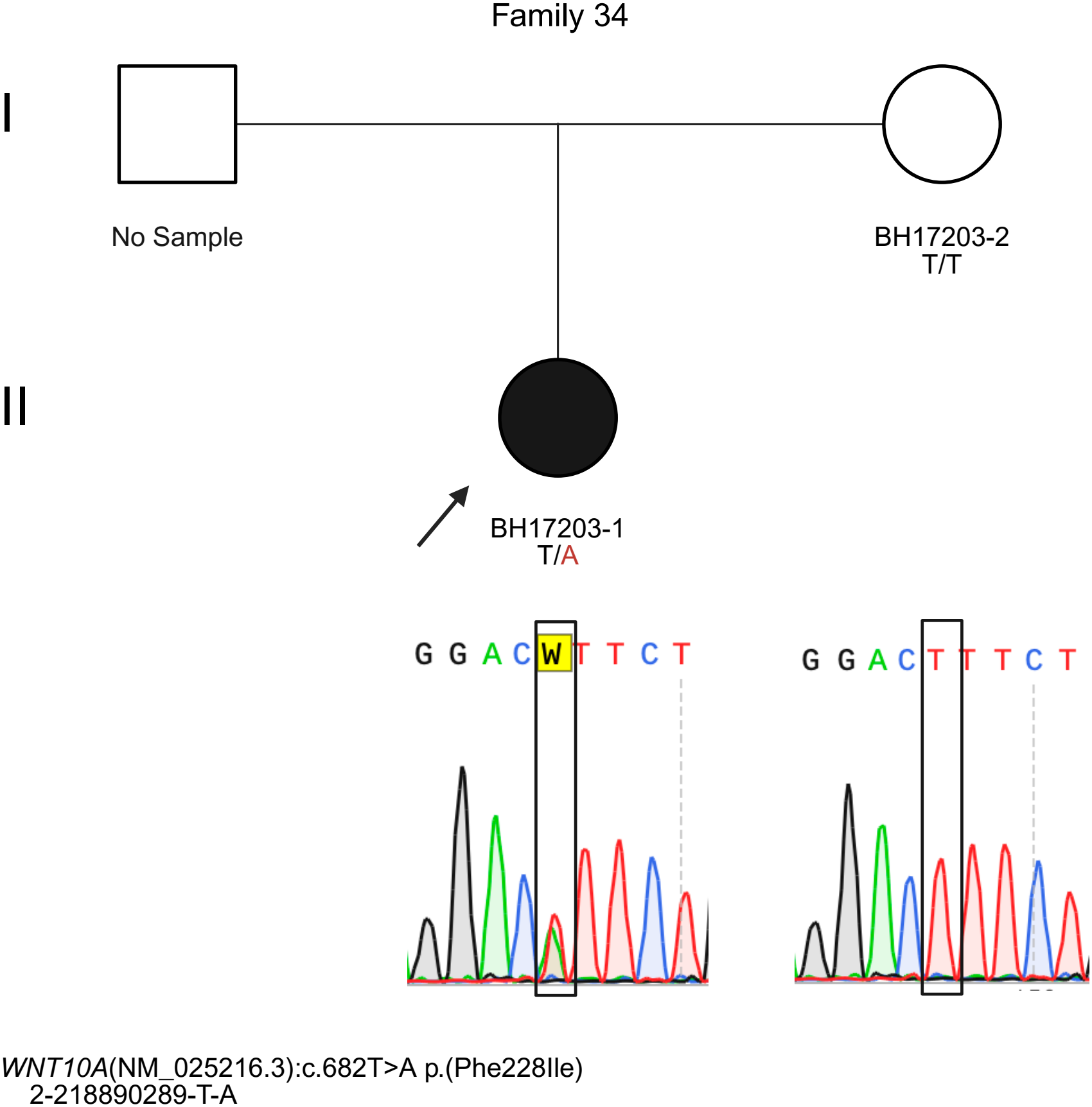

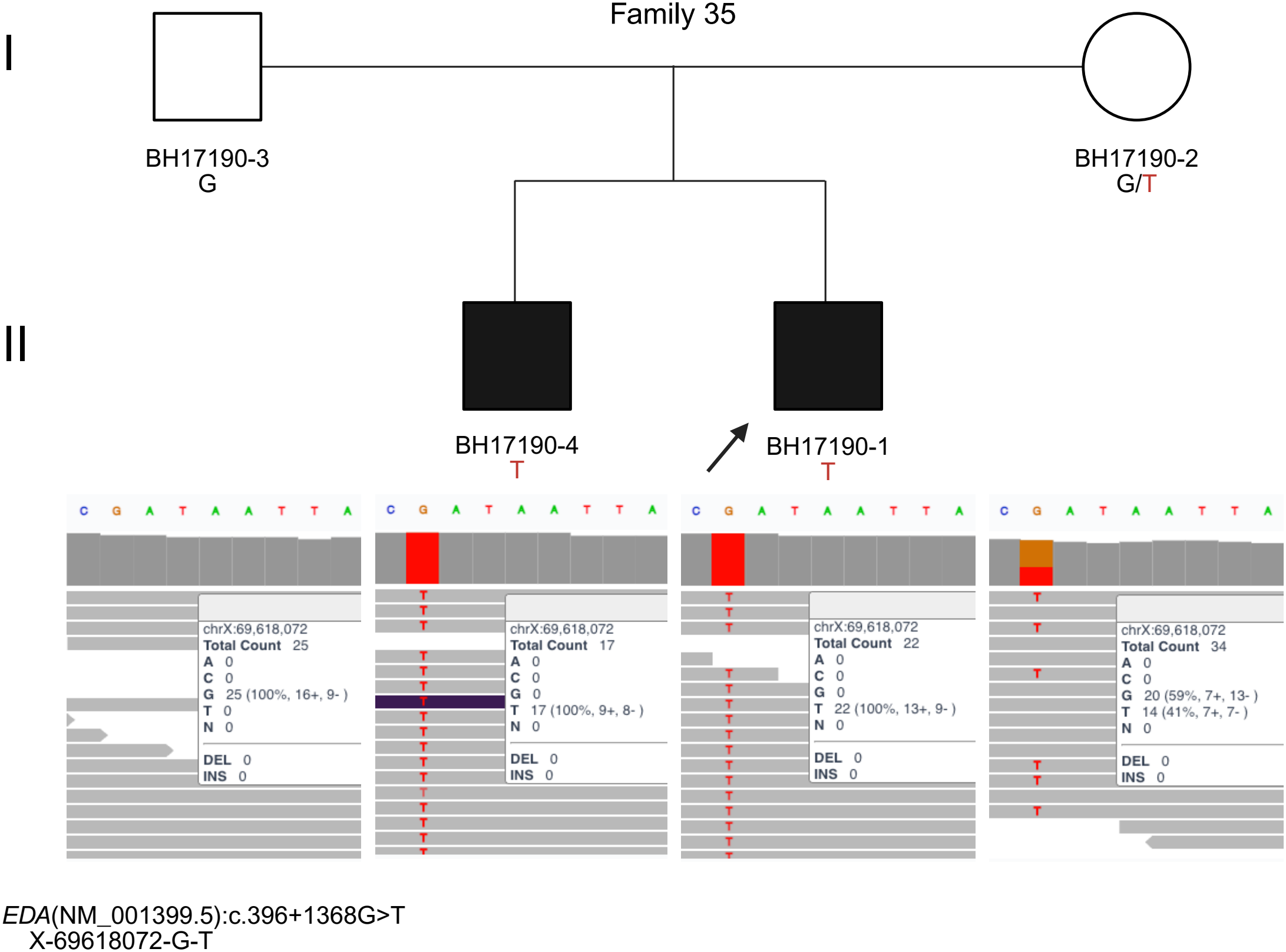

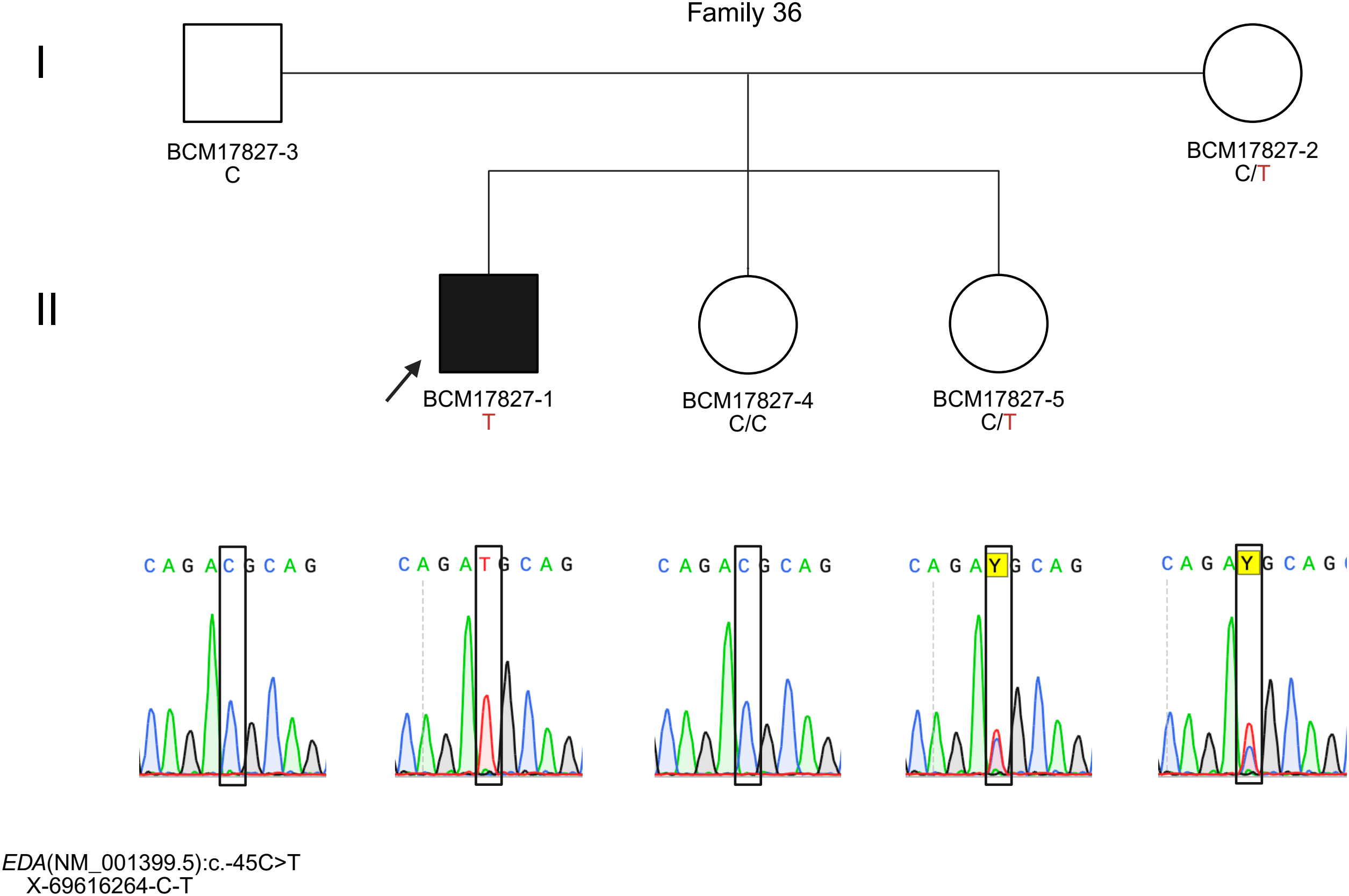

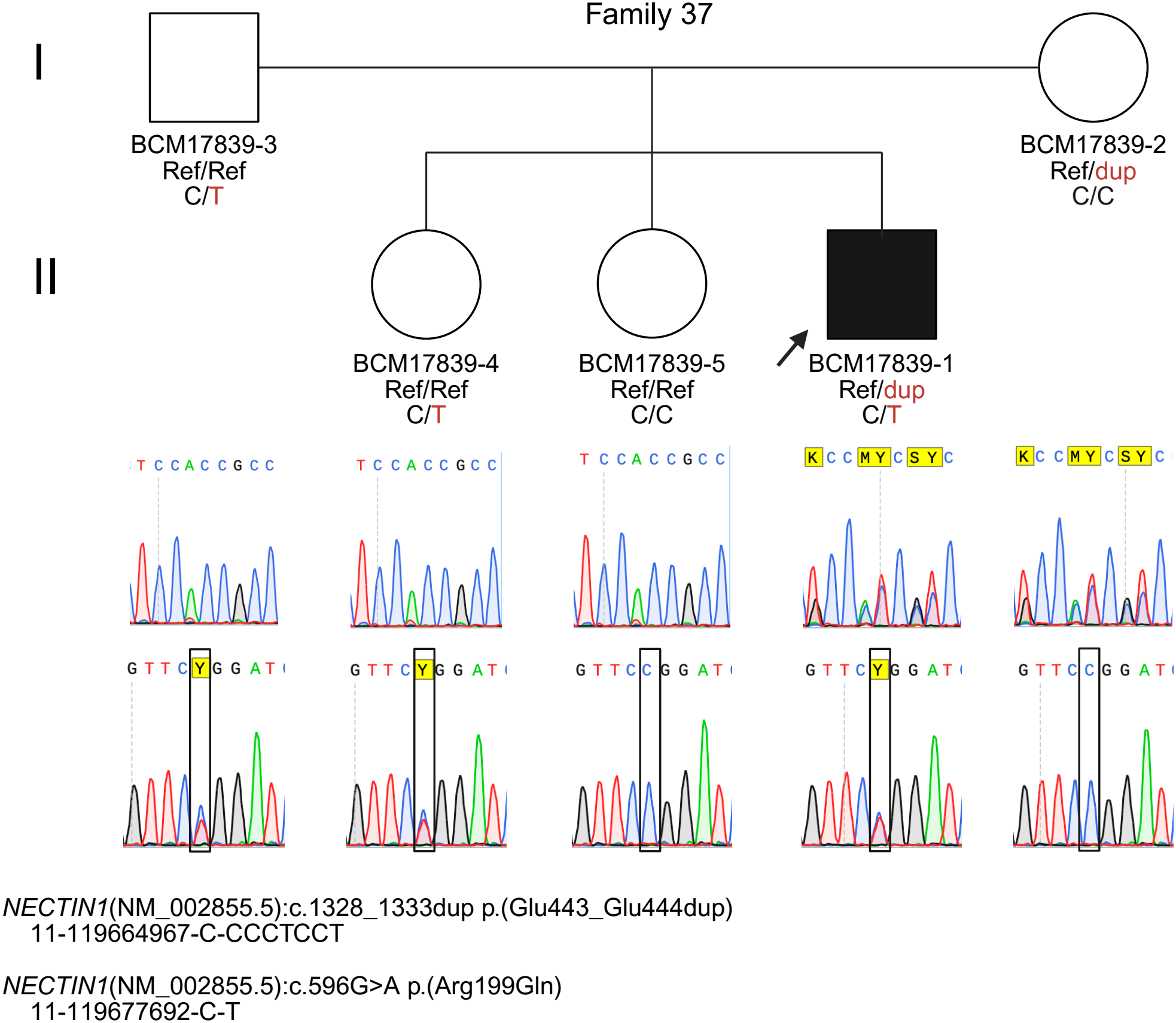

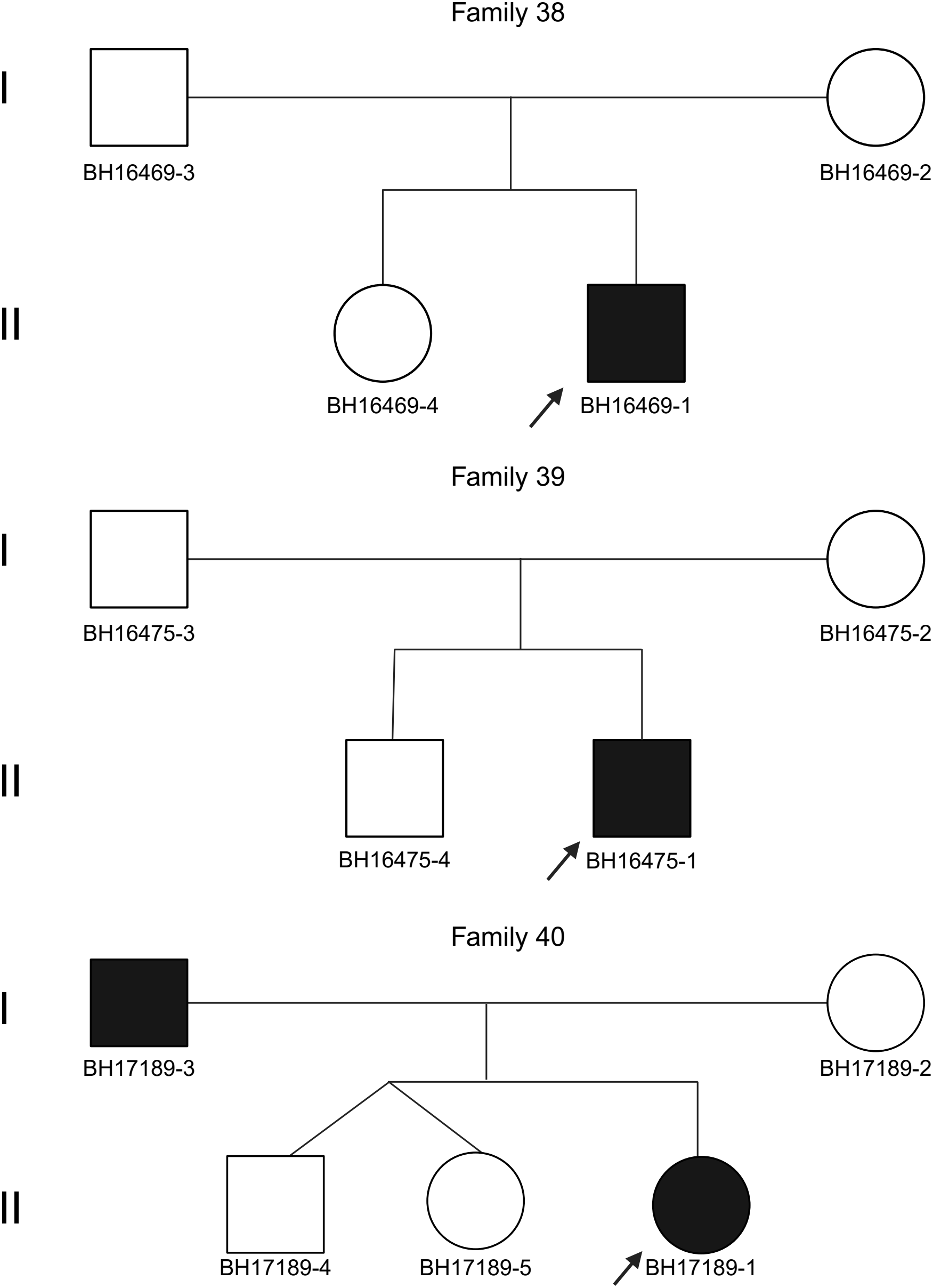

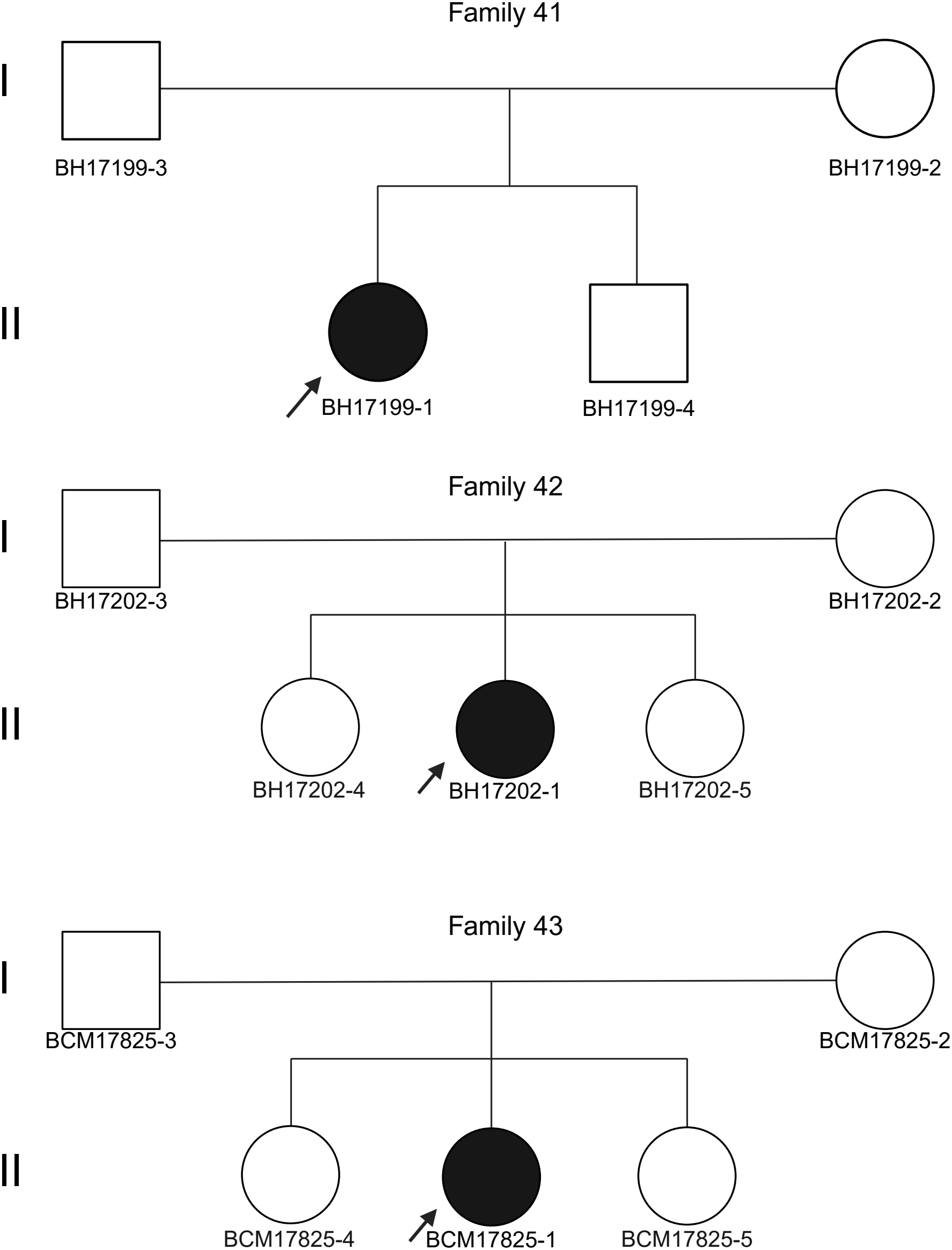

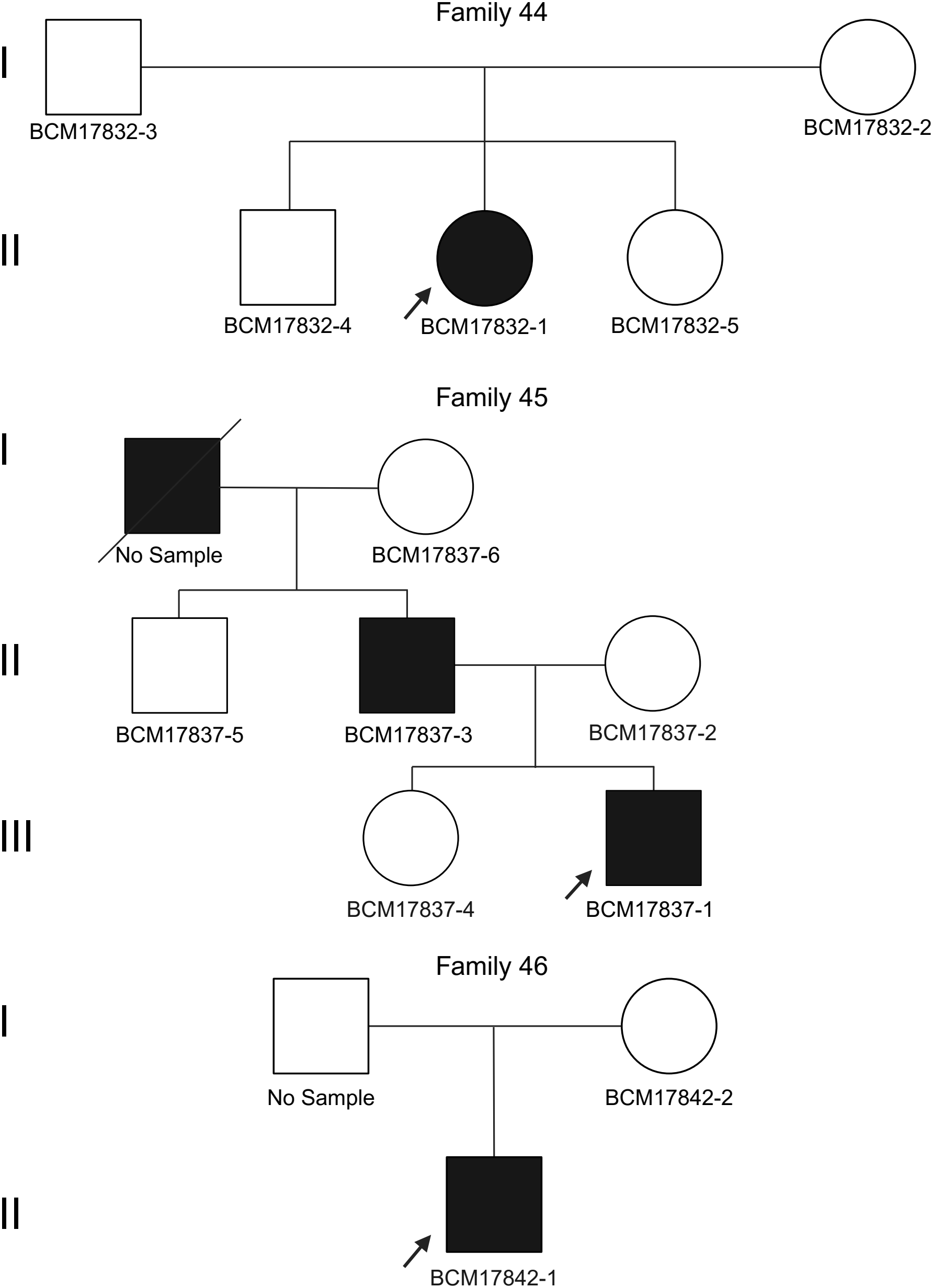

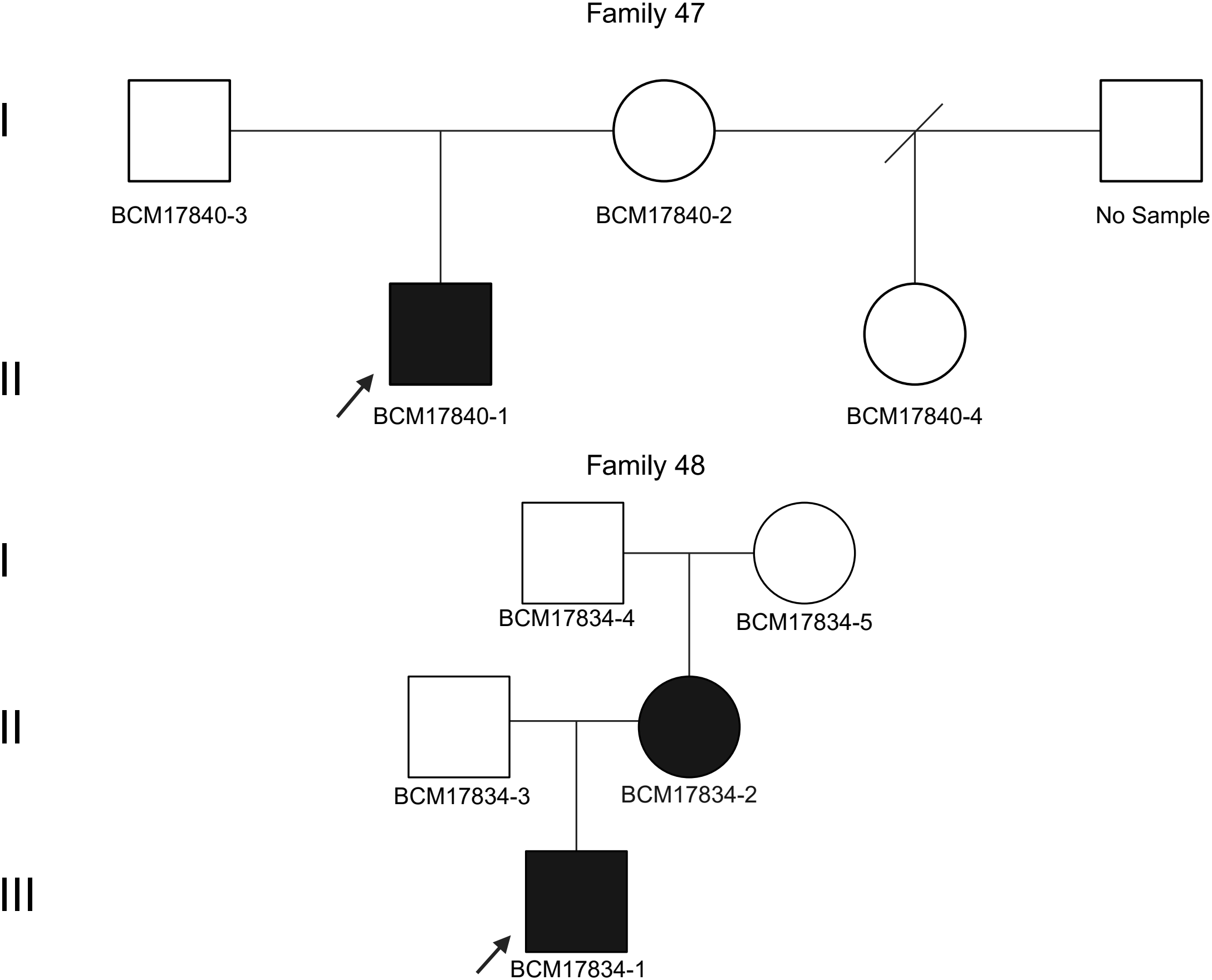

---

**Figure S1. Pedigrees and variant segregation for the 48 families in the ectodermal dysplasia (ED) cohort.**

Pedigrees for all 48 families are shown, numbered Family 1-48. Probands are indicated with an arrow, and individuals without an available DNA sample are labeled “No Sample.” For families with a prioritized candidate variant, genotypes at each variant position are shown for each sample identifier, with the variant allele in red. The associated gene, HGVS nomenclature, and GRCh38 coordinate are listed at the bottom of each panel. Sanger chromatograms below each pedigree show segregation of the prioritized variant(s), with the queried position boxed. Where Sanger confirmation was not performed, IGV screenshots of aligned BAM files are shown instead, displaying allele counts at the variant position. Family 17 additionally includes an IGV screenshot (B) of the 2,360-bp deletion spanning *TSPEAR* exons 7-8. Families 38-48 remain unsolved and are shown without variant annotation.

## Medical History

| **General** | **No** | **Yes** | **Lungs/breathing** | **No** | **Yes** |
|---|---|---|---|---|---|
| Fever | ☐ | ☐ | Breathing difficulty | ☐ | ☐ |
| Unexplained weight loss | ☐ | ☐ | Lung disease | ☐ | ☐ |
| Night sweats | ☐ | ☐ |  |  |  |
|  |  |  | **Digestive system** | **No** | **Yes** |
| **Ear, nose or throat** | **No** | **Yes** | Diarrhea | ☐ | ☐ |
| Ringing in the ears | ☐ | ☐ | Ulcer disease | ☐ | ☐ |
| Hearing loss | ☐ | ☐ |  |  |  |
| Pain | ☐ | ☐ | **Genitourinary** | **No** | **Yes** |
|  |  |  | Urinary bleeding | ☐ | ☐ |
| **Nervous system** | **No** | **Yes** | Altered menses | ☐ | ☐ |
| Weakness, numbness, tingling | ☐ | ☐ |  |  |  |
|  |  |  | **Blood** | **No** | **Yes** |
| **Heart or circulatory problems** | **No** | **Yes** | Blood tumors/disease | ☐ | ☐ |
| Chest pain | ☐ | ☐ | Swollen glands | ☐ | ☐ |
|  |  |  | Bleeding disorder | ☐ | ☐ |
| **Endocrine** | **No** | **Yes** |  |  |  |
| Hormonal disease | ☐ | ☐ | **Musculoskeletal** | **No** | **Yes** |
|  |  |  | Fractured bones | ☐ | ☐ |
| **Allergy/Immunology** | **No** | **Yes** | Pain with chewing | ☐ | ☐ |
| Environmental allergies | ☐ | ☐ | Scalp pain or tenderness | ☐ | ☐ |
| Iodine allergy | ☐ | ☐ |  |  |  |
| Contrast material (dye) allergy | ☐ | ☐ | **Psychiatric** | **No** | **Yes** |
| Cat scratch or cat bite | ☐ | ☐ | Mood swings | ☐ | ☐ |
|  |  |  | Admission to hospital | ☐ | ☐ |
| **Skin/breast** | **No** | **Yes** | Psychiatric illness | ☐ | ☐ |
| Masses/tumors | ☐ | ☐ |  |  |  |
| Rash | ☐ | ☐ |  |  |  |
| Discharge from breast | ☐ | ☐ |  |  |  |

**COMMENTS:**

## Physical Features Assessment

From this checklist, circle the features of this person:

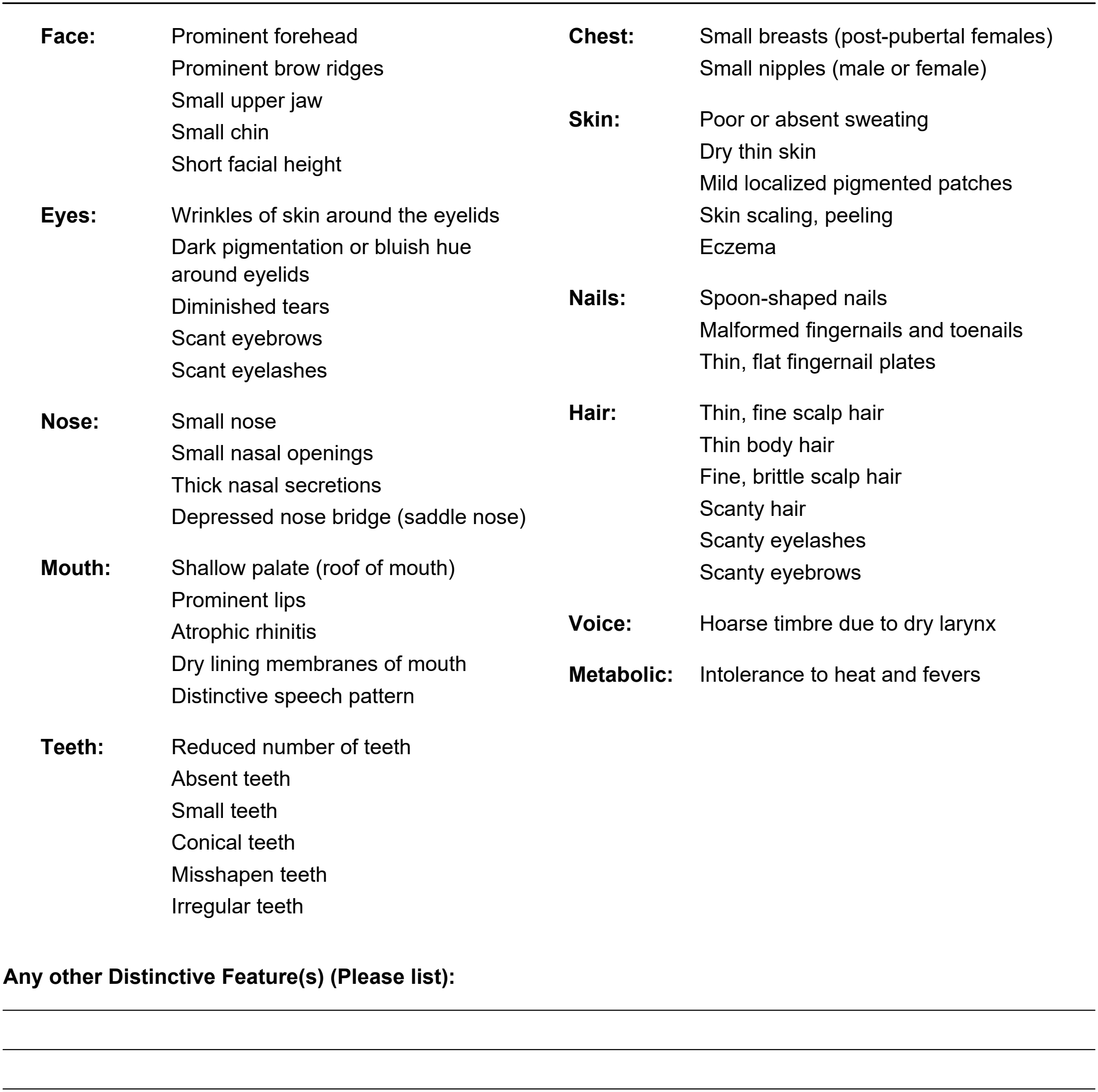

|  |  |  |  |
|---|---|---|---|
| **Face:** | Prominent forehead<br>Prominent brow ridges<br>Small upper jaw<br>Small chin<br>Short facial height | **Chest:** | Small breasts (post-pubertal females)<br>Small nipples (male or female) |
| **Eyes:** | Wrinkles of skin around the eyelids<br>Dark pigmentation or bluish hue around eyelids<br>Diminished tears<br>Scant eyebrows<br>Scant eyelashes | **Skin:** | Poor or absent sweating<br>Dry thin skin<br>Mild localized pigmented patches<br>Skin scaling, peeling<br>Eczema |
| **Nose:** | Small nose<br>Small nasal openings<br>Thick nasal secretions<br>Depressed nose bridge (saddle nose) | **Nails:** | Spoon-shaped nails<br>Malformed fingernails and toenails<br>Thin, flat fingernail plates |
| **Mouth:** | Shallow palate (roof of mouth)<br>Prominent lips<br>Atrophic rhinitis<br>Dry lining membranes of mouth<br>Distinctive speech pattern | **Hair:** | Thin, fine scalp hair<br>Thin body hair<br>Fine, brittle scalp hair<br>Scanty hair<br>Scanty eyelashes<br>Scanty eyebrows |
| **Teeth:** | Reduced number of teeth<br>Absent teeth<br>Small teeth<br>Conical teeth<br>Misshapen teeth<br>Irregular teeth | **Voice:** | Hoarse timbre due to dry larynx |
|  |  | **Metabolic:** | Intolerance to heat and fevers |
| **Any other Distinctive Feature(s) (Please list):** |  |  |  |

## Terminology Key

The survey instrument shown on the preceding pages was administered in its original form throughout the study. Where survey wording has since been superseded under the Elements of Morphology standard terminology series, the corresponding term used to report findings in Table S1 is listed below.

| **Survey wording** | **Term used in Table S1 (HPO ID)** |
|---|---|
| **Face** |  |
| Prominent brow ridges | Prominent supraorbital ridges (HP:0000336) |
| Small upper jaw | Hypoplasia of the maxilla (HP:0000327) |
| Small chin | Short chin (HP:0000331) |
| **Nose** |  |
| Small nose | Short nose (HP:0003196) |
| Small nasal openings | Narrow naris (HP:0009933) |
| Depressed nose bridge (saddle nose) | Concave nasal ridge (HP:0011120) |
| **Mouth** |  |
| Prominent lips | Thick vermillion border (HP:0012471) |
| **Teeth** |  |
| Misshapen teeth | Abnormal dental morphology (HP:0006482) |
| Irregular teeth | Dental crowding (HP:0000678) |
| **Nails** |  |
| Spoon-shaped nails | Concave nail (HP:0001598) |
| Thin, flat fingernail plates | Thin nail (HP:0012742) |
| **Hair** |  |
| Scanty hair | Sparse scalp hair (HP:0002209) |
| Scanty eyelashes | Sparse eyelashes (HP:0000653) |
| Scanty eyebrows | Sparse eyebrows (HP:0045075) |

**Figure S2. Phenotype survey instrument.** Copy of the standardized medical history and physical features checklist used to collect phenotype data from participating families, from which HPO terms were manually extracted. A terminology key (page 3) maps survey items whose wording has since been superseded under the Elements of Morphology standard terminology series to the corresponding term used to report findings in Table S1.

**Table S1.** Clinical and molecular summary of the ectodermal dysplasia cohort. Molecular and phenotypic findings for the 48 families in this cohort, ordered by gene and family. Family ID lists the family group identifier used throughout the manuscript. Relationship to Proband indicates the individual’s relationship to the affected proband in the family. Self-Reported Race and Ethnicity and Age at Phenotyping reflect participant-reported data at the time of phenotypic evaluation. Sequencing Modality lists the sequencing approach(es) used for each individual (ES: exome sequencing, GS: genome sequencing, lrGS: long-read genome sequencing). Solve Status reflects diagnostic classification per GREGoR Consortium criteria (Solved, Probably Solved, Partially Solved, Unsolved with a Candidate, Unsolved). Gene(s) and Transcript list the implicated gene(s) and RefSeq transcript(s) used for variant nomenclature. Variant(s) are reported using HGVS nomenclature; for individuals with more than one variant (compound heterozygous or multiple genes), variants are separated by a semicolon. gnomAD v4.1 overall AF reports the overall allele frequency for each variant in the Genome Aggregation Database (v4.1); “Absent” indicates the variant was not observed in gnomAD. For individuals with multiple variants, each entry is tagged with the corresponding protein (or, where unavailable, coding) change. Variant Effect Predictions lists in silico predictor scores used to support variant classification: CADDv1.7 (Combined Annotation Dependent Depletion, Phred-scaled), REVEL, and AlphaMissense for missense variants; SpliceAI (delta score) for variants predicted to affect splicing; and PhyloP, GeneHancer, NCER, LINSIGHT, and/or PromoterAI for variants in noncoding regulatory regions. For loss-of-function variants, this column instead notes the predicted consequence (e.g., “Predicted to trigger NMD” for variants expected to undergo nonsense-mediated decay, or “Predicted to produce C-terminal truncated protein” for variants escaping NMD). As with the allele frequency column, entries for individuals with multiple variants are tagged by protein/coding change. ACMG Classification reports the variant classification and points assigned under the Bayesian points-based framework^1^, with individual evidence codes and point values noted in parentheses. Evidence codes supported by previously published cases are followed by the PMID(s) of the source. Zygosity indicates the zygosity state for each variant. Phenotypes (HPO#) lists clinical features observed in each individual, coded to Human Phenotype Ontology (HPO) terms. Prior Genetic Testing (Reported) summarized clinically reported genetic testing performed prior to enrollment, where available; “-” indicates no prior testing was reported. Table S1 is provided as a separate Excel file.

**Table S2.** Primers and PCR conditions for Sanger validation of candidate variants. For each family, primer name, sequence (5’-3’), annealing temperature, GC content, expected amplicon size, and the corresponding variant (GRCh38) are listed. The *MAP3K20* variant (Family 29), was independently validated as part of a separate publication^2^ and is therefore not included here. For *IKBKG* (Family 32), variant validation used a nested PCR design. The outer primer pair, positioned outside the region of homology with the paralogous pseudogene *IKBKGP1*, was confirmed with BLAT^3^ (UCSC genome browser) to be uniquely compatible at the *IKBKG* locus, excluding pseudogene co-amplification. A nested, variant-specific primer pair was then used for Sanger sequencing of the variant itself. A nested PCR design was similarly used for the *FLG* variant, because its repetitive exon structure required primers specific to the repeat unit containing the variant. Table S2 is provided as a separate Excel file.

**Table S3.** Content and technical specifications of commercial ectodermal dysplasia panels. Gene content and specifications as listed on each laboratory’s website, accessed September 25, 2026. Checked boxes indicate that gene is included, boxes that are not checked indicate the gene is absent from the panel. Intronic analysis window refers to the flanking intronic sequence routinely analyzed around coding exons.

| **Laboratory/Panel** | **Platform** | **# of Genes** | ***EDA*** | ***EDAR*** | ***WNT10A*** |  |  |
|---|---|---|---|---|---|---|---|
| **Invitae/Labcorp ED & Related Disorders (05021)** | Capture panel | 73 | ☑ | ☑ | ☑ |  |  |
| **Fulgent ED & Related Conditions** | Capture panel | 98 | ☑ | ☑ | ☑ |  |  |
| **Fulgent Ectodermal Dysplasia** | Capture panel | 3 | ☑ | ☑ |  |  |  |
| **PreventionGenetics ED Panel (10223)** | Exome-based | 6 | ☑ | ☑ | ☑ |  |  |
| **PreventionGenetics ED Panel (10223)** | Genome-based | 6 | ☑ | ☑ | ☑ |  |  |
| **Invitae/Labcorp ED & Related Disorders (05021)** | ☑ | ☑ | ☑ | ☑ |  |  |  |
| **Fulgent ED & Related Conditions** | ☑ | ☑ | ☑ | ☑ |  | ☑ | ☑ |
| **Fulgent Ectodermal Dysplasia** |  |  |  |  |  |  |  |
| **PreventionGenetics ED Panel (10223)** |  |  |  |  |  |  |  |
| **PreventionGenetics ED Panel (10223)** |  |  |  |  |  |  |  |
| **Invitae/Labcorp ED & Related Disorders (05021)** | 10-20 bp | Single-exon resolution at virtually all targeted exons |  |  |  |  |  |
| **Fulgent ED & Related Conditions** | ≤20 bp | Optional add-on: ≥2 contiguous exons (whole blood); single-exon not routinely detected |  |  |  |  |  |
| **Fulgent Ectodermal Dysplasia** | ≤20 bp | Optional add-on: ≥2 contiguous exons (whole blood); single-exon not routinely detected |  |  |  |  |  |
| **PreventionGenetics ED Panel (10223)** | ±10 bp | >99% validity for CNVs ≥3 exons |  |  |  |  |  |
| **PreventionGenetics ED Panel (10223)** | ±10 bp (deeper only if requested) | >99% validity for SVs including CNVs and inversions 1kb-10Mb |  |  |  |  |  |

